# Dried Blood Spot Lipidomics as a Reliable Alternative to Plasma Analyses in Human Nutritional and Metabolic Research

**DOI:** 10.64898/2026.12.22.26371238

**Authors:** Magdalena Sworowska, Mathias J. Gerl, Beeke Peters, Julia Schwarz, Bettina Schuppelius, Olga Vvedenskaya, Andreas F H Pfeiffer, Andreas Michalsen, Achim Kramer, Christian Klose, Olga Pivovarova-Ramich

## Abstract

**Background:** Dried blood spots (DBS) offer an alternative to conventional methods of plasma or serum analysis for profiling metabolic state in metabolic and nutritional research. We established a method of shotgun lipidomic analysis in DBS and conducted present study to compare data from parallel collected DBS and blood plasma samples (i) in absolute concentrations and (ii) in response to dietary intervention.

**Methods:** DBS and plasma were sampled from 31 women with overweight or obesity without diabetes. They underwent a TRE intervention by following a two-week early TRE (eTRE, eating from 8 am to 4 pm) and a two-week late TRE (lTRE, eating from 1 pm to 9 pm) in a crossover design. Before and after both interventions, fasting DBS and plasma samples were analyzed using high throughput shotgun lipidomics.

**Results:** Most lipid classes showed similar distributions in both sample types with higher proportion of PE, PI, PS and SM and lower TAG, CE, and DAG in DBS. Correlation analysis found moderate to strong correlations (r>0.5) across the lipidome. Structural composition of lipids showed a strong agreement between DBS and plasma for neutral lipid classes and larger discrepancies for phospholipid classes. In TRE intervention, DBS and plasma provided similar results, showing a larger lipid metabolic response to eTRE compared to lTRE, although plasma analysis revealed more alterations in lipid profile and key enzyme indices. Intervention-induced fold changes of lipid species in DBS correlated with those in plasma (Spearman ρ = 0.73 for eTRE), the index changes reported in plasma were reproduced in direction in DBS, and both matrices showed the same eTRE-induced shift along the polyunsaturated fatty acid pathway.

**Conclusions:** DBS lipid profiles showed high similarity to plasma in absolute values and TRE-induced alterations. Discrepancies between sample types might reflect lipid representation in cellular and cell-free fractions. DBS as a minimally invasive and cost-effective sampling tool is a reliable alternative to plasma lipidomics, upon consideration of some method-specific differences.

## Introduction

In recent decades, pandemic of obesity and associated diseases such as diabetes and cardiovascular disorders have increased an interest of researchers and clinicians in early detecting metabolic dysregulation and understanding metabolic responses to different interventions, including dietary changes. Analysis of circulating levels of metabolites and lipids in response to a dietary challenge in whole blood, plasma or serum, is widely used in metabolic and nutritional research. Historically, the venous blood sampling with further fraction separation (to plasma, serum) is the gold standard. Plasma and serum as matrices are well-studied. However, there are downsides of venous blood, serum, and plasma analyses such as venipuncture, need of trained personal, multistep sample preparation, complicated delivery to the analytics laboratories, high costs, as well as challenges in pediatric and neonatal populations (1–3).

Dried blood spots (DBS) usage for metabolic state profiling allows to address these issues, as it is minimally invasive, requires simple sample preparation, does not require special personnel training, and it is cost-effective (4). Specifically, compared with venous blood acquisition, DBS sampling is minimally invasive and patient-friendly, because only a small amount of blood (< 100 µL) is required (5). DBS is well appropriate for self-collection or field studies, because it can be conducted in absence of a medically trained staff or a centrifuge needed to separate serum or plasma from blood cells. DBS samples can be often easily transported via standard mail and show good stability, even after long-term storage (6). DBS collection for most people is not experienced as painful (7, 8) and therefore well suitable for children. DBS is especially beneficial for vulnerable groups, such as infants or the elderly. For example, DBS have been used in newborn screening since 1961 to detect phenylketonuria at an early stage in newborn blood (9). Further, the COVID-19 pandemic showed that in some cases individuals would prefer home testing and self-sampling, to avoid visiting hospitals (10).

Over the past six decades, advances in analytical technologies have enabled DBS to be used for high-throughput targeted and untargeted mass-spectrometric analyses. Mass spectrometry-based DBS assays have been applied to the detection of a broad range of analytes, including organic acids, hormones, peptides, amino acids, sugars, drugs, and environmental pollutants (11–14). Beyond the core panel, mass spectrometry methods have been developed to include markers for other pathological conditions such as mucopolysaccharidoses, X-linked adrenoleukodystrophy, β-thalassemia, or congenital disorders of glycosylation, which are being integrated into clinical screening programs (15–18).

DBS lipidomics, on its turn, remains primarily a research application rather than a routine clinical method. There is literature confirming that DBS mass spectrometry analysis can be effective for whole blood analysis (19–21). There is also evidence that current DBS lipidomics technology is a good alternative to plasma lipidomics in terms of reproducibility, sample size, and certain lipid coverage (20, 21). However, the lipid profiles acquired from DBS can differ from plasma (22), and further investigation of comparability is necessary.

Our group recently developed a method of shotgun lipidomic analysis in DBS samples and conducted a present study to compare data from parallel collected DBS and blood plasma samples (i) in absolute concentrations and (ii) in response to dietary intervention. For this, DBS and blood plasma were collected from women with overweight or obesity undergoing time-restricted eating (TRE) intervention. TRE is a promising dietary approach to improve metabolic state and better control body weight in obesity and type 2 diabetes (23). Samples were collected in our recently completed crossover trial investigating cardiometabolic effects of two different TRE regimens – an early TRE (eTRE, eating from 8 am to 4 pm) and a late TRE (lTRE, eating from 1 pm to 9 pm) (24–26). DBS lipid profiles showed high similarity to plasma in absolute values and TRE-induced alterations with some method-specific differences.

## Materials and Methods

### Study design and participant characteristics

Thirty-one overweight or obese women have completed the randomized 10-weeks crossover clinical trial. Details of the participant recruitment, their clinical characteristics, dietary interventions, and adherence assessment were published elsewhere (27, 28). In brief, inclusion criteria were female sex, age between 18 and 70 years, and BMI between 25 and 35 kg/m^2^. Exclusion criteria were diabetes type 1 or type 2 and any other diseases or medications affecting glucose metabolism, appetite or immune function, shift work, special diets, and travel across more than one time zone one month before or during the study. Study protocol was approved by the Ethics Committee of the University of Potsdam (EA No. 8/2019) and comply with the Declaration of Helsinki of 1975 as revised in 2013. All participants provided written informed consent prior to the study participation. The study was registered at clinicaltrials.gov on 17.04.2020 (Identifier: NCT04351672).

Detailed description of the study protocol was published recently (27, 28). In brief, after a 2-4-week baseline phase, two isocaloric 2-week interventions – (i) eTRE and (ii) lTRE - were conducted, separated by a 2-week washout phase (**Figure 1A**). In the TRE intervention, participants were asked to consume the same kind and amount of food as during the baseline phase but to reduce their eating window to 8 h per day for a daytime from 8 am to 4 pm (eTRE) or from 1 pm to 9 pm (lTRE) and return to the usual eating times in the washout phase. Participants were asked to maintain their usual physical activity and sleep during the whole study, and eating behavior, physical activity and sleep-wake rhythms were monitored using wearables or paper-based logs (27, 28).

**Figure 1.**
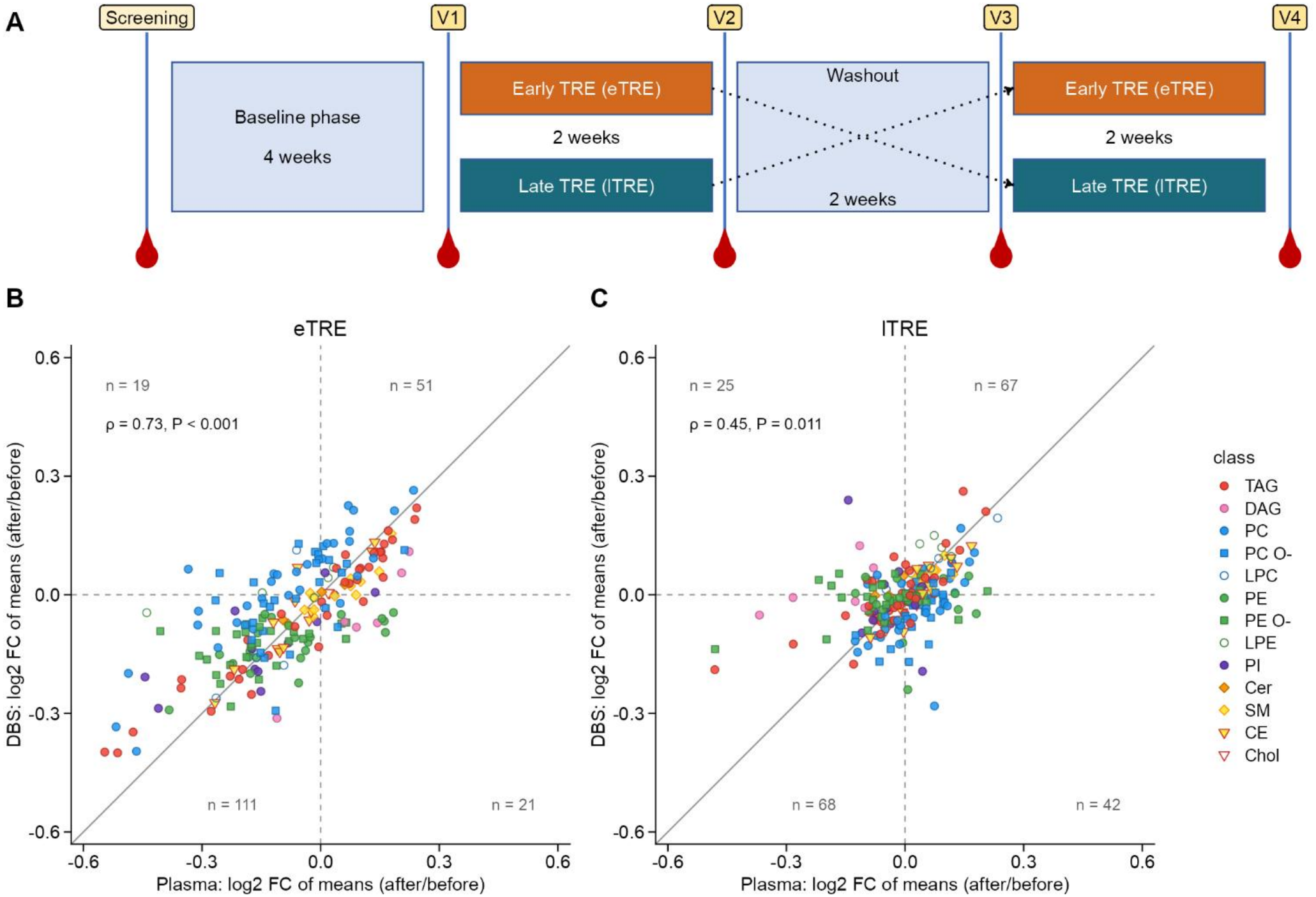
Directional concordance of lipid responses to TRE between DBS and plasma. (A) Study design. Early TRE (eTRE, orange), eating window between 8 a.m. and 4 p.m.; late TRE (lTRE, petrol), eating window between 1 p.m. and 9 p.m.; red drops indicate the collection of blood samples for lipidomic analysis; V, visit. (B, C) log2 fold change (after/before) of the 202 lipid species measured in both matrices within eTRE (B) and lTRE (C), plasma (x-axis) vs. DBS (y-axis). Species are coloured by lipid class; numbers give the count of species per quadrant. Quadrants I and III: change in the same direction in both matrices. Solid line: identity. ρ, Spearman correlation; P, swap permutation test. DBS: N = 31; plasma: N = 30 for eTRE and N = 31 for lTRE.

At initial screening and before and after each intervention, metabolic examination of participants was conducted after an overnight fast using anthropometric measurements, 75 g-oral glucose tolerance test (OGTT), and blood sample collection (27). Based on screening OGTT, individuals were classified as having IFG if their fasting glucose was 100–125 mg dL^−1^, and as having IGT if their 2 h glucose was 140–199 mg dL^−1^.

### DBS and blood plasma collection

Participants were instructed to avoid intense physical activity, alcohol, and caffeine consumption for 24 h before blood collection. Blood samples were drawn after an overnight fast at 9.30 a.m. before and after eTRE and lTRE interventions (visits 1-4 at **Figure 1A**). For DBS sampling, fingertips were sanitized with an isopropylic alcohol, and capillary blood was obtained by pricking the fingertips with a sterile lancet. After discarding the first blood drop, the second blood drop was directly placed on the DBS card (Whatman 903 Protein Saver filter paper), to obtain a blood stain of approximately 1 cm diameter. DBS cards were dried for at least 3 h, but as longest as 12 h, at room temperature and stored at -80 °C in a plastic bag containing a desiccant material till the transport to the lipidomic lab. For plasma samples, venous blood was collected from the arm vein into EDTA monovettes (Sarstedt, Germany), centrifuged at 1,800 × g for 10 min at 4°C, frozen immediately after the centrifugation and stored at -80°C until analysis.

### Lipidomics analyses of DBS and plasma samples

Lipidomic measurements in blood samples were performed using mass spectrometry-based shotgun lipidomic analysis at Lipotype GmbH (Dresden, Germany) as described (29). Lipids were extracted directly from the filter paper with methyl tert-butyl ether/methanol (7:2, V:V). Lipid class-specific internal standards were added before extraction. DBS samples were kept at −80 °C until analysis and underwent one freeze–thaw cycle before extraction. Extraction blanks and reference samples were processed alongside the study samples in each batch.

The Lipidomics Standard Initiative minimal reporting checklist for DBS study can be found at https://doi.org/10.5281/zenodo.24563625.

For lipid extraction from plasma, an equivalent of 1 μl of undiluted plasma was used, and plasma lipids were extracted with methyl tert-butyl ether/methanol (7:2, V:V) (30). Samples were analyzed by direct infusion in a QExactive mass spectrometer (Thermo Scientific, Bremen, Germany) equipped with a TriVersa NanoMate ion source (Advion Biosciences, Ithaca, New York, United States of America). Samples were analyzed in both positive and negative ion modes with a resolution of R_m/z = 200_ = 280,000 for MS and _Rm/z = 200_ = 17,500 for MSMS experiments in a single acquisition. Lipids were identified and quantified employing the proprietary LipotypeXplorer software. Lipid intensities were normalized to lipid class-specific internal standards, and data were reported relative to the total amount of detected lipids as a molar percentage (mol%). Analytical quality was evaluated by incorporating reference and blank samples. Lipid species present in less than 70% of all samples were excluded, resulting in a total of 280 lipid species in DBS vs. 300 lipids in plasma for further analysis (Table S2). This procedure accounted for 97.9 ± 0.9 % and 98.9 ± 0.6 % of the total lipid content in DBS and plasma, respectively.

The Lipidomics Standard Initiative minimal reporting checklist for plasma study can be found at https://doi.org/10.5281/zenodo.24563667

Lipid species were annotated based on their molecular composition, indicating the sum of carbon atoms in the hydrocarbon moiety, the sum of double bonds, and the sum of hydroxyl groups. For instance, PI 34:1;0 denotes phosphatidylinositol with a total length of its fatty acids equal to 34 carbon atoms, total number of double bonds in its fatty acids equal to 1, and 0 hydroxylations. The annotation of lipid subspecies provides additional information on the exact identity of their acyl moieties and their sn-position (if available). For example, PI 18:1;0_16:0;0 denotes phosphatidylinositol with octadecenoic (18:1;0) and hexadecanoic (16:0;0) fatty acids, for which the exact position (sn-1 or sn-2) in relation to the glycerol backbone cannot be discriminated (underscore “_” separating the acyl chains). In contrast, PC O-18:1;0/16:0;0 denotes an ether-phosphatidylcholine, where an alkyl chain with 18 carbon atoms and 1 double bond (O-18:1;0) is ether-bound to sn-1 position of the glycerol, and a hexadecanoic acid (16:0;0) is connected via an ester bond to the sn-2 position of the glycerol (slash “/” separating the chains signifies that the sn-position on the glycerol can be resolved). Lipid identifiers from the SwissLipids database (31) and the shorthand notation for MS-derived lipid structures (32) are provided. All lipid species and classes identified by this method are shown in **Table S1, S2**.

### Assessment of lipid enzyme activity indices

Based on the level of specific lipids, the overall amount of fatty acids (FA) within complex lipids was assessed. Enzyme activity indices were calculated as ratio between two FAs and used as surrogate activity markers of corresponding enzyme responsible for the conversion from one FA to another. Following indices were assessed in this study: D5D/FADS1, D6D/FADS2, ELOVL5, ELOVL6, SCD1/D9D (C16), SCD1/D9D (C18), SCD1/D9D (C18+16), and TAG/DAG ratio (25, 33). Benjamini-Hochberg correction of the index tests was applied within these eight indices.

### Statistical Analyses

Statistical analyses were performed with R version 4.2.3 (R Foundation for Statistical Computing, Vienna, Austria) using the tidyverse version 2.0.0 package. P < 0.05 was considered statistically significant in all analyses. Changes of lipid data within interventions (after vs. before) and between interventions (change within eTRE vs. change within lTRE) were tested with paired Wilcoxon signed-rank tests. For multiple testing correction, the Benjamini-Hochberg (BH) method was used within each feature type and comparison. P values given in the text and figures are BH-adjusted unless stated otherwise. Data are presented as means (standard deviation, SD) for parameters with normal distribution and medians (25th and 75th interquartile range, IQR) for parameters with non-normal distribution if not stated otherwise. Changes within and between interventions are reported as the mean of the paired differences with 95% confidence interval. Analyses were performed across individual lipid species, lipid class profiles, fatty acid compositions, and enzymatic activity indices. Correlations between DBS and plasma were calculated per lipid species as Pearson’s r with 95% confidence interval, using all paired DBS and plasma samples (mol%). To compare the structural composition of lipids between DBS and plasma, weighted average for double bond and carbon chain length were calculated per lipid class. To validate DBS as an alternative sampling matrix, fold-change concordance was assessed through quadrant analysis of log2-transformed intervention responses to evaluate directional agreement between DBS and plasma. Fold changes were calculated as the ratio of the mean after to the mean before the intervention and are reported as log2 values. Concordance between DBS and plasma was assessed by the Spearman correlation of the species fold changes. Its significance was tested by permutation: before and after values were randomly swapped within each participant with both measurements in DBS, the DBS fold changes were recalculated, and the correlation was recomputed (5,000 permutations, fixed seed, two-sided). This procedure preserves the correlation between lipid species. For the replication analysis, the lipid species and indices significantly altered in the previous plasma study, which used absolute amounts (25), were tested in DBS; directional agreement was assessed with a sign test, and BH correction was applied within this pre-specified set. In the previous plasma study, indices were calculated over all lipids, within membrane lipids (all lipids except the storage lipids TAG and CE; w/o storage), within storage lipids, within each lipid category (glycerolipids, GL; glycerophospholipids, GP; sphingolipids, SP; sterol lipids, ST) and within each lipid class. Changes of fatty acids along the polyunsaturated fatty acid pathway were summarised from the tests of fatty acids per lipid class and of the indices; no additional tests were performed. Shotgun lipidomics does not resolve double-bond positions; n-3 and n-6 isomers of FA 18:2 and 18:3 were therefore not distinguished.

## Results

### Detected plasma lipids in DBS and plasma

DBS and plasma samples were collected from 31 women with overweight or obesity (age: 62 (53–65) years; BMI: 30.5 ± 2.9 kg/m^2^) without diabetes, which baseline characteristics are shown in **Table 1**. 18 participants had normal glucose tolerance (NGT) and 13 - impaired fasting glucose /impaired glucose tolerance (IFG/IGT).

**Table 1.** Baseline characteristics of study participants.

| **Characteristics** |  |
|---|---|
| N (% Female) | 31 (100%) |
| Age | 62 (53-65) |
| BMI (kg/m<sup>2</sup>) | 30.5 ± 0.5 |
| Height (m) | 1.65 ± 0.07 |
| Weight (kg) | 82.5 ± 8.4 |
| Waist circumference (cm) | 99 ± 9 |
| Total cholesterol (mmol/L) | 5.63 ± 0.92 |
| HDL cholesterol (mmol/L) | 1.46 (1.33-1.65) |
| LDL cholesterol (mmol/L) | 3.47 ± 0.82 |
| Triglycerides (mmol/L) | 1.35 ± 0.62 |
| Fasting glucose (mg/dL) | 90 (87-96) |
| Glycemic state (NGT:IFG/IGT) | 18:13 |
| HbA1c (%) | 5.50 (5.22-5.70) |

Abbreviations: BMI, body mass index; HDL, high-density lipoprotein; LDL, low-density lipoprotein; NGT, normal glucose tolerance; IFG/IGT, impaired fasting glucose/impaired glucose tolerance; HbA1c, hemoglobin A1C. For parameters with normal distribution mean and SD are reported, for parameters with non-normal distribution median and 25th IQR, and 75th IQR are reported.

Lipid species from 17 lipid classes were detected, identified, and quantified in DBS: cholesterol [Chol], cholesteryl esters [CE], triacylglycerols [TAG], diacylglycerols [DAG], phosphatidylcholines [PC], phosphatidylcholine ethers [PC O-], phosphatidylethanolamines [PE], phosphatidylethanolamine ethers [PE O-], phosphatidylinositols [PI], phosphatidylserines [PS], phosphatidic acids [PA], lysophosphatidylcholines [LPC], lysophosphatidylethanolamines [LPE], lysophosphatidylethanolamine ethers [LPE O-], lysophosphatidylglycerols [LPG], sphingomyelins [SM], and ceramides [Cer]. In plasma, 14 lipid classes were quantified (**Table S1)**, including hexosylceramides (HexCer), which were not detected in DBS. Of these, 13 lipid classes were shared between both matrices (Cer, CE, Chol, DAG, LPC, LPE, PC, PC O-, PE, PE O-, PI, SM, and TAG). Four classes were unique to DBS (LPE O-, LPG, PA, and PS), while one class was unique to plasma (HexCer). Lipid species present in less than 70% of all samples were excluded, resulting in a total of 280 lipid species in DBS vs. 300 lipids in plasma for further analysis (**Table S2**). This procedure accounted for 97.9 ± 0.9 % and 98.9 ± 0.6 % of the total lipid content in DBS and plasma, respectively.

### Lipid profiles in DBS compared to plasma samples

To evaluate the differences in lipid profiles between DBS and plasma, we compared a lipid class distribution in both sample types. For this, we assessed the proportion of each lipid class relative to the total amount of detected lipids and expressed it as a molar fraction (molar percentage, mol%). Most lipid classes showed similar relative distributions between sample types with higher proportion of PE, PS, PI, and SM and lower TAG, CE, and DAG in DBS (**Figure 2A, Table S1**), which largely reflects lipid representation in cellular components of the DBS sample.

**Figure 2.**
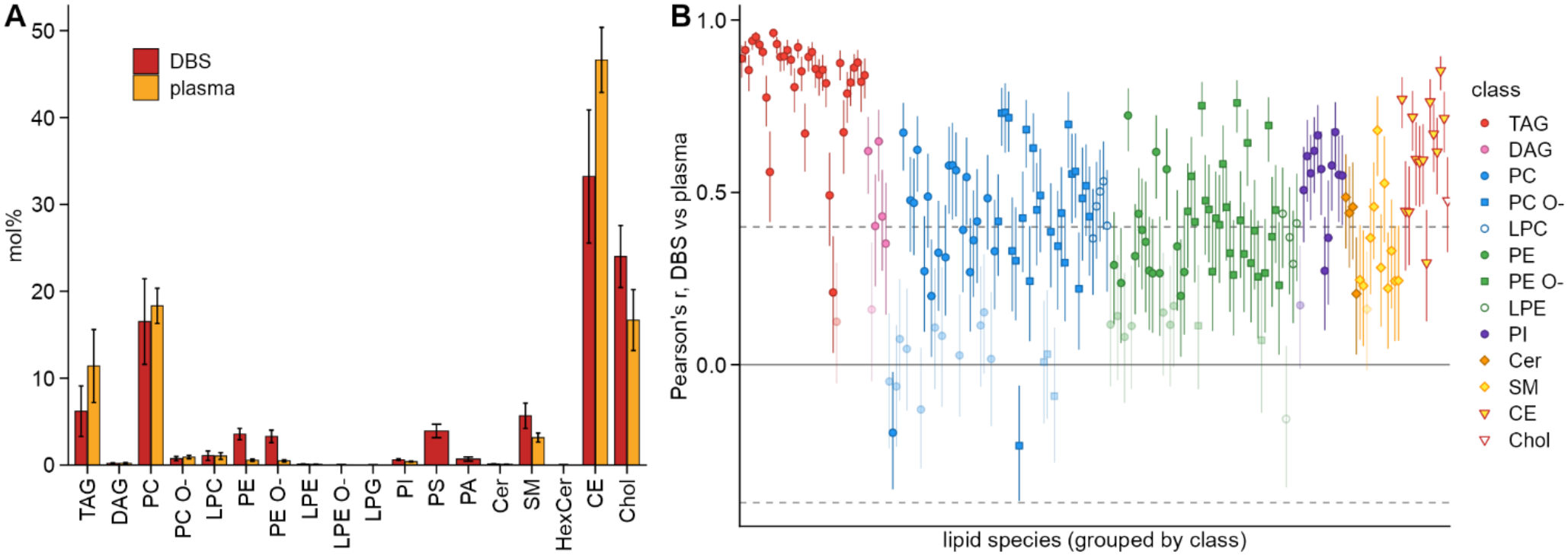
Lipid profiles in DBS and plasma samples. (A) Lipid classes and their abundance relative to the total amount of detected lipids in both sample types (in mol%, molar percentage). Most lipid classes showed similar relative distributions between sample types. Differences reflect cellular content in DBS versus lipoprotein-associated lipids in plasma. (B) Correlations for individual lipid species between paired DBS and plasma samples. Pearson correlation coefficients (r) with 95% CI are shown. High correlations (r > 0.8) indicate strong agreement; low correlations (r < 0.5) suggest matrix-specific effects or measurement variability. Most lipid species showed moderate to strong correlations across the lipidome.

We further conducted correlation analysis to evaluate linear relationships across individual lipid species between paired DBS and plasma measurements and mostly found moderate to strong correlations (r>0.5) for the majority of lipid species (**Figure 2B, Table S3**). Neutral lipids (TAG, CE) showed higher correlation coefficients, while phospholipids (PC, PE) and lysolipids demonstrated higher variability between sample types.

Finally, to examine the structural composition of lipid classes between DBS and plasma samples, we compared the relationship between weighted average of fatty acid saturation (double bonds) and chain length for each lipid class. Neutral lipid classes such as TAG, CE, and DAG showed strong structural agreement between DBS and plasma, while phospholipid classes (PC, PE, PI, SM) exhibited larger discrepancies (**Figure S1**).

### Concordance of the DBS lipidome response compared to plasma samples

Beyond analysis of absolute concentrations, we assessed lipidome changes in response to the dietary intervention in DBS samples and compared them to plasma. Study participants underwent a TRE intervention (27, 28) by following a two-week early TRE (eTRE, eating from 8 am to 4 pm) and a two-week late TRE (lTRE, eating from 1 pm to 9 pm) regimens in a crossover design (**Figure 1A)**. They showed a high timely adherence of 96.5 % (6.3 %) in eTRE and 97.7 % (6.1 %) in lTRE. Eating timing, food composition, and physical activity during the study periods are summarized in **Table S4**. Changes of anthropometric and cardiometabolic parameters were published previously (24) and are shortly summarized in **Table S5.** Lipidome analysis was conducted in DBS and blood plasma samples, collected before and after eTRE and lTRE interventions at 9:30 am after overnight fast. Both DBS and plasma analyses revealed significant remodeling of the lipidome in response to the intervention.

To generally overview a directional concordance of lipid responses to TRE between DBS and plasma, the log2 fold changes (after/before) of the 202 lipid species measured in both matrices were plotted for DBS vs. plasma (**Figure 1B, C**). Most species changed in the same direction in both matrices (quadrants I and III: 162 of 202 species within eTRE and 135 of 202 within lTRE), with larger dietary responses and higher concordance for eTRE than for lTRE. Neutral storage lipids (TAG, CE, DAG) showed stronger concordance, while phospholipids (PC, PE, PI, PS) demonstrated more variable patterns. The fold changes in DBS correlated with those in plasma (eTRE: Spearman ρ = 0.73, P < 0.001; lTRE: ρ = 0.45, P = 0.011; **Figure 1B, C**). At the level of the 13 lipid classes, the correlation was not significant (ρ = 0.29 and 0.34; P = 0.44 and 0.32).

For the detailed assessment of intervention-induced changes, DBS lipid patterns were analyzed for alterations of lipid species, fatty acids, indices of desaturase and elongase activities and the TAG/DAG ratio – and compared with changes observed in plasma samples.

### TRE-induced changes in lipid species

Within eTRE, 50 of the 280 lipid species in DBS were nominally altered (P < 0.05), but none remained significant after BH correction; the same was true within lTRE (21 nominally altered species) and between interventions (20) (**Figure S2A-C; Tables S6, S7**).

In plasma, changes of more lipid species were revealed and remained significant after the correction for multiple testing – 44 lipids from 95 within eTRE and 3 from 30 within lTRE, but 0 from 28 lipids were significant after the BH correction between eTRE and lTRE interventions (**Figure S2D-F**). Generally, both DBS and plasma analyses revealed the similarity in remodeling of glycerophospholipids such as PC, PE and SM upon TRE intervention, especially eTRE.

To test whether DBS reproduces the plasma response at the species level, the analysis was restricted to the 103 lipid species significantly altered by eTRE in the previously published plasma study, which used absolute amounts (25). When the same plasma data were expressed in mol%, 101 of these 103 species (98%) changed in the same direction, confirming that the reference set is robust to the choice of quantitation unit (**Table S9)**. Of these, 72 were measured in DBS; 56 (78%) changed in the same direction (sign test P < 0.001), 23 reached nominal significance (P < 0.05), and 10 remained significant after BH correction within this pre-specified set (**Figure 3A; Table S8**).

**Figure 3.**
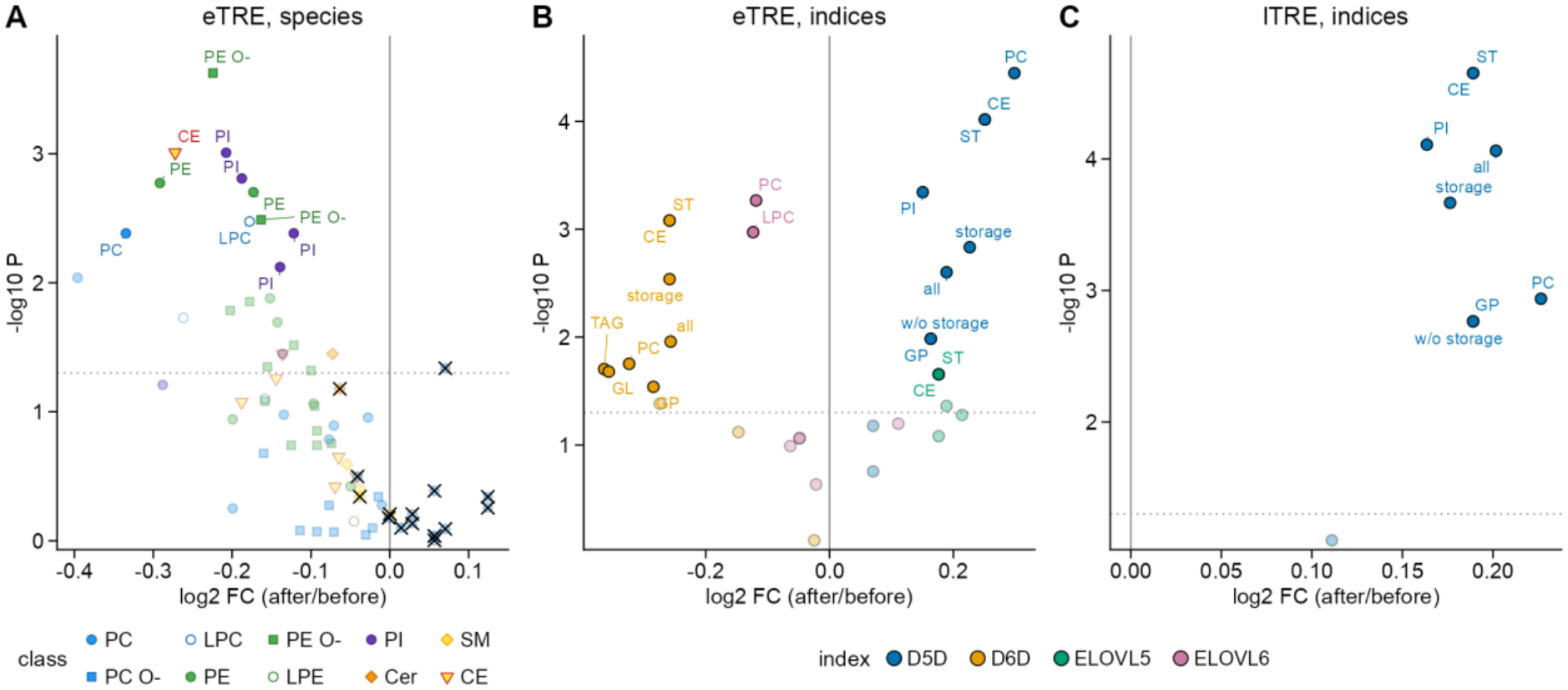
Replication of the plasma results in DBS. Lipid species and indices that were significantly altered in the previous plasma study (absolute amounts; PMID: 41186047) and are measured in DBS: (A) lipid species within eTRE (72 of 103), (B) indices within eTRE (33 of 48), (C) indices within lTRE (9 of 10). x-axis: log2 fold change (after/before) in DBS; y-axis: −log10 P in DBS. Opaque points: BH-adjusted P < 0.05; translucent points: not significant; ×: change opposite to the direction in plasma; dotted line: P = 0.05. (A) Colours and symbols: lipid classes. (B, C) Colours: enzyme; labels: lipid class, lipid category or lipid group from which the index is calculated (Methods), shown for significant indices. N = 31 (DBS, all panels).

### TRE-induced changes in fatty acids and desaturase and elongase indices

Level of specific fatty acids (FA) within complex lipids in DBS and plasma are shown in **Table S10 and Table S11.** Within eTRE, precursor and intermediate fatty acids (FA 18:3, 20:3 and 20:5) decreased, whereas the end products arachidonic acid (FA 20:4) and docosahexaenoic acid (FA 22:6) increased across lipid classes, in both DBS and plasma (**Figure 4, Table S12**). Of the 133 fatty acid features per lipid class measured in both matrices, 17 were significantly altered within eTRE in DBS and 37 in plasma; all 14 features significant in both matrices changed in the same direction (Spearman ρ = 0.64). Within lTRE, the changes were limited to D5D-related fatty acids (**Figure S3**).

**Figure 4.**
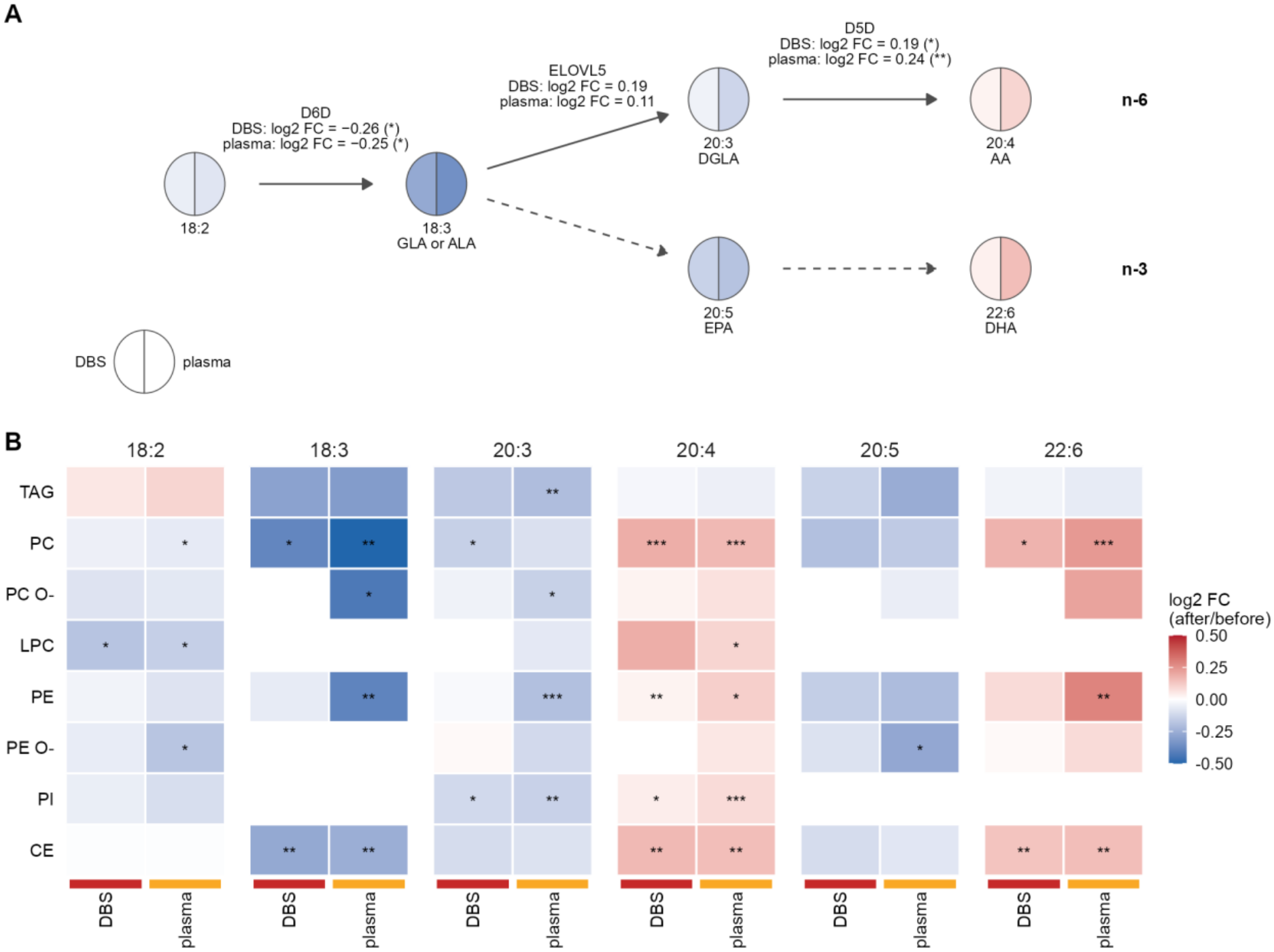
Shift along the polyunsaturated fatty acid (PUFA) pathway within eTRE in DBS and plasma. (A) Simplified PUFA pathway. FA 18:2 and 18:3 may contain n-6 and n-3 isomers (18:3: γ-linolenic acid, GLA, or α-linolenic acid, ALA); FA 20:3 and 20:4 are assigned to the n-6 branch (dihomo-γ-linolenic acid, DGLA; arachidonic acid, AA), FA 20:5 and 22:6 to the n-3 branch (eicosapentaenoic acid, EPA; docosahexaenoic acid, DHA). Nodes: median log2 fold change (after/before) of the fatty acid over lipid classes, DBS (left half) and plasma (right half). Solid arrows: single steps, labelled with the log2 fold change of the index; dashed arrows: multiple steps. (B) log2 fold change (after/before) of each fatty acid per lipid class. * P < 0.05, ** P < 0.01, *** P < 0.001 (BH-adjusted). DBS: N = 31; plasma: N = 30.

Based on the level of specific fatty acids (FA) within complex lipids, we further quantified indices of desaturation and elongation as surrogate markers of corresponding enzyme activity, as well as TAG/DAG index as a marker of lipid turnover (25, 33) (**Table S13**). In DBS, the desaturation index delta-5 desaturase/fatty acid desaturase 1 (D5D/FADS1, calculated as FA 20:4 to FA 20:3 ratio) increased within both eTRE and lTRE (P = 0.020 and P = 0.001, respectively; **Figure 5A**, **Table S14**) without difference between interventions. The delta-6 desaturase/fatty acid desaturase 2 (D6D/FADS2) index decreased within eTRE (P = 0.047; **Figure 5B**), whereas delta-9 desaturase/stearoyl-CoA desaturase (D9D/SCD1) did not change (**Figure 5C**). In plasma, D5D/FADS1 increased likewise within both eTRE and lTRE (P = 0.001 and P < 0.001, respectively). Further, analysis of plasma samples revealed an increase of D9D/SCD1 C18 (P = 0.004) and a decrease of D6D/FADS2 (P = 0.024) within eTRE (**Figure 5B, C**).

**Figure 5.**
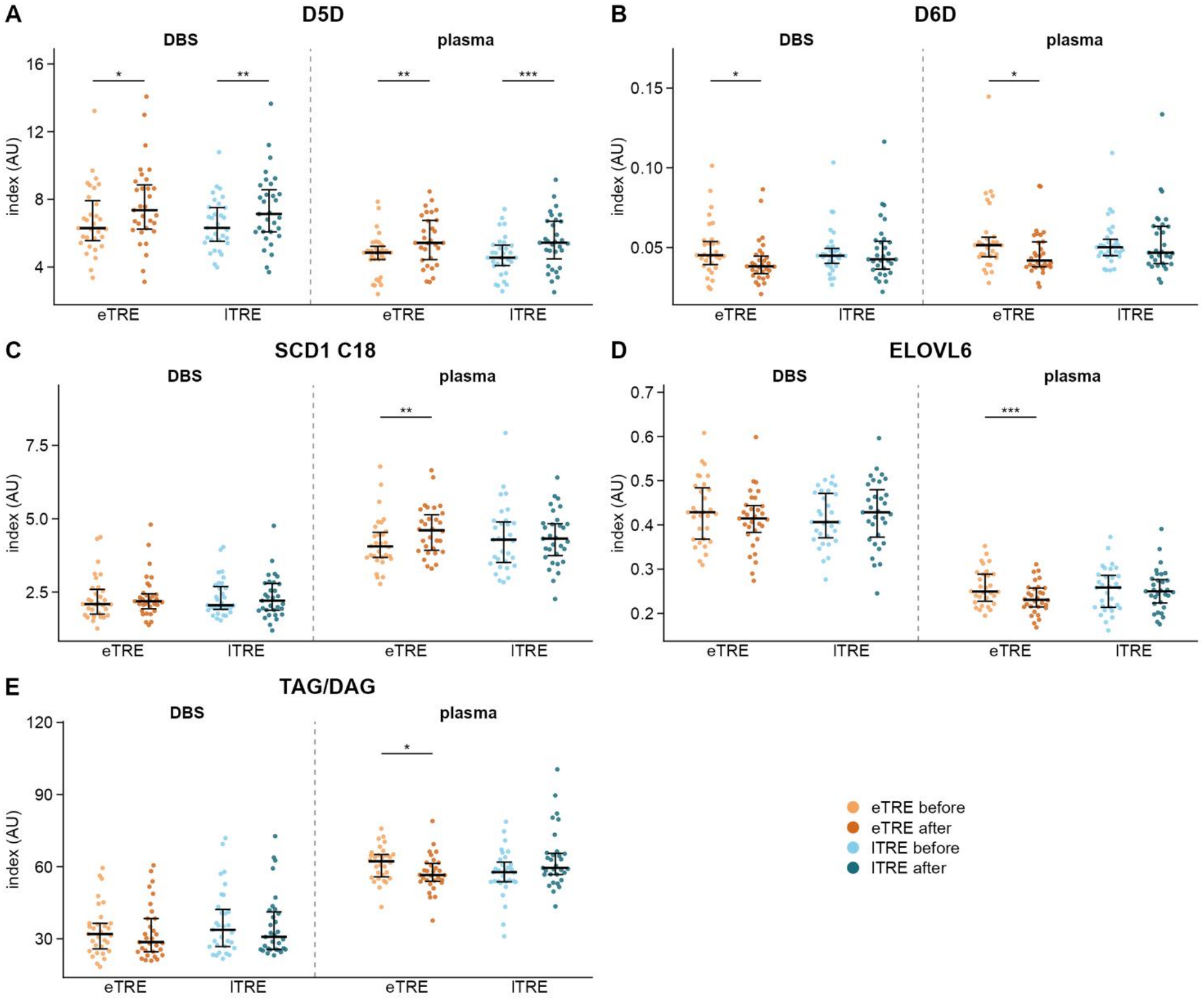
Indices in DBS and plasma. Indices before (light) and after (dark) the intervention, eTRE (orange) and lTRE (petrol), DBS (left) and plasma (right) in each panel: (A) D5D/FADS1; (B) D6D/FADS2; (C) D9D/SCD1 C18; (D) ELOVL6; (E) TAG/DAG. Points: participants; bars: median and IQR. * P < 0.05, ** P < 0.01, *** P < 0.001 (BH-adjusted). DBS: N = 31; plasma: N = 30 for eTRE and N = 31 for lTRE.

Elongation indices ELOVL6 (calculated as FA 18:0 to FA 16:0 ratio) and ELOVL5 (calculated as FA 20:3 to FA 18:3 ratio) were not altered in DBS (**Figure 5D**). In contrast, plasma analysis revealed a decrease of ELOVL6 (P < 0.001) within eTRE. Further, changes of TAG/DAG index were not detectable in DBS, whereas plasma samples showed a decrease within eTRE (P = 0.012; **Figure 5E**). Within eTRE, seven of the eight indices changed in the same direction in DBS and plasma; the eighth (SCD1 C18+C16) was unchanged in both.

At the enzyme-index level, directional agreement was complete: all 33 eTRE indices measured in DBS changed in the same direction as in plasma (sign test P < 0.001), with 20 significant after BH correction likewise, all 9 lTRE indices replicated in direction (sign test P = 0.004), 8 of them significantly (**Figure 3B, C; Table S8**).

## Discussion

In this study, we established a method of shotgun lipidomic analysis in DBS and compared data from parallel collected DBS and blood plasma samples in absolute concentrations and in response to dietary intervention. The main finding of this study is that DBS lipid profiles showed a high similarity to plasma in absolute values and TRE-induced alterations with some method-specific differences.

To compare absolute values of DBS and plasma analyses, we used several approaches by comparing the lipid class distribution, correlation analysis, and structural composition. Remarkably, all these approaches revealed similarity for most lipids. First, lipid class distribution was similar for most lipid classes. Secondly, correlation analysis across individual lipid species confirmed moderate to strong (r>0.5) linear relationships between DBS and plasma for the larger part lipidome, especially for neutral lipids TAG and CE. This approach confirmed that plasma lipid concentrations are proportionally reflected in DBS measurements, which is critical for determining if DBS can reliably track inter-individual variation or longitudinal changes observed in plasma, that is considered a gold standard in the field.

Thirdly, structural composition of lipids, comprising double bonds and chain length, showed a strong agreement between DBS and plasma for neutral lipid classes TAG, CE, DAG, but larger discrepancies for phospholipid classes. Thus, for neutral lipid classes, DBS preserves not only the quantity of lipid classes (as shown in correlation analysis) but also their structural quality-specifically the balance between saturated and unsaturated species, and the distribution of chain lengths.

Several other discrepancies between sample types were found. In particular, DBS showed higher proportion of PE, PI, and SM relative to the total lipid amount than plasma, most likely due to enrichment from cellular components. Membrane phospholipids such as PE, and PI typically show higher proportional representation in DBS due to contributions from red blood cells (34), which constitute approximately 45% of blood volume (35). Similarly, SM from erythrocyte and platelet membranes may be proportionally elevated. This aligns with published data that lipid profile of DBS is generally comparable to that of whole blood (20). In contrast, greater proportional abundance of storage lipids (TAG, CE, DAG) in plasma suggests these lipids are concentrated in the cell-free fraction, primarily within circulating lipoproteins. Further, in the correlation analysis, certain phospholipids (PC, PE) exhibited more variable correlations between DBS and plasma, which might be again explained by their abundance in cellular membranes, which are present in DBS but not plasma. Thus, discrepancies between sample types might reflect both changes of absolute concentrations or lipid representation in cellular and cell-free fractions.

Beyond absolute values, our study for the first time compared DBS and plasma response to dietary intervention. For this, we used samples collected before and after TRE intervention in a trial investigated effects of eating timing in TRE (24–26). For present study, we reanalyzed data on plasma lipids (25) by expressing them in mol% to ensure direct comparison with DBS data. For TRE-induced intervention responses, we also used several approaches – assessment of a directional concordance between DBS and plasma for general overview and detailed analysis of lipid changes in eTRE and lTRE. The first approach revealed high concordance rates with majority of classes in quadrants I and III of scatter plots supporting the use of DBS as a surrogate of plasma for detecting treatment effects on the lipidome. At the species level, this concordance was confirmed statistically, and the lipid changes reported in the previous plasma study were reproduced in direction in DBS. In line with absolute value analysis, directional concordance assessment showed stronger concordance for neutral lipids, while phospholipids demonstrated more variable patterns.

Remarkable, detailed analysis TRE-induced changes in DBS and plasma provided similar results, showing a larger lipid metabolic response to eTRE compared to lTRE, which is in line with previously published clinical data from our (25) and other groups (36, 37). Indeed, both sample types showed a similarity in remodeling of glycerophospholipids such as PC, PE and SM, and most of the species changes reported in plasma were reproduced in direction in DBS. Further, both DBS and plasma analyses revealed an increase of desaturation index D5D within eTRE and lTRE and a decrease of D6D within eTRE, reflecting a shift from precursor to end-product polyunsaturated fatty acids, which might result in lipid metabolism shift towards the production of more unsaturated fatty acids. Together with the concordant changes of the fatty acids per lipid class, these index changes reflect a coherent shift along the polyunsaturated fatty acid pathway rather than isolated alterations (**Figure 4**). Reduction in D5D activity is associated with type 2 diabetes, metabolic syndrome, elevated fasting plasma triglycerides, HOMA-IR, and HbA1c (38–41). In this context, the observed increase in the FA-derived D5D index in both eTRE and lTRE, align with published beneficial metabolic effects of TRE.

Nevertheless, plasma analysis allowed to reveal more alterations in lipid profile and key enzyme indices compared to DBS. Indeed, more changed lipid species were revealed in plasma and remained significant after the correction for multiple testing (44 in plasma vs. none in DBS) within eTRE. Further, in plasma, alterations of desaturation index D9D C18 and elongation index ELOVL6 were observed within eTRE. Changes of TAG/DAG index were also not detectable in DBS. Summarizing analyses related to the intervention response, a primary distinction lies in the main effects captured by each sample type. The plasma analysis highlights a downregulation of the TAG/DAG ratio, suggesting a shift from lipid storage towards utilization. In contrast, the DBS analysis mainly captured the shift along the polyunsaturated fatty acid pathway, reflected in fatty acid composition and desaturase indices.

Taken together, our study showed that DBS lipidomics represents a reliable alternative to plasma analyses in different research areas. As addressed in detail in the introduction, DBS sampling is minimally invasive, cost-effective method characterized by relatively simple sampling, shipment and storage and well appropriate for self-collection (5, 6). Importantly, DBS samples show good stability and allow to detect a number of metabolites, such as sugars, amino acids, lipids, hormones, vitamins, in a fasting state and their dynamics in metabolic tests, making it a promising tool for metabolic and nutritional research. Indeed, DBS can be used to identify insulin resistance markers during a dietary challenge (42) or to explore dysregulated metabolites in individuals with diabetes (43). It can be also used in large populations for metabolic screening, e.g., for detection of people with pre-symptomatic, early phase of type 1 diabetes (44).

However, our study suggests that the choice of sample matrix appears to influence the detected metabolic signature. Plasma, as the liquid component of blood, is a primary vehicle for transporting circulating lipids, which aligns with the observed changes in the TAG/DAG storage lipid ratio (45). DBS, which consists of whole blood, contains both cellular and plasma components (20, 22). Changes observed in DBS may therefore reflect alterations within blood cell membranes in addition to circulating plasma lipids. Because erythrocytes have a life span of about 120 days, only a small fraction of the erythrocyte membrane pool is renewed during a two-week intervention; this pool may dilute intervention effects in DBS, which is consistent with the weaker DBS–plasma agreement of phospholipids. This hypothesis remains to be tested. However, it is important to note that the process of drying blood on filter paper can introduce artifacts like lipid oxidation and hydrolysis, which requires careful data interpretation (21). While many lipid classes are stable, some can show significant variations depending on storage time and conditions, necessitating standardized protocols (46, 47). In summary, while both sample types are valid for lipidomic analysis, they provide complementary views. Plasma appears more suited for studying systemic changes in energy storage and transport lipids, whereas DBS may offer additional insights into cellular lipid membrane composition, provided that pre-analytical variables are carefully controlled (21, 46).

In summary, our study highlighted using DBS as a reliable alternative to plasma lipidomic in metabolic and nutritional research, although some method-specific differences should be considered.

## Acknowledgments

We acknowledge all study participants for their cooperation and the study center staff for excellent technical assistance.

## Author Contribution

M.J.G. performed lipidomics experiments; M.J.G. and M.S. performed the data analyses; A.M., A.F.H.P., A.K., and O. P.-R. conceptualized the clinical trial; B.P., J.S., and B.S. conducted the trial and provided the samples; O.V. edited the manuscript; C.K. and K.Si contributed to the lipidomics conceptualization; O. P.-R. drafted the manuscript; O.P-R., M.J.G. and C.K. edited the manuscript; O.P-R. have unrestricted access to all data; all authors agreed to submit the manuscript, read and approved the final draft, and take full responsibility of its content, including the accuracy of the data and the fidelity of the trial to the registered protocol and its statistical analysis.

## Data Availability

The data that support the findings of this study are available from the corresponding author upon reasonable request.

