## Supplemental Tables and Figures for "Dried Blood Spot Lipidomics as a Reliable Alternative to Plasma Analyses in Human Nutritional and Metabolic Research"

**Table S1.** Lipid classes and their abundance relative to the total amount of detected lipids in DBS and plasma

| Lipid class abbreviation | Lipid class name | DBS [mol%] | Plasma [mol%] |
|---|---|---|---|
| CE | cholesterol esters | 33.2187 ± 7.6627 | 46.6368 ± 3.7426 |
| Cer | ceramides | 0.1216 ± 0.0199 | 0.0797 ± 0.0128 |
| Chol | cholesterol | 24.0046 ± 3.5657 | 16.6901 ± 3.5079 |
| DAG | diacylglycerols | 0.1853 ± 0.0837 | 0.1978 ± 0.0957 |
| HexCer | hexosylceramides | not detected | 0.0223 ± 0.0084 |
| LPC | lysophosphatidylcholines | 1.0760 ± 0.5396 | 1.0383 ± 0.3881 |
| LPE | lysophosphatidylethanolamines | 0.1044 ± 0.0262 | 0.0779 ± 0.0226 |
| LPE O- | ether-linked lysophosphatidylethanolamines | 0.0264 ± 0.0118 | not detected |
| LPG | lysophosphatidylglycerols | 0.0126 ± 0.0065 | not detected |
| PA | phosphatidic acids | 0.6931 ± 0.2397 | not detected |
| PC | phosphatidylcholines | 16.5186 ± 4.9262 | 18.3243 ± 2.0232 |
| PC O- | ether-linked phosphatidylcholines | 0.7441 ± 0.2416 | 0.9232 ± 0.1950 |
| PE | phosphatidylethanolamines | 3.5648 ± 0.6502 | 0.5630 ± 0.1212 |
| PE O- | ether-linked phosphatidylethanolamines | 3.3033 ± 0.7139 | 0.4820 ± 0.1316 |
| PI | phosphatidylinositols | 0.6238 ± 0.0917 | 0.4026 ± 0.0560 |
| PS | phosphatidylserines | 3.9312 ± 0.7767 | not detected |
| SM | sphingomyelins | 5.6736 ± 1.4602 | 3.1609 ± 0.5200 |
| TAG | triacylglycerols | 6.1978 ± 2.9082 | 11.4018 ± 4.2074 |

Data are shown as mean ± standard deviation.

**Table S2.** Lipid species identified in DBS and plasma samples.

| Feature Shorthand Notation | SwissLipids Name | SwissLipids ID | DBS | Plasma |
| --- | --- | --- | --- | --- |
| CE 14:0;0 | tetradecanoyl-cholesterol | SLM:000500261 | yes | yes |
| CE 15:0;0 | pentadecanoyl-cholesterol | SLM:000500263 | yes | yes |
| CE 16:0;0 | hexadecanoyl-cholesterol | SLM:000389778 | yes | yes |
| CE 16:1;0 | Sterol ester (27:1/16:1) | SLM:000500345 | yes | yes |
| CE 17:0;0 | heptadecanoyl-cholesterol | SLM:000500268 | no | yes |
| CE 17:1;0 | Sterol ester (27:1/17:1) | | yes | yes |
| CE 18:0;0 | octadecanoyl-cholesterol | SLM:000500276 | yes | yes |
| CE 18:1;0 | Sterol ester (27:1/18:1) | SLM:000500351 | yes | yes |
| CE 18:2;0 | Sterol ester (27:1/18:2) | SLM:000500350 | yes | yes |
| CE 18:3;0 | Sterol ester (27:1/18:3) | SLM:000500349 | yes | yes |
| CE 20:2;0 | Sterol ester (27:1/20:2) | SLM:000500357 | no | yes |
| CE 20:3;0 | Sterol ester (27:1/20:3) | SLM:000500356 | yes | yes |
| CE 20:4;0 | Sterol ester (27:1/20:4) | SLM:000500355 | yes | yes |
| CE 20:5;0 | Sterol ester (27:1/20:5) | SLM:000500354 | yes | yes |
| CE 22:6;0 | Sterol ester (27:1/22:6) | SLM:000500361 | yes | yes |
| Cer 34:1;2 | Ceramide (d34:1) | SLM:000391236 | yes | no |
| Cer 36:1;2 | Ceramide (d36:1) | SLM:000391261 | yes | no |
| Cer 40:0;2 | Ceramide (d40:0) | SLM:000391322 | no | yes |
| Cer 40:1;2 | Ceramide (d40:1) | SLM:000391319 | yes | yes |
| Cer 40:2;2 | Ceramide (d40:2) | SLM:000391317 | yes | yes |
| Cer 42:0;2 | Ceramide (d42:0) | SLM:000391349 | no | yes |
| Cer 42:1;2 | Ceramide (d42:1) | SLM:000391346 | yes | yes |
| Cer 42:2;2 | Ceramide (d42:2) | SLM:000391345 | yes | yes |
| Chol | cholesterol | SLM:000000287 | yes | yes |
| DAG 16:0;0_18:1;0 | Diacylglycerol (16:0_18:1) | SLM:000308862 | yes | yes |
| DAG 16:0;0_18:2;0 | Diacylglycerol (16:0_18:2) | SLM:000308863 | yes | yes |
| DAG 16:1;0_18:1;0 | Diacylglycerol (16:1_18:1) | SLM:000308894 | yes | yes |
| DAG 18:0;0_18:2;0 | Diacylglycerol (18:0_18:2) | SLM:000308985 | yes | no |
| DAG 18:1;0_18:1;0 | Diacylglycerol (18:1_18:1) | SLM:000309012 | yes | yes |
| DAG 18:1;0_18:2;0 | Diacylglycerol (18:1_18:2) | SLM:000309013 | yes | yes |
| DAG 18:1;0_18:3;0 | Diacylglycerol (18:1_18:3) | SLM:000309014 | yes | yes |
| DAG 18:2;0_18:2;0 | Diacylglycerol (18:2_18:2) | SLM:000309040 | yes | no |
| HexCer 40:1;2 | Hexosyl ceramide (d40:1) | SLM:000390387 | no | yes |
| HexCer 42:1;2 | Hexosyl ceramide (d42:1) | SLM:000390412 | no | yes |
| HexCer 42:2;2 | Hexosyl ceramide (d42:2) | SLM:000390411 | no | yes |
| LPC 16:0;0 | Phosphatidylcholine (16:0_0:0) | SLM:000063723 | yes | yes |
| LPC 16:1;0 | Phosphatidylcholine (16:1_0:0) | SLM:000063777 | no | yes |
| LPC 18:0;0 | Phosphatidylcholine (18:0_0:0) | SLM:000063933 | yes | yes |
| LPC 18:1;0 | Phosphatidylcholine (18:1_0:0) | SLM:000063983 | yes | yes |
| LPC 18:2;0 | Phosphatidylcholine (18:2_0:0) | SLM:000064032 | yes | yes |
| LPC 20:3;0 | Phosphatidylcholine (20:3_0:0) | SLM:000064347 | no | yes |
| LPC 20:4;0 | Phosphatidylcholine (20:4_0:0) | SLM:000064388 | yes | yes |
| LPE 16:0;0 | Phosphatidylethanolamine (16:0_0:0) | SLM:000067687 | yes | yes |
| LPE 18:0;0 | Phosphatidylethanolamine (18:0_0:0) | SLM:000067897 | yes | yes |
| LPE 18:1;0 | Phosphatidylethanolamine (18:1_0:0) | SLM:000067947 | yes | yes |

| Feature Shorthand Notation | SwissLipids Name | SwissLipids ID | DBS | Plasma |
| --- | --- | --- | --- | --- |
| LPE 18:2;0 | Phosphatidylethanolamine (18:2_0:0) | SLM:000067996 | no | yes |
| LPE 20:0;0 | Phosphatidylethanolamine (20:0_0:0) | SLM:000068182 | no | yes |
| LPE 20:1;0 | Phosphatidylethanolamine (20:1_0:0) | SLM:000068226 | no | yes |
| LPE 20:2;0 | Phosphatidylethanolamine (20:2_0:0) | SLM:000068269 | no | yes |
| LPE 20:4;0 | Phosphatidylethanolamine (20:4_0:0) | SLM:000068352 | yes | yes |
| LPE 22:6;0 | Phosphatidylethanolamine (22:6_0:0) | SLM:000068676 | yes | yes |
| LPE O-16:1;0 | Phosphatidylethanolamine (O-16:1_0:0) | SLM:000069941 | yes | no |
| LPE O-18:1;0 | Phosphatidylethanolamine (O-18:1_0:0) | SLM:000070201 | yes | no |
| LPG 22:6;0 | Phosphatidylglycerol (22:6_0:0) | SLM:000072640 | yes | no |
| PA 16:0;0_18:1;0 | Phosphatidate (16:0_18:1) | SLM:000059765 | yes | no |
| PA 16:0;0_18:2;0 | Phosphatidate (16:0_18:2) | SLM:000059766 | yes | no |
| PA 18:0;0_18:1;0 | Phosphatidate (18:0_18:1) | SLM:000059971 | yes | no |
| PA 18:0;0_18:2;0 | Phosphatidate (18:0_18:2) | SLM:000059972 | yes | no |
| PA 18:1;0_18:1;0 | Phosphatidate (18:1/18:1) | SLM:000082169 | yes | no |
| PA 16:0;0_20:3;0 | Phosphatidate (16:0_20:3) | SLM:000059773 | yes | no |
| PA 18:1;0_18:2;0 | Phosphatidate (18:1_18:2) | SLM:000060021 | yes | no |
| PA 16:0;0_20:4;0 | Phosphatidate (16:0_20:4) | SLM:000059774 | yes | no |
| PA 18:2;0_18:2;0 | Phosphatidate (18:2/18:2) | SLM:000082235 | yes | no |
| PA 18:0;0_20:4;0 | Phosphatidate (18:0_20:4) | SLM:000059980 | yes | no |
| PA 18:0;0_20:5;0 | Phosphatidate (18:0_20:5) | SLM:000059981 | yes | no |
| PA 18:1;0_20:4;0 | Phosphatidate (18:1_20:4) | SLM:000060029 | yes | no |
| PC 14:0;0_16:0;0 | Phosphatidylcholine (14:0_16:0) | SLM:000063559 | no | yes |
| PC 15:0;0_16:0;0 | Phosphatidylcholine (15:0_16:0) | SLM:000063670 | no | yes |
| PC 14:0;0_18:0;0 | Phosphatidylcholine (14:0_18:0) | SLM:000063563 | yes | yes |
| PC 16:0;0_16:0;0 | Phosphatidylcholine (16:0/16:0) | SLM:000088143 | yes | yes |
| PC 15:0;0_17:0;0 | Phosphatidylcholine (15:0_17:0) | SLM:000063673 | no | yes |
| PC 14:0;0_18:1;0 | Phosphatidylcholine (14:0_18:1) | SLM:000063564 | no | yes |
| PC 16:0;0_16:1;0 | Phosphatidylcholine (16:0_16:1) | SLM:000063725 | no | yes |
| PC 14:0;0_18:2;0 | Phosphatidylcholine (14:0_18:2) | SLM:000063565 | no | yes |
| PC 16:1;0_16:1;0 | Phosphatidylcholine (16:1/16:1) | SLM:000088209 | no | yes |
| PC 15:0;0_18:1;0 | Phosphatidylcholine (15:0_18:1) | SLM:000063675 | no | yes |
| PC 16:0;0_17:1;0 | Phosphatidylcholine (16:0_17:1) | | no | yes |
| PC 16:1;0_17:0;0 | Phosphatidylcholine (16:1_17:0) | SLM:000063780 | no | yes |
| PC 15:0;0_18:2;0 | Phosphatidylcholine (15:0_18:2) | SLM:000063676 | no | yes |
| PC 16:0;0_18:0;0 | Phosphatidylcholine (16:0_18:0) | SLM:000063728 | no | yes |
| PC 16:0;0_18:1;0 | Phosphatidylcholine (16:0_18:1) | SLM:000063729 | yes | yes |
| PC 16:1;0_18:0;0 | Phosphatidylcholine (16:1_18:0) | SLM:000063781 | yes | yes |
| PC 16:0;0_18:2;0 | Phosphatidylcholine (16:0_18:2) | SLM:000063730 | yes | yes |
| PC 16:1;0_18:1;0 | Phosphatidylcholine (16:1_18:1) | SLM:000063782 | yes | yes |
| PC 16:0;0_18:3;0 | Phosphatidylcholine (16:0_18:3) | SLM:000063731 | yes | yes |
| PC 16:1;0_18:2;0 | Phosphatidylcholine (16:1_18:2) | SLM:000063783 | yes | yes |
| PC 14:0;0_20:3;0 | Phosphatidylcholine (14:0_20:3) | SLM:000063572 | no | yes |
| PC 14:0;0_20:4;0 | Phosphatidylcholine (14:0_20:4) | SLM:000063573 | no | yes |
| PC 16:0;0_19:1;0 | Phosphatidylcholine (16:0_19:1) | | no | yes |
| PC 17:0;0_18:1;0 | Phosphatidylcholine (17:0_18:1) | SLM:000063885 | no | yes |
| PC 17:1;0_18:0;0 | Phosphatidylcholine (17:1_18:0) | | no | yes |
| PC 17:0;0_18:2;0 | Phosphatidylcholine (17:0_18:2) | SLM:000063886 | no | yes |

| Feature Shorthand Notation | SwissLipids Name | SwissLipids ID | DBS | Plasma |
|---|---|---|---|---|
| PC 17:1;0_18:1;0 | Phosphatidylcholine (17:1_18:1) | | no | yes |
| PC 15:0;0_20:3;0 | Phosphatidylcholine (15:0_20:3) | SLM:000063683 | no | yes |
| PC 17:0;0_18:3;0 | Phosphatidylcholine (17:0_18:3) | SLM:000063887 | no | yes |
| PC 17:1;0_18:2;0 | Phosphatidylcholine (17:1_18:2) | | no | yes |
| PC 15:0;0_20:4;0 | Phosphatidylcholine (15:0_20:4) | SLM:000063684 | no | yes |
| PC 16:0;0_20:0;0 | Phosphatidylcholine (16:0_20:0) | SLM:000063734 | no | yes |
| PC 16:0;0_20:1;0 | Phosphatidylcholine (16:0_20:1) | SLM:000063735 | no | yes |
| PC 18:0;0_18:1;0 | Phosphatidylcholine (18:0_18:1) | SLM:000063935 | no | yes |
| PC 16:0;0_20:2;0 | Phosphatidylcholine (16:0_20:2) | SLM:000063736 | yes | yes |
| PC 18:0;0_18:2;0 | Phosphatidylcholine (18:0_18:2) | SLM:000063936 | yes | yes |
| PC 18:1;0_18:1;0 | Phosphatidylcholine (18:1/18:1) | SLM:000088473 | yes | yes |
| PC 16:0;0_20:3;0 | Phosphatidylcholine (16:0_20:3) | SLM:000063737 | yes | yes |
| PC 18:0;0_18:3;0 | Phosphatidylcholine (18:0_18:3) | SLM:000063937 | yes | yes |
| PC 18:1;0_18:2;0 | Phosphatidylcholine (18:1_18:2) | SLM:000063985 | yes | yes |
| PC 16:0;0_20:4;0 | Phosphatidylcholine (16:0_20:4) | SLM:000063738 | yes | yes |
| PC 18:1;0_18:3;0 | Phosphatidylcholine (18:1_18:3) | SLM:000063986 | yes | yes |
| PC 18:2;0_18:2;0 | Phosphatidylcholine (18:2/18:2) | SLM:000088539 | yes | yes |
| PC 16:1;0_20:3;0 | Phosphatidylcholine (16:1_20:3) | SLM:000063790 | no | yes |
| PC 16:0;0_20:5;0 | Phosphatidylcholine (16:0_20:5) | SLM:000063739 | yes | yes |
| PC 16:1;0_20:4;0 | Phosphatidylcholine (16:1_20:4) | SLM:000063791 | yes | yes |
| PC 18:2;0_18:3;0 | Phosphatidylcholine (18:2_18:3) | SLM:000064034 | no | yes |
| PC 18:2;0_19:0;0 | Phosphatidylcholine (18:2_19:0) | SLM:000064036 | no | yes |
| PC 17:0;0_20:3;0 | Phosphatidylcholine (17:0_20:3) | SLM:000063893 | no | yes |
| PC 17:0;0_20:4;0 | Phosphatidylcholine (17:0_20:4) | SLM:000063894 | no | yes |
| PC 17:0;0_20:5;0 | Phosphatidylcholine (17:0_20:5) | SLM:000063895 | no | yes |
| PC 17:0;0_20:6;0 | Phosphatidylcholine (17:0_20:6) | | no | yes |
| PC 18:0;0_20:2;0 | Phosphatidylcholine (18:0_20:2) | SLM:000063942 | no | yes |
| PC 18:1;0_20:1;0 | Phosphatidylcholine (18:1_20:1) | SLM:000063990 | no | yes |
| PC 18:2;0_20:0;0 | Phosphatidylcholine (18:2_20:0) | SLM:000064037 | no | yes |
| PC 18:0;0_20:3;0 | Phosphatidylcholine (18:0_20:3) | SLM:000063943 | yes | yes |
| PC 18:1;0_20:2;0 | Phosphatidylcholine (18:1_20:2) | SLM:000063991 | no | yes |
| PC 18:2;0_20:1;0 | Phosphatidylcholine (18:2_20:1) | SLM:000064038 | no | yes |
| PC 16:0;0_22:4;0 | Phosphatidylcholine (16:0_22:4) | SLM:000063745 | yes | yes |
| PC 18:0;0_20:4;0 | Phosphatidylcholine (18:0_20:4) | SLM:000063944 | yes | yes |
| PC 18:1;0_20:3;0 | Phosphatidylcholine (18:1_20:3) | SLM:000063992 | yes | yes |
| PC 18:2;0_20:2;0 | Phosphatidylcholine (18:2_20:2) | SLM:000064039 | no | yes |
| PC 16:0;0_22:5;0 | Phosphatidylcholine (16:0_22:5) | SLM:000063746 | yes | yes |
| PC 18:0;0_20:5;0 | Phosphatidylcholine (18:0_20:5) | SLM:000063945 | yes | yes |
| PC 18:1;0_20:4;0 | Phosphatidylcholine (18:1_20:4) | SLM:000063993 | yes | yes |
| PC 18:2;0_20:3;0 | Phosphatidylcholine (18:2_20:3) | SLM:000064040 | yes | yes |
| PC 16:0;0_22:6;0 | Phosphatidylcholine (16:0_22:6) | SLM:000063747 | yes | yes |
| PC 18:2;0_20:4;0 | Phosphatidylcholine (18:2_20:4) | SLM:000064041 | yes | yes |
| PC 18:1;0_20:5;0 | Phosphatidylcholine (18:1_20:5) | SLM:000063994 | no | yes |
| PC 17:0;0_22:4;0 | Phosphatidylcholine (17:0_22:4) | SLM:000063901 | no | yes |
| PC 17:0;0_22:5;0 | Phosphatidylcholine (17:0_22:5) | SLM:000063902 | no | yes |
| PC 17:0;0_22:6;0 | Phosphatidylcholine (17:0_22:6) | SLM:000063903 | no | yes |
| PC 18:0;0_22:4;0 | Phosphatidylcholine (18:0_22:4) | SLM:000063951 | no | yes |

| Feature Shorthand Notation | SwissLipids Name | SwissLipids ID | DBS | Plasma |
|---|---|---|---|---|
| PC 20:0;0_20:4;0 | Phosphatidylcholine (20:0_20:4) | SLM:000064223 | no | yes |
| PC 18:0;0_22:5;0 | Phosphatidylcholine (18:0_22:5) | SLM:000063952 | yes | yes |
| PC 20:1;0_20:4;0 | Phosphatidylcholine (20:1_20:4) | SLM:000064266 | no | yes |
| PC 18:0;0_22:6;0 | Phosphatidylcholine (18:0_22:6) | SLM:000063953 | yes | yes |
| PC 18:1;0_22:5;0 | Phosphatidylcholine (18:1_22:5) | SLM:000064001 | no | yes |
| PC 18:1;0_22:6;0 | Phosphatidylcholine (18:1_22:6) | SLM:000064002 | no | yes |
| PC 20:3;0_20:4;0 | Phosphatidylcholine (20:3_20:4) | SLM:000064349 | no | yes |
| PC O-16:0;0/16:0;0 | Phosphatidylcholine (O-16:0/16:0) | SLM:000092108 | no | yes |
| PC O-17:0;0/15:0;0 | Phosphatidylcholine (O-17:0/15:0) | SLM:000092172 | no | yes |
| PC O-18:0;0/14:0;0 | Phosphatidylcholine (O-18:0/14:0) | SLM:000092235 | no | yes |
| PC O-16:0;0/16:1;0 | Phosphatidylcholine (O-16:0/16:1) | SLM:000092109 | no | yes |
| PC O-16:1;0/16:0;0 | Phosphatidylcholine (O-16:1_16:0) | SLM:000065984 | no | yes |
| PC O-16:1;0/16:1;0 | Phosphatidylcholine (O-16:1_16:1) | SLM:000065985 | no | yes |
| PC O-16:2;0/16:0;0 | Phosphatidylcholine (O-16:2_16:0) | | no | yes |
| PC O-16:0;0/18:0;0 | Phosphatidylcholine (O-16:0/18:0) | SLM:000092112 | no | yes |
| PC O-17:0;0/17:0;0 | Phosphatidylcholine (O-17:0/17:0) | SLM:000092176 | no | yes |
| PC O-18:0;0/16:0;0 | Phosphatidylcholine (O-18:0/16:0) | SLM:000092238 | no | yes |
| PC O-16:0;0/18:1;0 | Phosphatidylcholine (O-16:0/18:1) | SLM:000092113 | yes | yes |
| PC O-16:1;0/18:0;0 | Phosphatidylcholine (O-16:1_18:0) | SLM:000065988 | yes | yes |
| PC O-17:0;0/17:1;0 | Phosphatidylcholine (O-17:0/17:1) | | yes | yes |
| PC O-17:1;0/17:0;0 | Phosphatidylcholine (O-17:1_17:0) | SLM:000066117 | yes | yes |
| PC O-18:0;0/16:1;0 | Phosphatidylcholine (O-18:0/16:1) | SLM:000092239 | yes | yes |
| PC O-18:1;0/16:0;0 | Phosphatidylcholine (O-18:1_16:0) | SLM:000066244 | yes | yes |
| PC O-16:0;0/18:2;0 | Phosphatidylcholine (O-16:0/18:2) | SLM:000092114 | yes | yes |
| PC O-16:1;0/18:1;0 | Phosphatidylcholine (O-16:1_18:1) | SLM:000065989 | yes | yes |
| PC O-16:2;0/18:0;0 | Phosphatidylcholine (O-16:2_18:0) | | yes | yes |
| PC O-18:2;0/16:0;0 | Phosphatidylcholine (O-18:2_16:0) | SLM:000066309 | yes | yes |
| PC O-17:2;0/17:0;0 | Phosphatidylcholine (O-17:2_17:0) | | no | yes |
| PC O-18:1;0/16:1;0 | Phosphatidylcholine (O-18:1_16:1) | SLM:000066245 | no | yes |
| PC O-16:1;0/18:2;0 | Phosphatidylcholine (O-16:1_18:2) | SLM:000065990 | yes | yes |
| PC O-16:2;0/18:1;0 | Phosphatidylcholine (O-16:2_18:1) | | yes | yes |
| PC O-16:0;0/18:3;0 | Phosphatidylcholine (O-16:0/18:3) | SLM:000092115 | no | yes |
| PC O-18:0;0/18:2;0 | Phosphatidylcholine (O-18:0/18:2) | SLM:000092244 | no | yes |
| PC O-18:1;0/18:1;0 | Phosphatidylcholine (O-18:1_18:1) | SLM:000066249 | no | yes |
| PC O-18:2;0/18:0;0 | Phosphatidylcholine (O-18:2_18:0) | SLM:000066313 | no | yes |
| PC O-16:0;0/20:3;0 | Phosphatidylcholine (O-16:0/20:3) | SLM:000092121 | yes | yes |
| PC O-18:1;0/18:2;0 | Phosphatidylcholine (O-18:1_18:2) | SLM:000066250 | yes | yes |
| PC O-18:2;0/18:1;0 | Phosphatidylcholine (O-18:2_18:1) | SLM:000066314 | yes | yes |
| PC O-18:0;0/18:3;0 | Phosphatidylcholine (O-18:0/18:3) | SLM:000092245 | no | yes |
| PC O-16:0;0/20:4;0 | Phosphatidylcholine (O-16:0/20:4) | SLM:000092122 | yes | yes |
| PC O-16:1;0/20:3;0 | Phosphatidylcholine (O-16:1_20:3) | SLM:000065997 | yes | yes |
| PC O-18:2;0/18:2;0 | Phosphatidylcholine (O-18:2_18:2) | SLM:000066315 | yes | yes |
| PC O-16:1;0/20:4;0 | Phosphatidylcholine (O-16:1_20:4) | SLM:000065998 | yes | yes |
| PC O-16:0;0/20:5;0 | Phosphatidylcholine (O-16:0/20:5) | SLM:000092123 | no | yes |
| PC O-16:0;0/22:4;0 | Phosphatidylcholine (O-16:0/22:4) | SLM:000092129 | yes | yes |
| PC O-18:0;0/20:4;0 | Phosphatidylcholine (O-18:0/20:4) | SLM:000092252 | yes | yes |
| PC O-18:1;0/20:3;0 | Phosphatidylcholine (O-18:1_20:3) | SLM:000066257 | yes | yes |

| **Feature Shorthand Notation** | **SwissLipids Name** | **SwissLipids ID** | **DBS** | **Plasma** |
| --- | --- | --- | --- | --- |
| PC O-16:0;0/22:5;0 | Phosphatidylcholine (O-16:0/22:5) | SLM:000092130 | yes | yes |
| PC O-16:1;0/22:4;0 | Phosphatidylcholine (O-16:1_22:4) | SLM:000066005 | yes | yes |
| PC O-18:1;0/20:4;0 | Phosphatidylcholine (O-18:1_20:4) | SLM:000066258 | yes | yes |
| PC O-18:0;0/20:5;0 | Phosphatidylcholine (O-18:0/20:5) | SLM:000092253 | no | yes |
| PC O-18:2;0/20:3;0 | Phosphatidylcholine (O-18:2_20:3) | SLM:000066322 | no | yes |
| PC O-16:1;0/22:5;0 | Phosphatidylcholine (O-16:1_22:5) | SLM:000066006 | yes | yes |
| PC O-18:2;0/20:4;0 | Phosphatidylcholine (O-18:2_20:4) | SLM:000066323 | yes | yes |
| PC O-16:0;0/22:6;0 | Phosphatidylcholine (O-16:0/22:6) | SLM:000092131 | no | yes |
| PC O-18:0;0/20:6;0 | Phosphatidylcholine (O-18:0/20:6) | | no | yes |
| PC O-18:0;0/22:5;0 | Phosphatidylcholine (O-18:0/22:5) | SLM:000092260 | no | yes |
| PC O-18:1;0/22:4;0 | Phosphatidylcholine (O-18:1_22:4) | SLM:000066265 | no | yes |
| PC O-18:0;0/22:6;0 | Phosphatidylcholine (O-18:0/22:6) | SLM:000092261 | no | yes |
| PC O-18:1;0/22:5;0 | Phosphatidylcholine (O-18:1_22:5) | SLM:000066266 | no | yes |
| PE 16:0;0_18:1;0 | Phosphatidylethanolamine (16:0_18:1) | SLM:000067693 | yes | yes |
| PE 16:1;0_18:0;0 | Phosphatidylethanolamine (16:1_18:0) | SLM:000067745 | yes | yes |
| PE 16:0;0_18:2;0 | Phosphatidylethanolamine (16:0_18:2) | SLM:000067694 | yes | yes |
| PE 16:1;0_18:1;0 | Phosphatidylethanolamine (16:1_18:1) | SLM:000067746 | yes | no |
| PE 16:0;0_20:1;0 | Phosphatidylethanolamine (16:0_20:1) | SLM:000067699 | yes | no |
| PE 18:0;0_18:1;0 | Phosphatidylethanolamine (18:0_18:1) | SLM:000067899 | yes | yes |
| PE 16:0;0_20:2;0 | Phosphatidylethanolamine (16:0_20:2) | SLM:000067700 | yes | no |
| PE 18:0;0_18:2;0 | Phosphatidylethanolamine (18:0_18:2) | SLM:000067900 | yes | yes |
| PE 18:1;0_18:1;0 | Phosphatidylethanolamine (18:1/18:1) | SLM:000094777 | yes | yes |
| PE 16:0;0_20:3;0 | Phosphatidylethanolamine (16:0_20:3) | SLM:000067701 | yes | yes |
| PE 18:0;0_18:3;0 | Phosphatidylethanolamine (18:0_18:3) | SLM:000067901 | yes | yes |
| PE 18:1;0_18:2;0 | Phosphatidylethanolamine (18:1_18:2) | SLM:000067949 | yes | yes |
| PE 16:0;0_20:4;0 | Phosphatidylethanolamine (16:0_20:4) | SLM:000067702 | yes | yes |
| PE 18:1;0_18:3;0 | Phosphatidylethanolamine (18:1_18:3) | SLM:000067950 | yes | no |
| PE 18:2;0_18:2;0 | Phosphatidylethanolamine (18:2/18:2) | SLM:000094843 | yes | yes |
| PE 18:0;0_20:2;0 | Phosphatidylethanolamine (18:0_20:2) | SLM:000067906 | yes | yes |
| PE 18:1;0_20:1;0 | Phosphatidylethanolamine (18:1_20:1) | SLM:000067954 | yes | no |
| PE 18:0;0_20:3;0 | Phosphatidylethanolamine (18:0_20:3) | SLM:000067907 | yes | yes |
| PE 18:1;0_20:2;0 | Phosphatidylethanolamine (18:1_20:2) | SLM:000067955 | yes | no |
| PE 16:0;0_22:4;0 | Phosphatidylethanolamine (16:0_22:4) | SLM:000067709 | yes | no |
| PE 18:0;0_20:4;0 | Phosphatidylethanolamine (18:0_20:4) | SLM:000067908 | yes | yes |
| PE 18:1;0_20:3;0 | Phosphatidylethanolamine (18:1_20:3) | SLM:000067956 | yes | yes |
| PE 16:0;0_22:5;0 | Phosphatidylethanolamine (16:0_22:5) | SLM:000067710 | yes | yes |
| PE 18:0;0_20:5;0 | Phosphatidylethanolamine (18:0_20:5) | SLM:000067909 | yes | yes |
| PE 18:1;0_20:4;0 | Phosphatidylethanolamine (18:1_20:4) | SLM:000067957 | yes | yes |
| PE 16:0;0_22:6;0 | Phosphatidylethanolamine (16:0_22:6) | SLM:000067711 | yes | yes |
| PE 16:1;0_22:5;0 | Phosphatidylethanolamine (16:1_22:5) | SLM:000067763 | yes | no |
| PE 18:1;0_20:5;0 | Phosphatidylethanolamine (18:1_20:5) | SLM:000067958 | yes | no |
| PE 18:2;0_20:4;0 | Phosphatidylethanolamine (18:2_20:4) | SLM:000068005 | yes | no |
| PE 18:0;0_22:4;0 | Phosphatidylethanolamine (18:0_22:4) | SLM:000067915 | yes | yes |
| PE 18:0;0_22:5;0 | Phosphatidylethanolamine (18:0_22:5) | SLM:000067916 | yes | yes |
| PE 18:1;0_22:4;0 | Phosphatidylethanolamine (18:1_22:4) | SLM:000067964 | yes | no |
| PE 20:1;0_20:4;0 | Phosphatidylethanolamine (20:1_20:4) | SLM:000068230 | yes | no |
| PE 18:0;0_22:6;0 | Phosphatidylethanolamine (18:0_22:6) | SLM:000067917 | yes | yes |

| Feature Shorthand Notation | SwissLipids Name | SwissLipids ID | DBS | Plasma |
| --- | --- | --- | --- | --- |
| PE 18:1;0_22:5;0 | Phosphatidylethanolamine (18:1_22:5) | SLM:000067965 | yes | no |
| PE 18:1;0_22:6;0 | Phosphatidylethanolamine (18:1_22:6) | SLM:000067966 | yes | no |
| PE O-16:0;0/18:2;0 | Phosphatidylethanolamine (O-16:0/18:2) | SLM:000098418 | yes | yes |
| PE O-16:1;0/18:1;0 | Phosphatidylethanolamine (O-16:1_18:1) | SLM:000069953 | yes | yes |
| PE O-16:2;0/18:0;0 | Phosphatidylethanolamine (O-16:2_18:0) | | yes | yes |
| PE O-18:1;0/16:1;0 | Phosphatidylethanolamine (O-18:1_16:1) | SLM:000070209 | yes | no |
| PE O-18:2;0/16:0;0 | Phosphatidylethanolamine (O-18:2_16:0) | SLM:000070273 | yes | yes |
| PE O-16:1;0/18:2;0 | Phosphatidylethanolamine (O-16:1_18:2) | SLM:000069954 | yes | yes |
| PE O-16:2;0/18:1;0 | Phosphatidylethanolamine (O-16:2_18:1) | | yes | no |
| PE O-18:0;0/18:1;0 | Phosphatidylethanolamine (O-18:0/18:1) | SLM:000098547 | yes | no |
| PE O-16:1;0/20:1;0 | Phosphatidylethanolamine (O-16:1_20:1) | SLM:000069959 | yes | no |
| PE O-18:0;0/18:2;0 | Phosphatidylethanolamine (O-18:0/18:2) | SLM:000098548 | yes | yes |
| PE O-18:1;0/18:1;0 | Phosphatidylethanolamine (O-18:1_18:1) | SLM:000070213 | yes | yes |
| PE O-18:2;0/18:0;0 | Phosphatidylethanolamine (O-18:2_18:0) | SLM:000070277 | yes | yes |
| PE O-18:1;0/18:2;0 | Phosphatidylethanolamine (O-18:1_18:2) | SLM:000070214 | yes | yes |
| PE O-18:2;0/18:1;0 | Phosphatidylethanolamine (O-18:2_18:1) | SLM:000070278 | yes | yes |
| PE O-16:0;0/20:4;0 | Phosphatidylethanolamine (O-16:0/20:4) | SLM:000098426 | yes | yes |
| PE O-16:1;0/20:3;0 | Phosphatidylethanolamine (O-16:1_20:3) | SLM:000069961 | yes | yes |
| PE O-18:2;0/18:2;0 | Phosphatidylethanolamine (O-18:2_18:2) | SLM:000070279 | yes | yes |
| PE O-16:1;0/20:4;0 | Phosphatidylethanolamine (O-16:1_20:4) | SLM:000069962 | yes | yes |
| PE O-16:1;0/20:5;0 | Phosphatidylethanolamine (O-16:1_20:5) | SLM:000069963 | yes | no |
| PE O-17:0;0/20:5;0 | Phosphatidylethanolamine (O-17:0/20:5) | SLM:000098492 | yes | no |
| PE O-17:1;0/20:4;0 | Phosphatidylethanolamine (O-17:1_20:4) | SLM:000070092 | yes | no |
| PE O-16:0;0/22:4;0 | Phosphatidylethanolamine (O-16:0/22:4) | SLM:000098433 | yes | no |
| PE O-18:0;0/20:4;0 | Phosphatidylethanolamine (O-18:0/20:4) | SLM:000098556 | yes | yes |
| PE O-18:1;0/20:3;0 | Phosphatidylethanolamine (O-18:1_20:3) | SLM:000070221 | yes | yes |
| PE O-16:0;0/22:5;0 | Phosphatidylethanolamine (O-16:0/22:5) | SLM:000098434 | yes | yes |
| PE O-16:1;0/22:4;0 | Phosphatidylethanolamine (O-16:1_22:4) | SLM:000069969 | yes | yes |
| PE O-18:0;0/20:5;0 | Phosphatidylethanolamine (O-18:0/20:5) | SLM:000098557 | yes | no |
| PE O-18:1;0/20:4;0 | Phosphatidylethanolamine (O-18:1_20:4) | SLM:000070222 | yes | yes |
| PE O-18:2;0/20:3;0 | Phosphatidylethanolamine (O-18:2_20:3) | SLM:000070286 | yes | yes |
| PE O-16:0;0/22:6;0 | Phosphatidylethanolamine (O-16:0/22:6) | SLM:000098435 | yes | no |
| PE O-16:1;0/22:5;0 | Phosphatidylethanolamine (O-16:1_22:5) | SLM:000069970 | yes | yes |
| PE O-18:1;0/20:5;0 | Phosphatidylethanolamine (O-18:1_20:5) | SLM:000070223 | yes | yes |
| PE O-18:2;0/20:4;0 | Phosphatidylethanolamine (O-18:2_20:4) | SLM:000070287 | yes | yes |
| PE O-16:1;0/22:6;0 | Phosphatidylethanolamine (O-16:1_22:6) | SLM:000069971 | yes | yes |
| PE O-18:2;0/20:5;0 | Phosphatidylethanolamine (O-18:2_20:5) | SLM:000070288 | yes | no |
| PE O-18:0;0/22:4;0 | Phosphatidylethanolamine (O-18:0/22:4) | SLM:000098563 | yes | no |
| PE O-18:0;0/22:5;0 | Phosphatidylethanolamine (O-18:0/22:5) | SLM:000098564 | yes | no |
| PE O-18:1;0/22:4;0 | Phosphatidylethanolamine (O-18:1_22:4) | SLM:000070229 | yes | yes |
| PE O-18:0;0/22:6;0 | Phosphatidylethanolamine (O-18:0/22:6) | SLM:000098565 | yes | no |
| PE O-18:1;0/22:5;0 | Phosphatidylethanolamine (O-18:1_22:5) | SLM:000070230 | yes | no |
| PE O-18:2;0/22:4;0 | Phosphatidylethanolamine (O-18:2_22:4) | SLM:000070294 | yes | no |
| PE O-18:1;0/22:6;0 | Phosphatidylethanolamine (O-18:1_22:6) | SLM:000070231 | yes | yes |
| PE O-18:2;0/22:5;0 | Phosphatidylethanolamine (O-18:2_22:5) | SLM:000070295 | yes | yes |
| PE O-18:2;0/22:6;0 | Phosphatidylethanolamine (O-18:2_22:6) | SLM:000070296 | yes | no |
| PI 16:0;0_18:1;0 | Phosphatidylinositol (16:0_18:1) | SLM:000073801 | yes | yes |

| Feature Shorthand Notation | SwissLipids Name | SwissLipids ID | DBS | Plasma |
| --- | --- | --- | --- | --- |
| PI 16:1;0_18:0;0 | Phosphatidylinositol (16:1_18:0) | SLM:000073853 | no | yes |
| PI 16:0;0_18:2;0 | Phosphatidylinositol (16:0_18:2) | SLM:000073802 | yes | yes |
| PI 18:0;0_18:1;0 | Phosphatidylinositol (18:0_18:1) | SLM:000074007 | yes | yes |
| PI 18:0;0_18:2;0 | Phosphatidylinositol (18:0_18:2) | SLM:000074008 | yes | yes |
| PI 18:1;0_18:1;0 | Phosphatidylinositol (18:1/18:1) | SLM:000105305 | yes | yes |
| PI 16:0;0_20:3;0 | Phosphatidylinositol (16:0_20:3) | SLM:000073809 | yes | yes |
| PI 18:1;0_18:2;0 | Phosphatidylinositol (18:1_18:2) | SLM:000074057 | yes | yes |
| PI 16:0;0_20:4;0 | Phosphatidylinositol (16:0_20:4) | SLM:000073810 | yes | yes |
| PI 18:2;0_18:2;0 | Phosphatidylinositol (18:2/18:2) | SLM:000105371 | yes | yes |
| PI 18:0;0_20:3;0 | Phosphatidylinositol (18:0_20:3) | SLM:000074015 | yes | yes |
| PI 18:0;0_20:4;0 | Phosphatidylinositol (18:0_20:4) | SLM:000074016 | yes | yes |
| PI 18:1;0_20:3;0 | Phosphatidylinositol (18:1_20:3) | SLM:000074064 | no | yes |
| PI 18:1;0_20:4;0 | Phosphatidylinositol (18:1_20:4) | SLM:000074065 | yes | yes |
| PI 18:0;0_22:4;0 | Phosphatidylinositol (18:0_22:4) | SLM:000074023 | yes | no |
| PI 18:0;0_22:5;0 | Phosphatidylinositol (18:0_22:5) | SLM:000074024 | yes | yes |
| PS 16:0;0_18:1;0 | Phosphatidylserine (16:0_18:1) | SLM:000077765 | yes | no |
| PS 16:1;0_18:0;0 | Phosphatidylserine (16:1_18:0) | SLM:000077817 | yes | no |
| PS 18:0;0_18:1;0 | Phosphatidylserine (18:0_18:1) | SLM:000077971 | yes | no |
| PS 18:0;0_18:2;0 | Phosphatidylserine (18:0_18:2) | SLM:000077972 | yes | no |
| PS 18:1;0_18:1;0 | Phosphatidylserine (18:1/18:1) | SLM:000111609 | yes | no |
| PS 18:1;0_18:2;0 | Phosphatidylserine (18:1_18:2) | SLM:000078021 | yes | no |
| PS 16:0;0_20:4;0 | Phosphatidylserine (16:0_20:4) | SLM:000077774 | yes | no |
| PS 18:2;0_18:2;0 | Phosphatidylserine (18:2/18:2) | SLM:000111675 | yes | no |
| PS 18:1;0_20:0;0 | Phosphatidylserine (18:1_20:0) | SLM:000078025 | yes | no |
| PS 18:0;0_20:3;0 | Phosphatidylserine (18:0_20:3) | SLM:000077979 | yes | no |
| PS 18:0;0_20:4;0 | Phosphatidylserine (18:0_20:4) | SLM:000077980 | yes | no |
| PS 18:0;0_20:5;0 | Phosphatidylserine (18:0_20:5) | SLM:000077981 | yes | no |
| PS 18:1;0_20:4;0 | Phosphatidylserine (18:1_20:4) | SLM:000078029 | yes | no |
| PS 18:2;0_20:4;0 | Phosphatidylserine (18:2_20:4) | SLM:000078077 | yes | no |
| PS 18:0;0_22:4;0 | Phosphatidylserine (18:0_22:4) | SLM:000077987 | yes | no |
| PS 20:0;0_20:4;0 | Phosphatidylserine (20:0_20:4) | SLM:000078259 | yes | no |
| PS 18:0;0_22:5;0 | Phosphatidylserine (18:0_22:5) | SLM:000077988 | yes | no |
| PS 18:1;0_22:4;0 | Phosphatidylserine (18:1_22:4) | SLM:000078036 | yes | no |
| PS 20:1;0_20:4;0 | Phosphatidylserine (20:1_20:4) | SLM:000078302 | yes | no |
| PS 18:0;0_22:6;0 | Phosphatidylserine (18:0_22:6) | SLM:000077989 | yes | no |
| PS 18:1;0_22:5;0 | Phosphatidylserine (18:1_22:5) | SLM:000078037 | yes | no |
| PS 20:2;0_20:4;0 | Phosphatidylserine (20:2_20:4) | SLM:000078344 | yes | no |
| PS 20:3;0_20:4;0 | Phosphatidylserine (20:3_20:4) | SLM:000078385 | yes | no |
| PS 20:4;0_20:4;0 | Phosphatidylserine (20:4/20:4) | SLM:000112203 | yes | no |
| SM 32:1;2 | Sphingomyelin (d32:1) | SLM:000390695 | yes | yes |
| SM 32:2;2 | Sphingomyelin (d32:2) | SLM:000390694 | no | yes |
| SM 34:0;2 | Sphingomyelin (d34:0) | SLM:000390716 | yes | yes |
| SM 34:1;2 | Sphingomyelin (d34:1) | SLM:000390714 | yes | yes |
| SM 34:1;3 | Sphingomyelin (t34:1) | SLM:000390728 | no | yes |
| SM 34:2;2 | Sphingomyelin (d34:2) | SLM:000390712 | yes | yes |
| SM 36:1;2 | Sphingomyelin (d36:1) | SLM:000390739 | yes | yes |
| SM 36:2;2 | Sphingomyelin (d36:2) | SLM:000390737 | yes | yes |

| Feature Shorthand Notation | SwissLipids Name | SwissLipids ID | DBS | Plasma |
| --- | --- | --- | --- | --- |
| SM 38:1;2 | Sphingomyelin (d38:1) | SLM:000390767 | yes | yes |
| SM 38:2;2 | Sphingomyelin (d38:2) | SLM:000390765 | yes | yes |
| SM 40:1;2 | Sphingomyelin (d40:1) | SLM:000390797 | yes | yes |
| SM 40:2;2 | Sphingomyelin (d40:2) | SLM:000390795 | yes | yes |
| SM 42:1;2 | Sphingomyelin (d42:1) | SLM:000390824 | yes | yes |
| SM 42:2;2 | Sphingomyelin (d42:2) | SLM:000390823 | yes | yes |
| SM 44:2;2 | Sphingomyelin (d44:2) | SLM:000390849 | yes | no |
| TAG 46:0;0 | Triacylglycerol (46:0) | SLM:000308243 | yes | yes |
| TAG 46:1;0 | Triacylglycerol (46:1) | SLM:000308244 | yes | yes |
| TAG 46:2;0 | Triacylglycerol (46:2) | SLM:000308245 | yes | yes |
| TAG 48:0;0 | Triacylglycerol (48:0) | SLM:000308257 | yes | yes |
| TAG 48:1;0 | Triacylglycerol (48:1) | SLM:000308258 | yes | yes |
| TAG 48:2;0 | Triacylglycerol (48:2) | SLM:000308259 | yes | yes |
| TAG 48:3;0 | Triacylglycerol (48:3) | SLM:000308260 | yes | yes |
| TAG 49:1;0 | Triacylglycerol (49:1) | SLM:000308267 | yes | yes |
| TAG 49:2;0 | Triacylglycerol (49:2) | SLM:000308268 | yes | yes |
| TAG 49:3;0 | Triacylglycerol (49:3) | SLM:000308269 | no | yes |
| TAG 50:1;0 | Triacylglycerol (50:1) | SLM:000308276 | yes | yes |
| TAG 50:2;0 | Triacylglycerol (50:2) | SLM:000308277 | yes | yes |
| TAG 50:3;0 | Triacylglycerol (50:3) | SLM:000308278 | yes | yes |
| TAG 50:4;0 | Triacylglycerol (50:4) | SLM:000308279 | yes | yes |
| TAG 50:5;0 | Triacylglycerol (50:5) | SLM:000308280 | no | yes |
| TAG 51:1;0 | Triacylglycerol (51:1) | SLM:000308286 | yes | yes |
| TAG 51:2;0 | Triacylglycerol (51:2) | SLM:000308287 | yes | yes |
| TAG 51:3;0 | Triacylglycerol (51:3) | SLM:000308288 | yes | yes |
| TAG 51:4;0 | Triacylglycerol (51:4) | SLM:000308289 | no | yes |
| TAG 52:2;0 | Triacylglycerol (52:2) | SLM:000308298 | yes | yes |
| TAG 52:3;0 | Triacylglycerol (52:3) | SLM:000308299 | yes | yes |
| TAG 52:4;0 | Triacylglycerol (52:4) | SLM:000308300 | yes | yes |
| TAG 52:5;0 | Triacylglycerol (52:5) | SLM:000308301 | yes | yes |
| TAG 52:6;0 | Triacylglycerol (52:6) | SLM:000308302 | yes | yes |
| TAG 53:2;0 | Triacylglycerol (53:2) | SLM:000308309 | yes | yes |
| TAG 53:3;0 | Triacylglycerol (53:3) | SLM:000308310 | yes | yes |
| TAG 53:4;0 | Triacylglycerol (53:4) | SLM:000308311 | yes | yes |
| TAG 53:5;0 | Triacylglycerol (53:5) | SLM:000308312 | no | yes |
| TAG 54:3;0 | Triacylglycerol (54:3) | SLM:000308323 | yes | yes |
| TAG 54:4;0 | Triacylglycerol (54:4) | SLM:000308324 | yes | yes |
| TAG 54:5;0 | Triacylglycerol (54:5) | SLM:000308325 | yes | yes |
| TAG 54:6;0 | Triacylglycerol (54:6) | SLM:000308326 | yes | yes |
| TAG 54:7;0 | Triacylglycerol (54:7) | SLM:000308327 | yes | yes |
| TAG 56:2;0 | Triacylglycerol (56:2) | SLM:000308348 | yes | no |
| TAG 56:3;0 | Triacylglycerol (56:3) | SLM:000308349 | yes | yes |
| TAG 56:4;0 | Triacylglycerol (56:4) | SLM:000308350 | yes | no |
| TAG 56:5;0 | Triacylglycerol (56:5) | SLM:000308351 | yes | yes |
| TAG 56:6;0 | Triacylglycerol (56:6) | SLM:000308352 | yes | yes |
| TAG 56:7;0 | Triacylglycerol (56:7) | SLM:000308353 | yes | yes |
| TAG 56:8;0 | Triacylglycerol (56:8) | SLM:000308354 | yes | yes |

| Feature Shorthand Notation | SwissLipids Name | SwissLipids ID | DBS | Plasma |
| --- | --- | --- | --- | --- |
| TAG 56:9;0 | Triacylglycerol (56:9) | SLM:000308355 | no | yes |
| TAG 58:7;0 | Triacylglycerol (58:7) | SLM:000308381 | yes | yes |
| TAG 58:8;0 | Triacylglycerol (58:8) | SLM:000308382 | yes | yes |
| TAG 58:9;0 | Triacylglycerol (58:9) | SLM:000308383 | no | yes |

**Table S3.** Correlations for individual lipid species between paired DBS and plasma samples

| Lipid Species | r-value | 95% CI |
| --- | --- | --- |
| CE 14:0;0 | 0.770657929 | [0.687, 0.834] |
| CE 15:0;0 | 0.445770447 | [0.273, 0.590] |
| CE 16:0;0 | 0.443492706 | [0.289, 0.575] |
| CE 16:1;0 | 0.718667717 | [0.621, 0.795] |
| CE 17:1;0 | 0.595934813 | [0.461, 0.704] |
| CE 18:0;0 | 0.588023616 | [0.459, 0.693] |
| CE 18:1;0 | 0.594083346 | [0.466, 0.698] |
| CE 18:2;0 | 0.295890990 | [0.125, 0.449] |
| CE 18:3;0 | 0.763050344 | [0.678, 0.828] |
| CE 20:3;0 | 0.669571772 | [0.559, 0.757] |
| CE 20:4;0 | 0.617601224 | [0.495, 0.716] |
| CE 20:5;0 | 0.853192875 | [0.796, 0.895] |
| CE 22:6;0 | 0.714913886 | [0.616, 0.792] |
| Cer 40:1;2 | 0.485981787 | [0.337, 0.611] |
| Cer 40:2;2 | 0.440195625 | [0.282, 0.575] |
| Cer 42:1;2 | 0.457865283 | [0.306, 0.587] |
| Cer 42:2;2 | 0.205744987 | [0.030, 0.369] |
| Chol | 0.476156370 | [0.327, 0.602] |
| DAG 16:0;0_18:1;0 | 0.619874657 | [0.496, 0.719] |
| DAG 16:0;0_18:2;0 | 0.160081824 | [-0.047, 0.354] |
| DAG 16:1;0_18:1;0 | 0.402305777 | [0.227, 0.552] |
| DAG 18:1;0_18:1;0 | 0.647943532 | [0.532, 0.740] |
| DAG 18:1;0_18:2;0 | 0.430146614 | [0.273, 0.565] |
| DAG 18:1;0_18:3;0 | 0.351388133 | [0.145, 0.528] |
| LPC 16:0;0 | 0.366352972 | [0.202, 0.510] |
| LPC 18:0;0 | 0.459605447 | [0.308, 0.589] |
| LPC 18:1;0 | 0.502453059 | [0.357, 0.624] |
| LPC 18:2;0 | 0.532155368 | [0.392, 0.648] |
| LPC 20:4;0 | 0.403378340 | [0.212, 0.565] |
| LPE 16:0;0 | 0.438057933 | [0.281, 0.572] |
| LPE 18:0;0 | -0.157398392 | [-0.356, 0.055] |
| LPE 18:1;0 | 0.369788468 | [0.204, 0.515] |
| LPE 20:4;0 | 0.292298403 | [0.121, 0.447] |
| LPE 22:6;0 | 0.410205847 | [0.242, 0.554] |
| PC 14:0;0_18:0;0 | -0.048603829 | [-0.243, 0.149] |
| PC 16:0;0_16:0;0 | -0.197355312 | [-0.362, -0.021] |
| PC 16:0;0_18:1;0 | -0.062936495 | [-0.237, 0.115] |
| PC 16:0;0_18:2;0 | 0.074501058 | [-0.104, 0.248] |
| PC 16:0;0_18:3;0 | 0.673276829 | [0.563, 0.760] |
| PC 16:0;0_20:2;0 | 0.045837341 | [-0.132, 0.221] |
| PC 16:0;0_20:3;0 | 0.477033274 | [0.328, 0.603] |
| PC 16:0;0_20:4;0 | 0.469585342 | [0.318, 0.598] |
| PC 16:0;0_20:5;0 | 0.623581122 | [0.502, 0.721] |
| PC 16:0;0_22:4;0 | -0.129966784 | [-0.301, 0.049] |

| **Lipid Species** | **r-value** | **95% CI** |
| --- | --- | --- |
| PC 16:0;0_22:5;0 | 0.271359081 | [0.095, 0.431] |
| PC 16:0;0_22:6;0 | 0.487724385 | [0.339, 0.612] |
| PC 16:1;0_18:0;0 | 0.199136000 | [0.023, 0.363] |
| PC 16:1;0_18:1;0 | 0.107785850 | [-0.071, 0.279] |
| PC 16:1;0_18:2;0 | 0.325092812 | [0.156, 0.475] |
| PC 16:1;0_20:4;0 | 0.083663739 | [-0.122, 0.283] |
| PC 18:0;0_18:2;0 | 0.311548786 | [0.142, 0.463] |
| PC 18:0;0_18:3;0 | 0.577876276 | [0.438, 0.690] |
| PC 18:0;0_20:3;0 | 0.578621855 | [0.421, 0.702] |
| PC 18:0;0_20:4;0 | 0.563983258 | [0.430, 0.674] |
| PC 18:0;0_20:5;0 | 0.027319022 | [-0.150, 0.203] |
| PC 18:0;0_22:5;0 | 0.391239699 | [0.210, 0.546] |
| PC 18:0;0_22:6;0 | 0.544476810 | [0.405, 0.659] |
| PC 18:1;0_18:1;0 | 0.268523119 | [0.096, 0.425] |
| PC 18:1;0_18:2;0 | 0.361098904 | [0.197, 0.506] |
| PC 18:1;0_18:3;0 | 0.415795477 | [0.237, 0.567] |
| PC 18:1;0_20:3;0 | 0.113969929 | [-0.064, 0.285] |
| PC 18:1;0_20:4;0 | 0.151954648 | [-0.026, 0.320] |
| PC 18:2;0_18:2;0 | 0.483140275 | [0.334, 0.609] |
| PC 18:2;0_20:3;0 | 0.016627715 | [-0.178, 0.210] |
| PC 18:2;0_20:4;0 | 0.329185475 | [0.161, 0.479] |
| PC O-16:0;0/18:1;0 | 0.415941960 | [0.258, 0.552] |
| PC O-16:0;0/18:2;0 | 0.730057654 | [0.635, 0.803] |
| PC O-16:0;0/20:3;0 | 0.731665975 | [0.615, 0.817] |
| PC O-16:0;0/20:4;0 | 0.716578231 | [0.618, 0.793] |
| PC O-16:0;0/22:4;0 | 0.330135342 | [0.155, 0.485] |
| PC O-16:0;0/22:5;0 | 0.301928702 | [0.129, 0.457] |
| PC O-16:1;0/18:0;0 | -0.234900456 | [-0.395, -0.060] |
| PC O-16:1;0/18:1;0 | 0.425444835 | [0.269, 0.560] |
| PC O-16:1;0/18:2;0 | 0.682374417 | [0.572, 0.768] |
| PC O-16:1;0/20:3;0 | 0.242458659 | [0.068, 0.402] |
| PC O-16:1;0/20:4;0 | 0.628571059 | [0.501, 0.729] |
| PC O-16:1;0/22:4;0 | 0.449094915 | [0.288, 0.585] |
| PC O-16:1;0/22:5;0 | 0.491218640 | [0.326, 0.627] |
| PC O-16:2;0/18:0;0 | 0.007690624 | [-0.170, 0.185] |
| PC O-16:2;0/18:1;0 | 0.030528958 | [-0.157, 0.216] |
| PC O-17:0;0/17:1;0 | 0.385944207 | [0.224, 0.527] |
| PC O-17:1;0/17:0;0 | -0.091164964 | [-0.283, 0.108] |
| PC O-18:0;0/16:1;0 | 0.343919611 | [0.160, 0.505] |
| PC O-18:0;0/20:4;0 | 0.440056954 | [0.284, 0.574] |
| PC O-18:1;0/16:0;0 | 0.295984552 | [0.126, 0.449] |
| PC O-18:1;0/18:2;0 | 0.697308863 | [0.570, 0.792] |
| PC O-18:1;0/20:3;0 | 0.553739388 | [0.410, 0.670] |
| PC O-18:1;0/20:4;0 | 0.560978956 | [0.426, 0.671] |
| PC O-18:2;0/16:0;0 | 0.220292116 | [0.044, 0.384] |
| PC O-18:2;0/18:1;0 | 0.482668701 | [0.302, 0.630] |
| PC O-18:2;0/18:2;0 | 0.519016778 | [0.374, 0.639] |

| **Lipid Species** | **r-value** | **95% CI** |
|---|---|---|
| PC O-18:2;0/20:4;0 | 0.429829943 | [0.259, 0.575] |
| PE 16:0;0_18:1;0 | 0.116571173 | [-0.062, 0.288] |
| PE 16:0;0_18:2;0 | 0.289084504 | [0.118, 0.443] |
| PE 16:0;0_20:3;0 | 0.141409400 | [-0.044, 0.318] |
| PE 16:0;0_20:4;0 | 0.236928303 | [0.063, 0.397] |
| PE 16:0;0_22:5;0 | 0.080661460 | [-0.111, 0.266] |
| PE 16:0;0_22:6;0 | 0.723320001 | [0.620, 0.802] |
| PE 16:1;0_18:0;0 | 0.112326905 | [-0.070, 0.287] |
| PE 18:0;0_18:1;0 | 0.315202163 | [0.146, 0.466] |
| PE 18:0;0_18:2;0 | 0.438059379 | [0.283, 0.571] |
| PE 18:0;0_18:3;0 | 0.391044329 | [0.218, 0.540] |
| PE 18:0;0_20:2;0 | 0.356288158 | [0.152, 0.531] |
| PE 18:0;0_20:3;0 | 0.272981993 | [0.101, 0.429] |
| PE 18:0;0_20:4;0 | 0.265200347 | [0.093, 0.422] |
| PE 18:0;0_20:5;0 | 0.617347277 | [0.482, 0.724] |
| PE 18:0;0_22:4;0 | 0.265429912 | [0.084, 0.430] |
| PE 18:0;0_22:5;0 | 0.151398499 | [-0.032, 0.325] |
| PE 18:0;0_22:6;0 | 0.567164993 | [0.420, 0.685] |
| PE 18:1;0_18:1;0 | 0.115808555 | [-0.063, 0.287] |
| PE 18:1;0_18:2;0 | 0.170646675 | [-0.007, 0.337] |
| PE 18:1;0_20:3;0 | 0.343429868 | [0.157, 0.507] |
| PE 18:1;0_20:4;0 | 0.199533947 | [0.023, 0.364] |
| PE 18:2;0_18:2;0 | 0.268800604 | [0.087, 0.433] |
| PE O-16:0;0/18:2;0 | 0.444878348 | [0.281, 0.584] |
| PE O-16:0;0/20:4;0 | 0.546881853 | [0.408, 0.661] |
| PE O-16:0;0/22:5;0 | 0.414162083 | [0.239, 0.563] |
| PE O-16:1;0/18:1;0 | 0.112994246 | [-0.071, 0.289] |
| PE O-16:1;0/18:2;0 | 0.751773579 | [0.662, 0.820] |
| PE O-16:1;0/20:3;0 | 0.476273914 | [0.319, 0.608] |
| PE O-16:1;0/20:4;0 | 0.450490273 | [0.297, 0.581] |
| PE O-16:1;0/22:4;0 | 0.270252387 | [0.098, 0.427] |
| PE O-16:1;0/22:5;0 | 0.425223590 | [0.268, 0.560] |
| PE O-16:1;0/22:6;0 | 0.405862744 | [0.237, 0.551] |
| PE O-16:2;0/18:0;0 | 0.582604283 | [0.443, 0.695] |
| PE O-18:0;0/18:2;0 | 0.456947547 | [0.302, 0.589] |
| PE O-18:0;0/20:4;0 | 0.323788919 | [0.153, 0.475] |
| PE O-18:1;0/18:1;0 | 0.260393760 | [0.085, 0.420] |
| PE O-18:1;0/18:2;0 | 0.759840785 | [0.673, 0.826] |
| PE O-18:1;0/20:3;0 | 0.418643854 | [0.252, 0.561] |
| PE O-18:1;0/20:4;0 | 0.321186417 | [0.153, 0.471] |
| PE O-18:1;0/20:5;0 | 0.643662727 | [0.519, 0.742] |
| PE O-18:1;0/22:4;0 | 0.295007212 | [0.123, 0.450] |
| PE O-18:1;0/22:6;0 | 0.388670927 | [0.218, 0.536] |
| PE O-18:2;0/16:0;0 | 0.255469426 | [0.077, 0.418] |
| PE O-18:2;0/18:0;0 | 0.071239776 | [-0.139, 0.275] |
| PE O-18:2;0/18:1;0 | 0.265831374 | [0.093, 0.423] |
| PE O-18:2;0/18:2;0 | 0.694024357 | [0.589, 0.776] |

| **Lipid Species** | **r-value** | **95% CI** |
| --- | --- | --- |
| PE O-18:2;0/20:3;0 | 0.371492927 | [0.168, 0.545] |
| PE O-18:2;0/20:4;0 | 0.448695001 | [0.295, 0.580] |
| PE O-18:2;0/22:5;0 | 0.230512043 | [0.029, 0.414] |
| PI 16:0;0_18:1;0 | 0.172477444 | [-0.012, 0.345] |
| PI 16:0;0_18:2;0 | 0.506749301 | [0.355, 0.632] |
| PI 16:0;0_20:3;0 | 0.605179036 | [0.473, 0.710] |
| PI 16:0;0_20:4;0 | 0.555326393 | [0.420, 0.667] |
| PI 18:0;0_18:1;0 | 0.620493664 | [0.498, 0.719] |
| PI 18:0;0_18:2;0 | 0.665429169 | [0.554, 0.754] |
| PI 18:0;0_20:3;0 | 0.567823106 | [0.434, 0.677] |
| PI 18:0;0_20:4;0 | 0.272493080 | [0.100, 0.429] |
| PI 18:0;0_22:5;0 | 0.368316678 | [0.175, 0.535] |
| PI 18:1;0_18:1;0 | 0.578024906 | [0.447, 0.685] |
| PI 18:1;0_18:2;0 | 0.674986120 | [0.564, 0.762] |
| PI 18:1;0_20:4;0 | 0.551333796 | [0.414, 0.664] |
| PI 18:2;0_18:2;0 | 0.548685254 | [0.405, 0.666] |
| SM 32:1;2 | 0.246082018 | [0.072, 0.405] |
| SM 34:0;2 | 0.229103842 | [0.054, 0.390] |
| SM 34:1;2 | 0.161084461 | [-0.016, 0.329] |
| SM 34:2;2 | 0.368094193 | [0.204, 0.512] |
| SM 36:1;2 | 0.458189249 | [0.306, 0.588] |
| SM 36:2;2 | 0.679882862 | [0.548, 0.779] |
| SM 38:1;2 | 0.281638368 | [0.110, 0.437] |
| SM 38:2;2 | 0.526279641 | [0.355, 0.663] |
| SM 40:1;2 | 0.221646305 | [0.046, 0.384] |
| SM 40:2;2 | 0.330436162 | [0.163, 0.479] |
| SM 42:1;2 | 0.242837713 | [0.069, 0.403] |
| SM 42:2;2 | 0.243847422 | [0.070, 0.403] |
| TAG 46:0;0 | 0.888541058 | [0.833, 0.926] |
| TAG 46:1;0 | 0.912919114 | [0.876, 0.939] |
| TAG 46:2;0 | 0.854664209 | [0.794, 0.899] |
| TAG 48:0;0 | 0.939856453 | [0.913, 0.959] |
| TAG 48:1;0 | 0.951034398 | [0.931, 0.966] |
| TAG 48:2;0 | 0.928879243 | [0.900, 0.950] |
| TAG 48:3;0 | 0.907135469 | [0.869, 0.935] |
| TAG 49:1;0 | 0.775455411 | [0.691, 0.839] |
| TAG 49:2;0 | 0.559269168 | [0.414, 0.677] |
| TAG 50:1;0 | 0.962457800 | [0.947, 0.974] |
| TAG 50:2;0 | 0.930416755 | [0.902, 0.951] |
| TAG 50:3;0 | 0.892951037 | [0.850, 0.924] |
| TAG 50:4;0 | 0.894828478 | [0.853, 0.925] |
| TAG 51:1;0 | 0.912814659 | [0.870, 0.942] |
| TAG 51:2;0 | 0.884692999 | [0.839, 0.918] |
| TAG 51:3;0 | 0.805489372 | [0.733, 0.860] |
| TAG 52:2;0 | 0.921280719 | [0.889, 0.944] |
| TAG 52:3;0 | 0.851407840 | [0.794, 0.894] |
| TAG 52:4;0 | 0.670595483 | [0.560, 0.758] |

| **Lipid Species** | **r-value** | **95% CI** |
| --- | --- | --- |
| TAG 52:5;0 | 0.892991868 | [0.850, 0.924] |
| TAG 52:6;0 | 0.906982155 | [0.866, 0.936] |
| TAG 53:2;0 | 0.858353554 | [0.803, 0.899] |
| TAG 53:3;0 | 0.841713504 | [0.781, 0.887] |
| TAG 53:4;0 | 0.855546080 | [0.795, 0.899] |
| TAG 54:3;0 | 0.816563194 | [0.748, 0.868] |
| TAG 54:4;0 | 0.491643783 | [0.345, 0.615] |
| TAG 54:5;0 | 0.209773558 | [0.034, 0.373] |
| TAG 54:6;0 | 0.124759340 | [-0.054, 0.296] |
| TAG 54:7;0 | 0.875294247 | [0.825, 0.912] |
| TAG 56:3;0 | 0.674452394 | [0.554, 0.767] |
| TAG 56:5;0 | 0.786728948 | [0.702, 0.849] |
| TAG 56:6;0 | 0.818740547 | [0.750, 0.870] |
| TAG 56:7;0 | 0.861985688 | [0.808, 0.902] |
| TAG 56:8;0 | 0.876786561 | [0.826, 0.913] |
| TAG 58:7;0 | 0.820927102 | [0.734, 0.882] |
| TAG 58:8;0 | 0.839810249 | [0.772, 0.888] |

Pearson correlation coefficients (r) with 95% CI are shown.

**Table S4**. Eating timing, food composition, and physical activity during study periods.

| | **Baseline** | **eTRE** | **lTRE** |
|---|---|---|---|
| Eating window duration | 11:48 (10:50 – 13:15) | 07:10 (6:53 – 7:30) | 07:07 (6:43 - 7:30) |
| Daily energy intake (kcal) | 2011 (303) | 1835 (262) * | 1916 (383) |
| Protein (EN%) | 15.45 (1.98) | 15.06 (1.90) | 15.44 (2.07) |
| Carbohydrates (EN%) | 42.86 (39.26 – 46.15) | 43.83 (41.33 – 46.20) | 43.33 (40.08 – 45.61) |
| Fat (EN%) | 39.75 (36.38 – 42.00) | 39.39 (36.41 – 42.71) | 39.39 (37.66 – 42.89) |
| Physical activity (MET) | 1.59 (0.15) | 1.56 (0.14) | 1.57 (0.12) |

Abbreviations: kcal, kilo calories; EN%, energy percent; MET, metabolic equivalent of task. For parameters with normal distribution mean (SD) are reported, for parameters with non-normal distribution median ($25^{th}$ IQR - $75^{th}$ IQR) are reported. * $p<0.001$ in a paired T-test.

**Table S5.** Changes of the body weight, body composition, and blood lipids within eTRE and lTRE interventions.

| Characteristics | Before eTRE, mean (SD) | After eTRE, mean (SD) | Change eTRE after – before (95% CI) | P[a)] | Before lTRE, mean (SD) | After lTRE mean (SD) | Change lTRE After – before (95% CI) | P[a)] | Difference between lTRE vs. eTRE (95% CI)[a] | P[a)] |
|---|---|---|---|---|---|---|---|---|---|---|
| BMI ($kg/m^2$) | 30.4 (2.9) | 30.0 (2.8) | -0.45 (-0.56 to -0.33) | $\mathbf{5.4x10^{-9}}$ | 30.3 (2.8) | 30.2 (2.9) | -0.12 (-0.21 to -0.03) | **0.01** | 0.33 (0.21 to 0.44) | $\mathbf{2.3x10^{-6}}$ |
| Weight (kg) | 82.3 (8.4) | 81.3 (8.0) | -1.08 (-1.40 to -0.77) | $\mathbf{9.1x10^{-8}}$ | 82.0 (8.1) | 81.5 (8.1) | -0.44 (-0.74 to -0.13) | **0.01** | 0.65 (0.27 to 1.03) | **0.002** |
| Fat mass (kg) | 34.6 (5.5) | 34.0 (5.8) | -0.61 (-1.01 to -0.22) | **0.002** | 34.1 (5.6) | 34.1 (5.5) | 0.02 (-0.36 to 0.39) | 0.92 | 0.65 (0.19 to 1.11) | **0.007** |
| Lean mass (kg) | 47.9 (4.5) | 47.4 (3.8) | -0.57 (-1.11 to -0.04) | **0.04** | 47.8 (4.3) | 47.5 (4.3) | -0.28 (-0.78 to 0.23) | 0.27 | 0.25 (-0.31 to 0.81) | 0.37 |
| Waist circumference (cm) | 99.1 (9.5) | 98.8 (8.2) | -0.36 (-1.65 to 0.92) | 0.57 | 98.9 (8.2) | 99.3 (8.3) | 0.48 (-0.97 to 1.92) | 0.51 | 0.84 (-1.21 to 2.89) | 0.41 |
| Total cholesterol, mmol/L | 5.54 (0.92) | 5.42 (0.83) | -0.12 (-0.32 to 0.08) | 0.24 | 5.73 (1.05) | 5.62 (0.92) | -0.12 (-0.30 to 0.06) | 0.19 | 0.001 (-0.28 to 0.28) | 0.94 |
| HDL cholesterol, mmol/L | 1.56 (0.38) | 1.46 (0.33) | -0.10 (-0.14 to -0.06) | $\mathbf{6.0x10^{-5}}$ | 1.57 (0.37) | 1.50 (0.38) | -0.07 (-0.11 to -0.03) | **0.003** | 0.03 (-0.04 to 0.09) | 0.45 |
| LDL cholesterol, mmol/L | 3.71 (1.12) | 3.92 (1.12) | 0.21 (-0.15 to 0.57) | 0.24 | 3.87 (1.26) | 4.09 (1.18) | 0.22 (-0.10 to 0.55) | 0.17 | 0.01 (-0.54 to 0.56) | 0.96 |
| Triglycerides, mmol/L | 1.29 (0.53) | 1.36 (0.58) | 0.06 (-0.08 to 0.21) | 0.27 | 1.36 (0.61) | 1.35 (0.70) | -0.01 (-0.15 to 0.13) | 0.56 | -0.07 (-0.22 to 0.08) | 0.34 |

Data are shown as mean (SD) or mean (95% CI).

[a)] Comparison by paired Student's t-test for parameters with normal distribution or Wilcoxon signed-rank test for parameters with non-normal distribution.

**Table S6.** Lipid species showing alterations in DBS within or between eTRE and lTRE interventions.

| Lipid species | Before eTRE | After eTRE | Change eTRE after – before (95% CI) | P[a)] | P BH[b)] | Before lTRE | After lTRE | Change lTRE After – before (95% CI) | P[a)] | P BH[b)] | Difference between lTRE vs. eTRE (95% CI) | P[a)] | P BH[b)] |
|---|---|---|---|---|---|---|---|---|---|---|---|---|---|
| CE 18:3;0 | 0.86 | 0.71 | -0.15 (-0.23 to -0.067) | 0.00098 | 0.054 | 0.88 | 0.82 | -0.063 (-0.14 to 0.018) | 0.26000 | 0.91 | 0.084 (-0.05 to 0.22) | 0.2500 | 0.87 |
| PE 18:0;0_18:2;0 | 0.12 | 0.11 | -0.013 (-0.019 to -0.0057) | 0.00120 | 0.054 | 0.12 | 0.12 | -0.0031 (-0.012 to 0.0055) | 0.52000 | 0.94 | 0.0095 (-0.0025 to 0.021) | 0.2600 | 0.87 |
| PE O-16:1;0/20:5;0 | 0.038 | 0.032 | -0.0062 (-0.01 to -0.0024) | 0.00061 | 0.054 | 0.035 | 0.037 | 0.0014 (-0.003 to 0.0059) | 0.97000 | 1.00 | 0.007 (0.0012 to 0.013) | 0.0260 | 0.51 |
| PE O-18:1;0/18:2;0 | 0.037 | 0.032 | -0.0053 (-0.0081 to -0.0025) | 0.00029 | 0.054 | 0.035 | 0.034 | -0.00098 (-0.0041 to 0.0021) | 0.43000 | 0.94 | 0.0043 (-0.00045 to 0.0091) | 0.2000 | 0.85 |
| PI 18:1;0_18:1;0 | 0.014 | 0.012 | -0.0019 (-0.0031 to -0.00073) | 0.00098 | 0.054 | 0.013 | 0.013 | 0.00023 (-6e-04 to 0.0011) | 0.56000 | 0.96 | 0.0021 (0.00069 to 0.0036) | 0.0071 | 0.51 |
| SM 36:2;2 | 0.14 | 0.15 | 0.016 (0.0056 to 0.026) | 0.00110 | 0.054 | 0.14 | 0.14 | 0.00093 (-0.0094 to 0.011) | 0.70000 | 1.00 | -0.015 (-0.031 to 0.0017) | 0.0980 | 0.82 |
| PE 18:0;0_18:3;0 | 0.0068 | 0.0056 | -0.0017 (-0.0026 to -0.00072) | 0.00170 | 0.060 | 0.0064 | 0.0066 | 1e-04 (-0.00083 to 0.001) | 0.82000 | 1.00 | 0.002 (0.00031 to 0.0036) | 0.0110 | 0.51 |
| PI 16:0;0_20:3;0 | 0.0075 | 0.0066 | -0.0011 (-0.0017 to -0.00044) | 0.00170 | 0.060 | 0.0074 | 0.0072 | -0.00032 (-0.0011 to 0.00049) | 0.47000 | 0.94 | 0.00088 (-1e-04 to 0.0019) | 0.1200 | 0.82 |
| PE 18:0;0_20:2;0 | 0.025 | 0.022 | -0.0043 (-0.0072 to -0.0015) | 0.00200 | 0.061 | 0.027 | 0.023 | -0.0043 (-0.0088 to 0.00029) | 0.14000 | 0.79 | -0.0016 (-0.0083 to 0.005) | 0.9300 | 1.00 |
| TAG 56:5;0 | 0.046 | 0.053 | 0.0078 (0.003 to 0.013) | 0.00220 | 0.061 | 0.047 | 0.045 | -0.0014 (-0.0067 to 0.0038) | 0.71000 | 1.00 | -0.0093 (-0.016 to -0.0024) | 0.0087 | 0.51 |
| PE 16:0;0_20:2;0 | 0.044 | 0.038 | -0.0055 (-0.0087 to -0.0022) | 0.00280 | 0.069 | 0.044 | 0.042 | -0.0013 (-0.0054 to 0.0028) | 0.66000 | 0.99 | 0.0043 (-0.0018 to 0.01) | 0.2600 | 0.87 |
| PE O-16:1;0/20:3;0 | 0.015 | 0.013 | -0.0018 (-0.0029 to -0.00071) | 0.00300 | 0.069 | 0.015 | 0.015 | 6.5e-05 (-0.0014 to 0.0015) | 0.73000 | 1.00 | 0.0019 (0.00015 to 0.0037) | 0.0560 | 0.68 |
| LPC 18:0;0 | 0.25 | 0.22 | -0.029 (-0.047 to -0.011) | 0.00340 | 0.072 | 0.25 | 0.25 | 0.0023 (-0.021 to 0.026) | 0.41000 | 0.94 | 0.031 (0.0048 to 0.058) | 0.0220 | 0.51 |
| PC 18:0;0_18:3;0 | 0.048 | 0.038 | -0.0098 (-0.019 to -0.00093) | 0.00410 | 0.077 | 0.043 | 0.04 | -0.0033 (-0.01 to 0.0037) | 0.18000 | 0.83 | 0.007 (-0.0073 to 0.021) | 0.0170 | 0.51 |
| PI 18:0;0_20:3;0 | 0.035 | 0.032 | -0.0029 (-0.0048 to -0.00096) | 0.00390 | 0.077 | 0.036 | 0.033 | -0.0023 (-0.004 to -6e-04) | 0.01000 | 0.48 | 0.00056 (-0.0018 to 0.0029) | 0.7200 | 1.00 |
| PE O-17:0;0/20:5;0 | 0.0085 | 0.0075 | -0.00094 (-0.0017 to -0.00018) | 0.00510 | 0.089 | 0.0084 | 0.0087 | 0.00027 (-8e-04 to 0.0013) | 0.83000 | 1.00 | 0.00067 (-0.00071 to 0.002) | 0.3100 | 0.87 |
| PI 16:0;0_20:4;0 | 0.043 | 0.039 | -0.004 (-0.0069 to -0.0011) | 0.00810 | 0.130 | 0.041 | 0.042 | 6e-04 (-0.002 to 0.0032) | 0.66000 | 0.99 | 0.0046 (0.00035 to 0.0088) | 0.0220 | 0.51 |
| CE 20:4;0 | 3.1 | 3.4 | 0.3 (0.088 to 0.51) | 0.01500 | 0.140 | 3.2 | 3.5 | 0.28 (0.083 to 0.49) | 0.00710 | 0.48 | -0.017 (-0.33 to 0.3) | 0.7800 | 1.00 |
| PC 16:0;0_18:3;0 | 0.1 | 0.078 | -0.025 (-0.048 to -0.00085) | 0.00910 | 0.140 | 0.089 | 0.091 | 0.0018 (-0.015 to 0.019) | 0.49000 | 0.94 | 0.026 (-0.011 to 0.064) | 0.0660 | 0.74 |
| PS 18:1;0_18:2;0 | 0.023 | 0.024 | -0.00044 (-0.0032 to 0.0023) | 0.70000 | 0.880 | 0.022 | 0.026 | 0.0033 (0.0014 to 0.0052) | 0.00055 | 0.15 | 0.0047 (0.0015 to 0.0079) | 0.0230 | 0.51 |
| LPE O-16:1;0 | 0.011 | 0.011 | -0.00052 (-0.0016 to 0.00053) | 0.29000 | 0.630 | 0.01 | 0.011 | 0.0016 (0.00047 to 0.0028) | 0.00960 | 0.48 | 0.0022 (-4.6e-05 to 0.0045) | 0.0960 | 0.82 |
| PE 18:1;0_20:1;0 | 0.018 | 0.017 | -0.00081 (-0.0059 to 0.0043) | 0.41000 | 0.710 | 0.022 | 0.018 | -0.0045 (-0.0093 to 0.00031) | 0.00390 | 0.48 | -0.0037 (-0.01 to 0.003) | 0.2800 | 0.87 |

Lipid levels were analyzed as molar percentage (mol%). Data are shown as mean or mean (95% CI).

a) P-values without correction for multiple testing. Only lipids with $P<0.01$ are included in the table.

b) P-values with correction for multiple testing.

**Table S7.** Lipid species showing alterations in plasma within or between eTRE and lTRE interventions

| Lipid species | Before eTRE | After eTRE | Change eTRE after – before (95% CI) | P[a)] | P BH[b)] | Before lTRE | After lTRE | Change lTRE After – before (95% CI) | P[a)] | P BH[b)] | Difference between lTRE vs. eTRE (95% CI) | P[a)] | P BH[b)] |
|---|---|---|---|---|---|---|---|---|---|---|---|---|---|
| PC 16:0;0_22:6;0 | 0.62 | 0.73 | 0.11 (0.064 to 0.16) | 0.0000028 | 0.00028 | 0.61 | 0.67 | 0.056 (-0.0094 to 0.12) | 0.09000 | 0.560 | -0.053 (-0.14 to 0.037) | 0.32000 | 0.70 |
| PC 18:0;0_18:2;0 | 2.3 | 2 | -0.28 (-0.37 to -0.18) | 0.0000012 | 0.00028 | 2.2 | 2.2 | -0.077 (-0.2 to 0.044) | 0.29000 | 0.800 | 0.2 (0.052 to 0.34) | 0.01100 | 0.34 |
| PI 18:0;0_20:4;0 | 0.22 | 0.24 | 0.022 (0.015 to 0.029) | 0.0000020 | 0.00028 | 0.22 | 0.23 | 0.011 (-0.0011 to 0.023) | 0.04600 | 0.470 | -0.01 (-0.024 to 0.0033) | 0.19000 | 0.60 |
| PC 18:0;0_20:3;0 | 0.34 | 0.29 | -0.057 (-0.078 to -0.035) | 0.0000110 | 0.00072 | 0.34 | 0.31 | -0.028 (-0.048 to -0.0085) | 0.01100 | 0.320 | 0.027 (-0.008 to 0.061) | 0.22000 | 0.61 |
| PC 18:2;0_20:3;0 | 0.039 | 0.031 | -0.0082 (-0.011 to -0.0051) | 0.0000120 | 0.00072 | 0.037 | 0.034 | -0.003 (-0.0064 to 0.00046) | 0.12000 | 0.580 | 0.0054 (0.00058 to 0.01) | 0.06200 | 0.49 |
| PC 16:0;0_20:4;0 | 1.6 | 1.8 | 0.22 (0.13 to 0.31) | 0.0000350 | 0.00170 | 1.6 | 1.7 | 0.14 (0.038 to 0.24) | 0.00410 | 0.160 | -0.075 (-0.21 to 0.062) | 0.34000 | 0.72 |
| LPE 18:1;0 | 0.0073 | 0.0054 | -0.0016 (-0.0025 to -0.00064) | 0.0001100 | 0.00410 | 0.0066 | 0.007 | 0.00028 (-0.00064 to 0.0012) | 0.67000 | 0.960 | 0.0019 (0.00075 to 0.003) | 0.00110 | 0.17 |
| PE O-18:1;0/20:5;0 | 0.007 | 0.0053 | -0.0018 (-0.0026 to -0.00091) | 0.0001100 | 0.00410 | 0.0066 | 0.0076 | 0.0011 (-7e-04 to 0.0029) | 0.46000 | 0.880 | 0.0031 (0.00077 to 0.0055) | 0.00930 | 0.34 |
| PC 18:0;0_18:1;0 | 0.39 | 0.33 | -0.06 (-0.09 to -0.029) | 0.0001700 | 0.00420 | 0.38 | 0.37 | -0.0086 (-0.044 to 0.027) | 0.34000 | 0.810 | 0.051 (-0.0038 to 0.11) | 0.08000 | 0.50 |
| PC 18:0;0_20:2;0 | 0.025 | 0.021 | -0.0041 (-0.0059 to -0.0024) | 0.0001600 | 0.00420 | 0.026 | 0.024 | -0.0024 (-0.0049 to 3.7e-05) | 0.02700 | 0.370 | 0.0019 (-0.0016 to 0.0053) | 0.37000 | 0.73 |
| PC 18:1;0_20:2;0 | 0.015 | 0.013 | -0.0019 (-0.0029 to -0.00088) | 0.0001500 | 0.00420 | 0.014 | 0.014 | -0.00079 (-0.0023 to 0.00074) | 0.31000 | 0.800 | 0.0011 (-0.0011 to 0.0033) | 0.39000 | 0.75 |
| PC 18:2;0_18:2;0 | 0.28 | 0.23 | -0.055 (-0.085 to -0.025) | 0.0001500 | 0.00420 | 0.28 | 0.27 | -0.013 (-0.046 to 0.019) | 0.28000 | 0.790 | 0.041 (0.0033 to 0.08) | 0.04500 | 0.49 |
| PE 16:0;0_20:4;0 | 0.031 | 0.035 | 0.0037 (0.0019 to 0.0056) | 0.0002800 | 0.00650 | 0.032 | 0.033 | 0.0011 (-0.0015 to 0.0037) | 0.48000 | 0.890 | -0.0025 (-0.0058 to 0.00087) | 0.14000 | 0.54 |
| LPE 20:2;0 | 0.0054 | 0.0041 | -0.0011 (-0.0017 to -0.00038) | 0.0003400 | 0.00690 | 0.0047 | 0.0051 | 0.00036 (-4e-04 to 0.0011) | 0.72000 | 0.970 | 0.0013 (0.00049 to 0.0021) | 0.00500 | 0.34 |
| PE O-18:1;0/18:2;0 | 0.025 | 0.021 | -0.004 (-0.0064 to -0.0016) | 0.0003400 | 0.00690 | 0.024 | 0.022 | -0.0015 (-0.0037 to 0.00078) | 0.27000 | 0.780 | 0.0026 (-0.0011 to 0.0064) | 0.18000 | 0.60 |
| PC 18:0;0_22:5;0 | 0.07 | 0.061 | -0.0096 (-0.014 to -0.0048) | 0.0004200 | 0.00740 | 0.07 | 0.066 | -0.0045 (-0.0081 to -0.00083) | 0.02000 | 0.350 | 0.005 (-0.0019 to 0.012) | 0.17000 | 0.58 |
| SM 36:2;2 | 0.1 | 0.12 | 0.014 (0.0068 to 0.02) | 0.0004200 | 0.00740 | 0.1 | 0.11 | 0.0054 (-0.00087 to 0.012) | 0.09000 | 0.560 | -0.0079 (-0.017 to 0.00074) | 0.07700 | 0.50 |
| PE 18:0;0_20:2;0 | 0.034 | 0.029 | -0.0053 (-0.008 to -0.0025) | 0.0005000 | 0.00840 | 0.031 | 0.031 | -0.00082 (-0.0047 to 0.003) | 0.64000 | 0.960 | 0.0032 (-0.0028 to 0.0091) | 0.22000 | 0.61 |
| SM 36:1;2 | 0.22 | 0.24 | 0.023 (0.011 to 0.036) | 0.0006700 | 0.01100 | 0.22 | 0.23 | 0.007 (-0.0045 to 0.018) | 0.53000 | 0.920 | -0.016 (-0.03 to -0.0021) | 0.02200 | 0.42 |
| PE 16:0;0_22:6;0 | 0.048 | 0.055 | 0.0071 (0.0033 to 0.011) | 0.0008300 | 0.01200 | 0.052 | 0.048 | 0.00055 (-0.0062 to 0.0073) | 0.50000 | 0.920 | -0.0062 (-0.014 to 0.0014) | 0.19000 | 0.60 |
| PE 18:0;0_18:3;0 | 0.0029 | 0.0022 | -0.00064 (-0.001 to -0.00023) | 0.0008900 | 0.01300 | 0.0029 | 0.0027 | -0.00028 (-0.00091 to 0.00035) | 0.11000 | 0.580 | 0.00036 (-0.00058 to 0.0013) | 0.63000 | 0.91 |
| PC 16:0;0_18:3;0 | 0.11 | 0.077 | -0.03 (-0.052 to -0.0072) | 0.0011000 | 0.01400 | 0.093 | 0.092 | -0.00057 (-0.015 to 0.014) | 0.46000 | 0.880 | 0.028 (-0.0052 to 0.062) | 0.23000 | 0.61 |

| Lipid species | Before eTRE | After eTRE | Change eTRE after – before (95% CI) | P[a)] | P BH[b)] | Before lTRE | After lTRE | Change lTRE After – before (95% CI) | P[a)] | P BH[b)] | Difference between lTRE vs. eTRE (95% CI) | P[a)] | P BH[b)] |
| --- | --- | --- | --- | --- | --- | --- | --- | --- | --- | --- | --- | --- | --- |
| PC 18:0;0_18:3;0 | 0.043 | 0.03 | -0.013 (-0.021 to -0.0046) | 0.0010000 | 0.01400 | 0.038 | 0.036 | -0.0023 (-0.0076 to 0.0031) | 0.48000 | 0.890 | 0.0081 (-0.0049 to 0.021) | 0.57000 | 0.86 |
| PI 18:1;0_18:1;0 | 0.0096 | 0.007 | -0.0025 (-0.0041 to -0.001) | 0.0011000 | 0.01400 | 0.0085 | 0.0082 | -3e-04 (-0.0014 to 0.00081) | 0.68000 | 0.960 | 0.0023 (0.00067 to 0.004) | 0.00930 | 0.34 |
| TAG 56:5;0 | 0.08 | 0.094 | 0.014 (0.006 to 0.022) | 0.0011000 | 0.01400 | 0.08 | 0.078 | 3e-04 (-0.0078 to 0.0084) | 0.83000 | 0.970 | -0.013 (-0.023 to -0.0029) | 0.02400 | 0.42 |
| PE 18:0;0_20:3;0 | 0.025 | 0.022 | -0.0023 (-0.0037 to -0.00087) | 0.0013000 | 0.01500 | 0.023 | 0.022 | -0.0011 (-0.0029 to 0.00068) | 0.34000 | 0.810 | 0.0011 (-0.0013 to 0.0035) | 0.37000 | 0.73 |
| CE 18:3;0 | 1.1 | 0.95 | -0.19 (-0.31 to -0.078) | 0.0015000 | 0.01600 | 1.1 | 1.1 | -0.067 (-0.17 to 0.033) | 0.22000 | 0.710 | 0.12 (-0.055 to 0.3) | 0.25000 | 0.64 |
| PC 18:2;0_18:3;0 | 0.025 | 0.016 | -0.0082 (-0.013 to -0.0035) | 0.0016000 | 0.01600 | 0.022 | 0.02 | -0.0011 (-0.005 to 0.0029) | 0.60000 | 0.940 | 0.0077 (-0.00036 to 0.016) | 0.06500 | 0.50 |
| PE O-18:1;0/20:3;0 | 0.0067 | 0.0054 | -0.0014 (-0.0024 to -0.00054) | 0.0014000 | 0.01600 | 0.0065 | 0.0056 | -0.00077 (-0.0016 to 8.5e-05) | 0.11000 | 0.580 | 0.00083 (-0.00032 to 0.002) | 0.09900 | 0.51 |
| PE O-18:1;0/18:1;0 | 0.0062 | 0.0051 | -0.0011 (-0.0018 to -0.00044) | 0.0017000 | 0.01700 | 0.0059 | 0.0056 | -0.00039 (-0.0011 to 0.00029) | 0.21000 | 0.690 | 8e-04 (-0.00017 to 0.0018) | 0.16000 | 0.57 |
| TAG 52:3;0 | 2 | 2.3 | 0.35 (0.12 to 0.58) | 0.0017000 | 0.01700 | 2 | 2 | -0.039 (-0.28 to 0.2) | 0.99000 | 1.000 | -0.39 (-0.64 to -0.14) | 0.00470 | 0.34 |
| PE 18:0;0_20:4;0 | 0.12 | 0.13 | 0.014 (0.0049 to 0.023) | 0.0020000 | 0.01900 | 0.12 | 0.13 | 0.0082 (-0.0021 to 0.019) | 0.13000 | 0.600 | -0.0055 (-0.019 to 0.0078) | 0.21000 | 0.60 |
| PC 16:0;0_18:0;0 | 0.27 | 0.23 | -0.038 (-0.079 to 0.0023) | 0.0022000 | 0.02000 | 0.24 | 0.23 | -0.0077 (-0.027 to 0.011) | 0.66000 | 0.960 | 0.031 (-0.017 to 0.078) | 0.30000 | 0.69 |
| LPE 18:2;0 | 0.012 | 0.0098 | -0.0022 (-0.0038 to -0.00066) | 0.0028000 | 0.02400 | 0.012 | 0.011 | -0.00071 (-0.0023 to 0.00092) | 0.68000 | 0.960 | 0.0016 (-9.9e-05 to 0.0032) | 0.07700 | 0.50 |
| PE O-16:1;0/18:2;0 | 0.016 | 0.013 | -0.0027 (-0.005 to -0.00042) | 0.0028000 | 0.02400 | 0.014 | 0.014 | -0.00059 (-0.0024 to 0.0012) | 0.54000 | 0.920 | 0.0024 (-7e-04 to 0.0055) | 0.11000 | 0.51 |
| PE 16:0;0_20:3;0 | 0.0047 | 0.0039 | -0.00077 (-0.0013 to -0.00024) | 0.0034000 | 0.02800 | 0.0044 | 0.0044 | -4.5e-05 (-0.00056 to 0.00047) | 0.62000 | 0.940 | 0.00093 (-0.00023 to 0.0021) | 0.11000 | 0.51 |
| PC 18:1;0_18:3;0 | 0.03 | 0.021 | -0.0084 (-0.014 to -0.0025) | 0.0038000 | 0.03000 | 0.027 | 0.027 | 0.00021 (-0.004 to 0.0044) | 0.86000 | 0.970 | 0.0092 (0.0012 to 0.017) | 0.00650 | 0.34 |
| PI 16:0;0_18:1;0 | 0.01 | 0.0077 | -0.0025 (-0.0041 to -0.00093) | 0.0037000 | 0.03000 | 0.01 | 0.011 | 0.00032 (-0.0014 to 0.002) | 0.64000 | 0.950 | 0.003 (0.00062 to 0.0054) | 0.01200 | 0.34 |
| PC 18:2;0_20:4;0 | 0.11 | 0.11 | -0.0083 (-0.014 to -0.0027) | 0.0040000 | 0.03100 | 0.11 | 0.11 | 0.0058 (-3.6e-06 to 0.012) | 0.03000 | 0.370 | 0.014 (0.0068 to 0.021) | 0.00042 | 0.13 |
| PC 18:1;0_20:4;0 | 0.2 | 0.21 | 0.0097 (-0.0024 to 0.022) | 0.1500000 | 0.30000 | 0.19 | 0.21 | 0.02 (0.01 to 0.029) | 0.00029 | 0.038 | 0.01 (-0.0032 to 0.023) | 0.13000 | 0.54 |
| SM 34:1;3 | 0.0092 | 0.0099 | 0.00014 (-0.0011 to 0.0013) | 0.9400000 | 0.96000 | 0.0085 | 0.0095 | 0.0015 (0.00087 to 0.0021) | 0.00014 | 0.038 | 0.0019 (0.00012 to 0.0036) | 0.03200 | 0.48 |
| SM 42:2;2 | 0.55 | 0.58 | 0.04 (0.0068 to 0.072) | 0.0330000 | 0.12000 | 0.54 | 0.58 | 0.047 (0.018 to 0.077) | 0.00038 | 0.038 | 0.0076 (-0.031 to 0.046) | 0.64000 | 0.91 |
| Cer 40:1;2 | 0.015 | 0.014 | -0.00094 (-0.0016 to -0.00031) | 0.0054000 | 0.04000 | 0.014 | 0.013 | -0.00068 (-0.0014 to 1.2e-06) | 0.04300 | 0.470 | 2e-04 (-0.00084 to 0.0012) | 0.88000 | 0.98 |
| PC O-16:0;0/18:0;0 | 0.0011 | 0.00096 | -0.00024 (-0.00059 to 1e-04) | 0.0055000 | 0.04100 | 0.0012 | 0.001 | -0.00017 (-0.00044 to 1e-04) | 0.60000 | 0.940 | 8.4e-05 (-0.00014 to 0.00031) | 0.17000 | 0.58 |

| Lipid species | Before eTRE | After eTRE | Change eTRE after – before (95% CI) | P[a)] | P BH[b)] | Before lTRE | After lTRE | Change lTRE After – before (95% CI) | P[a)] | P BH[b)] | Difference between lTRE vs. eTRE (95% CI) | P[a)] | P BH[b)] |
|---|---|---|---|---|---|---|---|---|---|---|---|---|---|
| PC O-18:0;0/18:3;0 | 0.0017 | 0.0011 | -0.00035 (-6e-04 to -9.3e-05) | 0.0062000 | 0.04300 | 0.0013 | 0.0013 | -3.8e-05 (-0.00025 to 0.00018) | 0.60000 | 0.940 | 0.00041 (-0.00015 to 0.00096) | 0.10000 | 0.51 |
| PC O-18:1;0/20:3;0 | 0.012 | 0.01 | -0.0015 (-0.0025 to -0.00045) | 0.0062000 | 0.04300 | 0.012 | 0.011 | -0.00097 (-0.0022 to 0.00024) | 0.04800 | 0.470 | 0.00054 (-0.00072 to 0.0018) | 0.14000 | 0.54 |
| PC 18:1;0_18:2;0 | 0.64 | 0.58 | -0.053 (-0.095 to -0.011) | 0.0066000 | 0.04500 | 0.61 | 0.6 | -0.008 (-0.048 to 0.032) | 0.87000 | 0.970 | 0.044 (-0.0074 to 0.095) | 0.08400 | 0.50 |
| PC 18:2;0_20:0;0 | 0.0083 | 0.007 | -0.0014 (-0.0023 to -0.00041) | 0.0079000 | 0.05300 | 0.0075 | 0.0076 | -7.2e-05 (-0.00071 to 0.00057) | 0.94000 | 0.980 | 0.0015 (2e-04 to 0.0027) | 0.01200 | 0.34 |
| SM 34:2;2 | 0.15 | 0.16 | 0.0097 (0.0021 to 0.017) | 0.0081000 | 0.05300 | 0.15 | 0.16 | 0.0083 (0.0018 to 0.015) | 0.01800 | 0.330 | -0.0012 (-0.01 to 0.0079) | 0.36000 | 0.73 |
| PE O-16:1;0/22:5;0 | 0.019 | 0.017 | -0.002 (-0.0035 to -4e-04) | 0.0087000 | 0.05400 | 0.018 | 0.018 | -0.00031 (-0.0018 to 0.0011) | 0.75000 | 0.970 | 0.0016 (-0.00093 to 0.0041) | 0.35000 | 0.73 |
| TAG 56:6;0 | 0.15 | 0.17 | 0.019 (0.0047 to 0.033) | 0.0087000 | 0.05400 | 0.14 | 0.15 | 0.0095 (-0.0019 to 0.021) | 0.13000 | 0.600 | -0.0095 (-0.024 to 0.0052) | 0.26000 | 0.64 |
| CE 20:4;0 | 4.4 | 4.8 | 0.43 (0.13 to 0.74) | 0.0093000 | 0.05700 | 4.3 | 4.9 | 0.54 (0.21 to 0.86) | 0.00110 | 0.064 | 0.12 (-0.25 to 0.49) | 0.44000 | 0.76 |
| PC 16:1;0_20:4;0 | 0.037 | 0.041 | 0.003 (0.00023 to 0.0057) | 0.0240000 | 0.10000 | 0.036 | 0.041 | 0.0047 (0.0019 to 0.0075) | 0.00090 | 0.064 | 0.0019 (-0.002 to 0.0059) | 0.21000 | 0.60 |
| PC 18:0;0_20:4;0 | 0.91 | 0.95 | 0.047 (0.0074 to 0.087) | 0.0130000 | 0.07100 | 0.9 | 0.97 | 0.073 (0.032 to 0.11) | 0.00310 | 0.130 | 0.026 (-0.029 to 0.081) | 0.38000 | 0.74 |
| PC 17:0;0_20:4;0 | 0.077 | 0.083 | 0.0065 (0.0012 to 0.012) | 0.0140000 | 0.07200 | 0.074 | 0.082 | 0.0079 (0.0028 to 0.013) | 0.00170 | 0.086 | 0.0016 (-0.006 to 0.0091) | 0.94000 | 0.99 |
| PC 20:1;0_20:4;0 | 0.008 | 0.0086 | 0.00012 (-0.00086 to 0.0011) | 0.8200000 | 0.90000 | 0.0074 | 0.0087 | 0.0015 (0.00042 to 0.0025) | 0.00650 | 0.220 | 0.00093 (-6e-04 to 0.0025) | 0.29000 | 0.69 |

Lipid levels were analyzed as molar percentage (mol%). Data are shown as mean or mean (95% CI).

a) P-values without correction for multiple testing. Only lipids with $P<0.01$ are included in the table.

b) P-values with correction for multiple testing.

**Table S8.** Replication in DBS of the lipid species and indices showed alterations in the previously published plasma study (25).

| comparison | level | Significant in plasma paper | measured in DBS | same direction | sign test p | DBS p<0.05, same direction | DBS BH(family)<0.05, same direction |
| --- | --- | --- | --- | --- | --- | --- | --- |
| eTRE after vs before | species | 103 | 72 | 56 (78%) | 2.39732E-06 | 23 | 10 |
| eTRE after vs before | enzyme index | 48 | 33 | 33 (100%) | 2.32831E-10 | 22 | 20 |
| lTRE after vs before | species | 0 | 0 | 0 (0%) | - | 0 | 0 |
| lTRE after vs before | enzyme index | 10 | 9 | 9 (100%) | 0.00390625 | 8 | 8 |
| eTRE vs lTRE | species | 0 | 0 | 0 (0%) | - | 0 | 0 |
| eTRE vs lTRE | enzyme index | 5 | 3 | 3 (100%) | 0.25 | 2 | 0 |

Direction in plasma and DBS. DBS P value and BH-adjusted P value within the pre-specified set; concordance of DBS and plasma fold changes.

**Table S9.** Direction of change for the 103 plasma eTRE species. remained significant after BH correction. as expressed in absolute (pmol) and relative amounts (mol%).

| Lipid species | Mean (before) pmol | Mean (after) pmol | Direction pmol | p.value pmol | BH pmol | Mean (before) mol% | Mean (after) mol% | Direction mol% | p.value mol% | BH mol% | Same direction |
| --- | --- | --- | --- | --- | --- | --- | --- | --- | --- | --- | --- |
| CE 14:0;0 | 26.70 | 22.00 | Decrease | 0.0080000 | 0.03100 | 0.2607 | 0.2241 | Decrease | 0.066000 | 0.19000 | Yes |
| CE 16:1;0 | 150.10 | 129.80 | Decrease | 0.0087000 | 0.03200 | 1.4506 | 1.3503 | Decrease | 0.0880000 | 0.23000 | Yes |
| CE 17:1;0 | 12.80 | 11.00 | Decrease | 0.0054000 | 0.02500 | 0.1256 | 0.1156 | Decrease | 0.0350000 | 0.12000 | Yes |
| CE 18:1;0 | 798.30 | 720.80 | Decrease | 0.0160000 | 0.04800 | 7.7870 | 7.6319 | Decrease | 0.1400000 | 0.30000 | Yes |
| CE 18:2;0 | 2.741.20 | 2.489.30 | Decrease | 0.0081000 | 0.03100 | 26.3809 | 25.9437 | Decrease | 0.1200000 | 0.28000 | Yes |
| CE 18:3;0 | 121.40 | 92.30 | Decrease | 0.0000890 | 0.00240 | 1.1483 | 0.9540 | Decrease | 0.0015000 | 0.01600 | Yes |
| CE 20:3;0 | 45.20 | 38.40 | Decrease | 0.0035000 | 0.01800 | 0.4316 | 0.4002 | Decrease | 0.0500000 | 0.15000 | Yes |
| Cer 40:1;2 | 1.50 | 1.30 | Decrease | 0.0003800 | 0.00500 | 0.0148 | 0.0138 | Decrease | 0.0054000 | 0.04000 | Yes |
| Cer 42:1;2 | 3.80 | 3.30 | Decrease | 0.0017000 | 0.01200 | 0.0378 | 0.0357 | Decrease | 0.1200000 | 0.28000 | Yes |
| LPC 18:0;0 | 18.40 | 15.50 | Decrease | 0.0093000 | 0.03300 | 0.1821 | 0.1707 | Decrease | 0.4400000 | 0.62000 | Yes |
| LPC 18:1;0 | 13.30 | 10.80 | Decrease | 0.0058000 | 0.02500 | 0.1369 | 0.1223 | Decrease | 0.1100000 | 0.26000 | Yes |
| LPC 18:2;0 | 17.20 | 13.10 | Decrease | 0.0030000 | 0.01700 | 0.1766 | 0.1471 | Decrease | 0.0310000 | 0.12000 | Yes |
| LPE 18:1;0 | 0.72 | 0.52 | Decrease | 0.0000280 | 0.00140 | 0.0073 | 0.0054 | Decrease | 0.0001100 | 0.00410 | Yes |
| LPE 18:2;0 | 1.20 | 0.91 | Decrease | 0.0020000 | 0.01300 | 0.0120 | 0.0098 | Decrease | 0.0028000 | 0.02400 | Yes |
| LPE 20:0;0 | 0.50 | 0.41 | Decrease | 0.0013000 | 0.01100 | 0.0052 | 0.0043 | Decrease | 0.0410000 | 0.13000 | Yes |
| LPE 20:2;0 | 0.53 | 0.39 | Decrease | 0.0000057 | 0.00076 | 0.0054 | 0.0041 | Decrease | 0.0003400 | 0.00690 | Yes |
| PC 14:0;0_18:1;0 | 4.40 | 3.60 | Decrease | 0.0058000 | 0.02500 | 0.0445 | 0.0380 | Decrease | 0.0330000 | 0.12000 | Yes |

| | | | | | | | | | | | |
|---|---|---|---|---|---|---|---|---|---|---|---|
| PC 14:0;0_20:3;0 | 0.82 | 0.70 | Decrease | 0.0066000 | 0.02700 | 0.0079 | 0.0071 | Decrease | 0.0480000 | 0.15000 | Yes |
| PC 14:0;0_20:4;0 | 2.80 | 2.50 | Decrease | 0.0039000 | 0.02000 | 0.0273 | 0.0250 | Decrease | 0.0560000 | 0.17000 | Yes |
| PC 16:0;0_18:0;0 | 27.00 | 21.50 | Decrease | 0.0001700 | 0.00320 | 0.2672 | 0.2289 | Decrease | 0.0022000 | 0.02000 | Yes |
| PC 16:0;0_18:2;0 | 466.30 | 420.50 | Decrease | 0.0150000 | 0.04600 | 4.5639 | 4.4577 | Decrease | 0.2400000 | 0.41000 | Yes |
| PC 16:0;0_18:3;0 | 11.20 | 7.30 | Decrease | 0.0000630 | 0.00230 | 0.1070 | 0.0775 | Decrease | 0.0011000 | 0.01400 | Yes |
| PC 16:0;0_20:1;0 | 1.80 | 1.60 | Decrease | 0.0022000 | 0.01300 | 0.0182 | 0.0174 | Decrease | 0.0960000 | 0.24000 | Yes |
| PC 16:0;0_20:2;0 | 8.50 | 7.50 | Decrease | 0.0043000 | 0.02200 | 0.0836 | 0.0790 | Decrease | 0.0500000 | 0.15000 | Yes |
| PC 16:0;0_20:3;0 | 66.60 | 59.10 | Decrease | 0.0081000 | 0.03100 | 0.6486 | 0.6254 | Decrease | 0.3000000 | 0.48000 | Yes |
| PC 16:1;0_18:0;0 | 2.40 | 1.90 | Decrease | 0.0006700 | 0.00770 | 0.0240 | 0.0217 | Decrease | 0.0450000 | 0.14000 | Yes |
| PC 16:1;0_20:3;0 | 1.80 | 1.70 | Decrease | 0.0140000 | 0.04400 | 0.0180 | 0.0172 | Decrease | 0.4200000 | 0.61000 | Yes |
| PC 17:0;0_18:2;0 | 16.30 | 14.50 | Decrease | 0.0019000 | 0.01200 | 0.1603 | 0.1531 | Decrease | 0.1600000 | 0.31000 | Yes |
| PC 17:0;0_18:3;0 | 0.55 | 0.40 | Decrease | 0.0020000 | 0.01300 | 0.0055 | 0.0040 | Decrease | 0.1100000 | 0.25000 | Yes |
| PC 17:0;0_20:5;0 | 1.00 | 0.68 | Decrease | 0.0100000 | 0.03400 | 0.0098 | 0.0070 | Decrease | 0.0230000 | 0.10000 | Yes |
| PC 17:1;0_18:2;0 | 3.00 | 2.70 | Decrease | 0.0096000 | 0.03300 | 0.0295 | 0.0274 | Decrease | 0.0320000 | 0.12000 | Yes |

| | | | | | | | | | | | |
|---|---|---|---|---|---|---|---|---|---|---|---|
| PC 18:0;0_18:1;0 | 39.00 | 30.80 | Decrease | 0.0001100 | 0.00280 | 0.3853 | 0.3257 | Decrease | 0.0001700 | 0.00420 | Yes |
| PC 18:0;0_18:2;0 | 234.90 | 191.40 | Decrease | 0.0000240 | 0.00140 | 2.2921 | 2.0147 | Decrease | 0.0000012 | 0.00028 | Yes |
| PC 18:0;0_18:3;0 | 4.50 | 2.80 | Decrease | 0.0001300 | 0.00280 | 0.0434 | 0.0303 | Decrease | 0.0010000 | 0.01400 | Yes |
| PC 18:0;0_20:2;0 | 2.60 | 2.10 | Decrease | 0.0001200 | 0.00280 | 0.0254 | 0.0213 | Decrease | 0.0001600 | 0.00420 | Yes |
| PC 18:0;0_20:3;0 | 35.60 | 27.50 | Decrease | 0.0000020 | 0.00060 | 0.3450 | 0.2881 | Decrease | 0.0000110 | 0.00072 | Yes |
| PC 18:0;0_20:5;0 | 10.30 | 8.00 | Decrease | 0.0016000 | 0.01200 | 0.1034 | 0.0834 | Decrease | 0.0150000 | 0.07900 | Yes |
| PC 18:0;0_22:5;0 | 7.20 | 5.80 | Decrease | 0.0000890 | 0.00240 | 0.0701 | 0.0605 | Decrease | 0.0004200 | 0.00740 | Yes |
| PC 18:1;0_18:1;0 | 24.70 | 21.00 | Decrease | 0.0140000 | 0.04400 | 0.2471 | 0.2276 | Decrease | 0.1300000 | 0.29000 | Yes |
| PC 18:1;0_18:2;0 | 64.40 | 54.20 | Decrease | 0.0015000 | 0.01100 | 0.6351 | 0.5824 | Decrease | 0.0066000 | 0.04500 | Yes |
| PC 18:1;0_18:3;0 | 3.10 | 2.00 | Decrease | 0.0009400 | 0.00920 | 0.0301 | 0.0215 | Decrease | 0.0038000 | 0.03000 | Yes |
| PC 18:1;0_20:2;0 | 1.50 | 1.20 | Decrease | 0.0002300 | 0.00370 | 0.0148 | 0.0129 | Decrease | 0.0001500 | 0.00420 | Yes |
| PC 18:1;0_20:3;0 | 11.90 | 10.60 | Decrease | 0.0081000 | 0.03100 | 0.1172 | 0.1123 | Decrease | 0.3000000 | 0.48000 | Yes |
| PC 18:1;0_20:5;0 | 6.50 | 5.40 | Decrease | 0.0061000 | 0.02600 | 0.0654 | 0.0571 | Decrease | 0.0710000 | 0.20000 | Yes |
| PC 18:2;0_18:2;0 | 28.90 | 21.70 | Decrease | 0.0002800 | 0.00400 | 0.2849 | 0.2297 | Decrease | 0.0001500 | 0.00420 | Yes |

| | | | | | | | | | | | |
|---|---|---|---|---|---|---|---|---|---|---|---|
| PC 18:2;0_18:3;0 | 2.60 | 1.60 | Decrease | 0.0003300 | 0.00450 | 0.0248 | 0.0161 | Decrease | 0.0016000 | 0.01600 | Yes |
| PC 18:2;0_20:0;0 | 0.84 | 0.68 | Decrease | 0.0032000 | 0.01700 | 0.0083 | 0.0070 | Decrease | 0.0079000 | 0.05300 | Yes |
| PC 18:2;0_20:1;0 | 2.00 | 1.70 | Decrease | 0.0160000 | 0.04800 | 0.0206 | 0.0177 | Decrease | 0.0700000 | 0.20000 | Yes |
| PC 18:2;0_20:2;0 | 2.20 | 1.80 | Decrease | 0.0037000 | 0.01900 | 0.0209 | 0.0192 | Decrease | 0.0170000 | 0.08200 | Yes |
| PC 18:2;0_20:3;0 | 4.00 | 3.10 | Decrease | 0.0000076 | 0.00076 | 0.0394 | 0.0312 | Decrease | 0.0000120 | 0.00072 | Yes |
| PC 18:2;0_20:4;0 | 11.60 | 10.00 | Decrease | 0.0006700 | 0.00770 | 0.1136 | 0.1053 | Decrease | 0.0040000 | 0.03100 | Yes |
| PC O-16:0;0/16:0;0 | 7.40 | 6.70 | Decrease | 0.0081000 | 0.03100 | 0.0706 | 0.0680 | Decrease | 0.3700000 | 0.55000 | Yes |
| PC O-16:0;0/18:0;0 | 0.12 | 0.11 | Decrease | 0.0090000 | 0.03300 | 0.0011 | 0.0010 | Decrease | 0.0055000 | 0.04100 | Yes |
| PC O-16:0;0/18:1;0 | 2.70 | 2.40 | Decrease | 0.0081000 | 0.03100 | 0.0264 | 0.0254 | Decrease | 0.1200000 | 0.27000 | Yes |
| PC O-16:0;0/18:2;0 | 5.20 | 4.40 | Decrease | 0.0150000 | 0.04600 | 0.0514 | 0.0456 | Decrease | 0.0580000 | 0.17000 | Yes |
| PC O-16:0;0/18:3;0 | 0.31 | 0.23 | Decrease | 0.0017000 | 0.01200 | 0.0029 | 0.0023 | Decrease | 0.0170000 | 0.08300 | Yes |
| PC O-16:0;0/20:3;0 | 1.40 | 1.20 | Decrease | 0.0095000 | 0.03300 | 0.0138 | 0.0123 | Decrease | 0.0340000 | 0.12000 | Yes |
| PC O-16:1;0/18:0;0 | 0.44 | 0.39 | Decrease | 0.0150000 | 0.04600 | 0.0042 | 0.0043 | Increase | 0.5400000 | 0.67000 | No |
| PC O-16:1;0/18:2;0 | 6.90 | 5.80 | Decrease | 0.0030000 | 0.01700 | 0.0681 | 0.0616 | Decrease | 0.0110000 | 0.06200 | Yes |

| | | | | | | | | | | | |
|---|---|---|---|---|---|---|---|---|---|---|---|
| PC O-16:1;0/20:3;0 | 1.50 | 1.20 | Decrease | 0.0087000 | 0.03200 | 0.0145 | 0.0129 | Decrease | 0.0550000 | 0.16000 | Yes |
| PC O-16:1;0/22:5;0 | 1.00 | 0.87 | Decrease | 0.0120000 | 0.03900 | 0.0098 | 0.0088 | Decrease | 0.0360000 | 0.12000 | Yes |
| PC O-16:2;0/16:0;0 | 2.80 | 2.20 | Decrease | 0.0050000 | 0.02400 | 0.0269 | 0.0218 | Decrease | 0.0280000 | 0.11000 | Yes |
| PC O-16:2;0/18:0;0 | 0.32 | 0.25 | Decrease | 0.0062000 | 0.02600 | 0.0031 | 0.0026 | Decrease | 0.0330000 | 0.12000 | Yes |
| PC O-16:2;0/18:1;0 | 0.37 | 0.30 | Decrease | 0.0013000 | 0.01100 | 0.0036 | 0.0030 | Decrease | 0.0330000 | 0.12000 | Yes |
| PC O-17:0;0/17:1;0 | 0.44 | 0.38 | Decrease | 0.0066000 | 0.02700 | 0.0043 | 0.0040 | Decrease | 0.0310000 | 0.12000 | Yes |
| PC O-17:2;0/17:0;0 | 0.16 | 0.13 | Decrease | 0.0029000 | 0.01700 | 0.0016 | 0.0016 | Decrease | 0.3300000 | 0.50000 | Yes |
| PC O-18:0;0/18:3;0 | 0.17 | 0.11 | Decrease | 0.0020000 | 0.01300 | 0.0017 | 0.0011 | Decrease | 0.0062000 | 0.04300 | Yes |
| PC O-18:0;0/20:5;0 | 0.86 | 0.75 | Decrease | 0.0059000 | 0.02600 | 0.0087 | 0.0082 | Decrease | 0.1900000 | 0.36000 | Yes |
| PC O-18:1;0/20:3;0 | 1.20 | 0.98 | Decrease | 0.0009500 | 0.00920 | 0.0117 | 0.0103 | Decrease | 0.0062000 | 0.04300 | Yes |
| PC O-18:2;0/18:2;0 | 2.70 | 2.20 | Decrease | 0.0026000 | 0.01500 | 0.0262 | 0.0237 | Decrease | 0.0210000 | 0.09800 | Yes |
| PC O-18:2;0/20:3;0 | 0.59 | 0.46 | Decrease | 0.0015000 | 0.01100 | 0.0057 | 0.0047 | Decrease | 0.0230000 | 0.10000 | Yes |
| PE 16:0;0_20:3;0 | 0.47 | 0.39 | Decrease | 0.0010000 | 0.00940 | 0.0047 | 0.0039 | Decrease | 0.0034000 | 0.02800 | Yes |
| PE 18:0;0_18:3;0 | 0.30 | 0.22 | Decrease | 0.0000680 | 0.00230 | 0.0029 | 0.0022 | Decrease | 0.0008900 | 0.01300 | Yes |

| | | | | | | | | | | | |
|---|---|---|---|---|---|---|---|---|---|---|---|
| PE 18:0;0_20:2;0 | 3.50 | 2.90 | Decrease | 0.0002600 | 0.00380 | 0.0341 | 0.0292 | Decrease | 0.0005000 | 0.00840 | Yes |
| PE 18:0;0_20:3;0 | 2.50 | 2.10 | Decrease | 0.0000240 | 0.00140 | 0.0246 | 0.0223 | Decrease | 0.0013000 | 0.01500 | Yes |
| PE 18:0;0_20:5;0 | 0.59 | 0.47 | Decrease | 0.0110000 | 0.03500 | 0.0059 | 0.0053 | Decrease | 0.2300000 | 0.40000 | Yes |
| PE 18:1;0_18:1;0 | 0.90 | 0.75 | Decrease | 0.0120000 | 0.03900 | 0.0089 | 0.0079 | Decrease | 0.1300000 | 0.29000 | Yes |
| PE 18:1;0_20:3;0 | 0.83 | 0.68 | Decrease | 0.0023000 | 0.01400 | 0.0079 | 0.0070 | Decrease | 0.0270000 | 0.11000 | Yes |
| PE O-16:1;0/18:1;0 | 0.53 | 0.44 | Decrease | 0.0013000 | 0.01100 | 0.0051 | 0.0045 | Decrease | 0.0160000 | 0.07900 | Yes |
| PE O-16:1;0/18:2;0 | 1.60 | 1.30 | Decrease | 0.0008100 | 0.00870 | 0.0158 | 0.0131 | Decrease | 0.0028000 | 0.02400 | Yes |
| PE O-16:1;0/20:3;0 | 0.39 | 0.31 | Decrease | 0.0092000 | 0.03300 | 0.0037 | 0.0031 | Decrease | 0.0180000 | 0.08500 | Yes |
| PE O-16:1;0/22:5;0 | 2.00 | 1.60 | Decrease | 0.0015000 | 0.01100 | 0.0188 | 0.0168 | Decrease | 0.0087000 | 0.05400 | Yes |
| PE O-18:0;0/18:2;0 | 0.29 | 0.25 | Decrease | 0.0100000 | 0.03500 | 0.0028 | 0.0025 | Decrease | 0.0250000 | 0.10000 | Yes |
| PE O-18:1;0/18:1;0 | 0.63 | 0.50 | Decrease | 0.0001700 | 0.00320 | 0.0062 | 0.0051 | Decrease | 0.0017000 | 0.01700 | Yes |
| PE O-18:1;0/18:2;0 | 2.60 | 2.00 | Decrease | 0.0002300 | 0.00370 | 0.0248 | 0.0208 | Decrease | 0.0003400 | 0.00690 | Yes |
| PE O-18:1;0/20:3;0 | 0.69 | 0.54 | Decrease | 0.0004200 | 0.00530 | 0.0067 | 0.0054 | Decrease | 0.0014000 | 0.01600 | Yes |
| PE O-18:1;0/20:5;0 | 0.72 | 0.53 | Decrease | 0.0000440 | 0.00190 | 0.0070 | 0.0053 | Decrease | 0.0001100 | 0.00410 | Yes |

| | | | | | | | | | | | |
|---|---|---|---|---|---|---|---|---|---|---|---|
| PE O-18:2;0/16:0;0 | 0.21 | 0.18 | Decrease | 0.0019000 | 0.01200 | 0.0021 | 0.0018 | Decrease | 0.0140000 | 0.07200 | Yes |
| PE O-18:2;0/18:1;0 | 0.59 | 0.46 | Decrease | 0.0008700 | 0.00900 | 0.0057 | 0.0050 | Decrease | 0.0140000 | 0.07200 | Yes |
| PE O-18:2;0/18:2;0 | 1.30 | 1.10 | Decrease | 0.0150000 | 0.04600 | 0.0129 | 0.0110 | Decrease | 0.0390000 | 0.13000 | Yes |
| PE O-18:2;0/22:5;0 | 1.80 | 1.50 | Decrease | 0.0056000 | 0.02500 | 0.0174 | 0.0150 | Decrease | 0.0710000 | 0.20000 | Yes |
| PI 16:0;0_18:1;0 | 1.00 | 0.75 | Decrease | 0.0050000 | 0.02400 | 0.0102 | 0.0077 | Decrease | 0.0037000 | 0.03000 | Yes |
| PI 16:0;0_20:3;0 | 0.46 | 0.40 | Decrease | 0.0170000 | 0.04900 | 0.0045 | 0.0041 | Decrease | 0.1400000 | 0.29000 | Yes |
| PI 16:0;0_20:4;0 | 2.00 | 1.70 | Decrease | 0.0150000 | 0.04600 | 0.0201 | 0.0187 | Decrease | 0.4900000 | 0.64000 | Yes |
| PI 16:1;0_18:0;0 | 1.10 | 0.98 | Decrease | 0.0150000 | 0.04600 | 0.0108 | 0.0108 | Increase | 0.9200000 | 0.95000 | No |
| PI 18:0;0_18:1;0 | 2.20 | 1.70 | Decrease | 0.0047000 | 0.02300 | 0.0213 | 0.0188 | Decrease | 0.0230000 | 0.10000 | Yes |
| PI 18:0;0_20:3;0 | 2.60 | 2.20 | Decrease | 0.0050000 | 0.02400 | 0.0252 | 0.0238 | Decrease | 0.0960000 | 0.24000 | Yes |
| PI 18:1;0_18:1;0 | 0.97 | 0.65 | Decrease | 0.0010000 | 0.00940 | 0.0096 | 0.0070 | Decrease | 0.0011000 | 0.01400 | Yes |
| PI 18:1;0_20:3;0 | 0.34 | 0.28 | Decrease | 0.0083000 | 0.03100 | 0.0034 | 0.0029 | Decrease | 0.0500000 | 0.15000 | Yes |
| SM 32:1;2 | 11.90 | 10.80 | Decrease | 0.0032000 | 0.01700 | 0.1165 | 0.1150 | Decrease | 0.6300000 | 0.74000 | Yes |
| SM 38:1;2 | 17.80 | 16.10 | Decrease | 0.0017000 | 0.01200 | 0.1732 | 0.1713 | Decrease | 0.4500000 | 0.63000 | Yes |
| SM 40:1;2 | 31.30 | 27.90 | Decrease | 0.0008000 | 0.00870 | 0.3044 | 0.2959 | Decrease | 0.1200000 | 0.27000 | Yes |

| | | | | | | | | | | | |
|---|---|---|---|---|---|---|---|---|---|---|---|
| SM 42:1;2 | 18.10 | 16.20 | Decrease | 0.0002300 | 0.00370 | 0.1761 | 0.1730 | Decrease | 0.2500000 | 0.43000 | Yes |

Direction indicates whether mean levels increased or decreased after the eTRE intervention. Of 103 species. 101 (98.1%) showed the same direction of change in both units.

**Table S10.** Fatty acids showing alterations in DBS within or between eTRE and lTRE interventions

| Fatty acid | Before eTRE | After eTRE | Change eTRE after – before (95% CI) | P | P BH | Before lTRE | After lTRE | Change lTRE After – before (95% CI) | P | P BH | Difference between lTRE vs. eTRE (95% CI) | P | P BH |
|---|---|---|---|---|---|---|---|---|---|---|---|---|---|
| 10:0;0 | 0.0036 | 0.003 | -0.0011 (-0.0035 to 0.0014) | 0.44 | 0.64 | 0.0048 | 0.0049 | 0.0013 (-0.003 to 0.0057) | 0.65 | 0.95 | 0.0015 (-0.01 to 0.013) | 0.5 | 0.9 |
| 12:0;0 | 0.051 | 0.04 | -0.0069 (-0.03 to 0.016) | 0.23 | 0.47 | 0.059 | 0.059 | -0.002 (-0.021 to 0.016) | 0.76 | 1 | 0.0057 (-0.025 to 0.036) | 0.79 | 0.97 |
| 12:1;0 | 0.0024 | 0.0021 | -0.00047 (-0.0014 to 0.00042) | 0.28 | 0.48 | 0.003 | 0.0031 | 5e-04 (-0.001 to 0.002) | 0.91 | 1 | 0.0015 (-0.0022 to 0.0052) | 0.44 | 0.9 |
| 13:0;0 | 0.0015 | 0.0012 | -0.00099 (-0.0031 to 0.0011) | 0.25 | 0.47 | 0.0015 | 0.0011 | 0.00019 (-0.00022 to 0.00061) | 0.25 | 0.95 | – | – | – |
| 14:0;0 | 0.63 | 0.53 | -0.097 (-0.2 to 0.0077) | 0.061 | 0.24 | 0.67 | 0.64 | -0.03 (-0.11 to 0.046) | 0.36 | 0.95 | 0.067 (-0.061 to 0.19) | 0.24 | 0.88 |
| 14:1;0 | 0.041 | 0.033 | -0.0077 (-0.018 to 0.0024) | 0.24 | 0.47 | 0.048 | 0.048 | -0.0014 (-0.014 to 0.011) | 0.38 | 0.95 | 0.0066 (-0.013 to 0.026) | 1 | 1 |
| 15:0;0 | 0.12 | 0.13 | 0.0085 (-0.0051 to 0.022) | 0.24 | 0.47 | 0.13 | 0.12 | -0.0082 (-0.035 to 0.019) | 0.99 | 1 | -0.017 (-0.049 to 0.016) | 0.37 | 0.88 |
| 15:1;0 | 0.0059 | 0.0053 | -3.3e-05 (-0.0015 to 0.0014) | 0.54 | 0.66 | 0.0072 | 0.0052 | -0.00011 (-0.0021 to 0.0019) | 0.97 | 1 | -0.00066 (-0.0033 to 0.002) | 0.46 | 0.9 |
| 16:0;0 | 19.4 | 20.1 | 0.63 (-0.11 to 1.4) | 0.073 | 0.25 | 19.8 | 19.6 | -0.2 (-0.72 to 0.32) | 0.64 | 0.95 | -0.83 (-1.8 to 0.18) | 0.083 | 0.75 |
| 16:1;0 | 2.1 | 2 | -0.037 (-0.21 to 0.14) | 0.93 | 0.97 | 2.1 | 2.1 | -0.015 (-0.19 to 0.16) | 0.85 | 1 | 0.022 (-0.22 to 0.26) | 0.99 | 1 |
| 16:2;0 | 0.021 | 0.021 | -0.00034 (-0.0058 to 0.0051) | 0.84 | 0.94 | 0.021 | 0.023 | 0.0016 (-0.002 to 0.0052) | 0.39 | 0.95 | 0.002 (-0.0032 to 0.0071) | 0.61 | 0.94 |
| 17:0;0 | 0.073 | 0.071 | -0.0019 (-0.011 to 0.0069) | 0.54 | 0.66 | 0.08 | 0.069 | -0.011 (-0.025 to 0.0035) | 0.055 | 0.65 | -0.0091 (-0.026 to 0.0074) | 0.35 | 0.88 |
| 17:1;0 | 0.14 | 0.13 | -0.008 (-0.023 to 0.0069) | 0.54 | 0.66 | 0.14 | 0.13 | -0.0094 (-0.025 to 0.0064) | 0.35 | 0.95 | -0.0015 (-0.021 to 0.018) | 0.72 | 0.97 |
| 17:2;0 | 0.0022 | 0.0019 | -0.00031 (-0.0012 to 0.00059) | 0.52 | 0.66 | 0.0021 | 0.0021 | -0.00014 (-0.00072 to 0.00045) | 0.44 | 0.95 | -0.00015 (-0.00093 to 0.00063) | 0.5 | 0.9 |
| 18:0;0 | 8.2 | 8.1 | -0.11 (-0.42 to 0.2) | 0.46 | 0.64 | 8.1 | 8.2 | 0.11 (-0.15 to 0.38) | 0.66 | 0.95 | 0.22 (-0.16 to 0.61) | 0.27 | 0.88 |
| 18:1;0 | 18.3 | 18.4 | 0.14 (-0.52 to 0.79) | 0.39 | 0.58 | 18.2 | 18.3 | 0.094 (-0.4 to 0.59) | 0.59 | 0.95 | -0.044 (-0.9 to 0.81) | 0.75 | 0.97 |
| 18:2;0 | 28 | 27.6 | -0.38 (-1.2 to 0.39) | 0.063 | 0.24 | 27.9 | 27.2 | -0.68 (-1.5 to 0.1) | 0.12 | 0.91 | -0.3 (-1.5 to 0.93) | 0.66 | 0.97 |
| 18:3;0 | 1.4 | 1.1 | -0.23 (-0.39 to -0.073) | 0.0066 | 0.24 | 1.3 | 1.3 | -0.019 (-0.19 to 0.15) | 0.23 | 0.95 | 0.21 (-0.084 to 0.51) | 0.19 | 0.81 |
| 19:0;0 | 0.0016 | 0.0013 | -0.0019 (-0.0077 to 0.0039) | 0.5 | 0.66 | 0.0011 | 0.0018 | 0.0016 (-0.0024 to 0.0056) | 0.56 | 0.95 | 0.0057 (-0.081 to 0.093) | 1 | 1 |
| 19:1;0 | 0.014 | 0.014 | 0.00013 (-0.0029 to 0.0032) | 0.81 | 0.94 | 0.015 | 0.015 | -0.00047 (-0.0033 to 0.0023) | 0.29 | 0.95 | -0.00039 (-0.0052 to 0.0045) | 0.61 | 0.94 |
| 19:2;0 | 0.013 | 0.015 | 0.0022 (4e-04 to 0.004) | 0.026 | 0.24 | 0.014 | 0.013 | -0.00037 (-0.0023 to 0.0015) | 0.85 | 1 | -0.0028 (-0.0054 to -2e-04) | 0.026 | 0.75 |
| 19:3;0 | 0.0023 | 0.0031 | 0.00067 (7.8e-05 to 0.0013) | 0.03 | 0.24 | 0.0028 | 0.0028 | 6.6e-05 (-0.00055 to 0.00068) | 0.62 | 0.95 | -0.00054 (-0.0015 to 0.00038) | 0.34 | 0.88 |
| 20:0;0 | 0.068 | 0.067 | -0.0013 (-0.013 to 0.01) | 0.98 | 1 | 0.065 | 0.066 | 0.00056 (-0.0064 to 0.0076) | 0.41 | 0.95 | 0.0018 (-0.011 to 0.015) | 0.72 | 0.97 |
| 20:1;0 | 0.083 | 0.079 | -0.0039 (-0.011 to 0.0033) | 0.29 | 0.48 | 0.083 | 0.08 | -0.0034 (-0.012 to 0.0055) | 0.49 | 0.95 | 5e-04 (-0.012 to 0.013) | 0.95 | 1 |
| 20:2;0 | 0.19 | 0.18 | -0.011 (-0.018 to -0.0028) | 0.011 | 0.24 | 0.19 | 0.18 | -0.008 (-0.019 to 0.0031) | 0.029 | 0.45 | 0.0025 (-0.012 to 0.017) | 0.92 | 1 |
| 20:3;0 | 1.5 | 1.4 | -0.1 (-0.18 to -0.018) | 0.016 | 0.24 | 1.5 | 1.4 | -0.089 (-0.14 to -0.04) | 0.00041 | 0.019 | 0.011 (-0.091 to 0.11) | 0.74 | 0.97 |
| 20:4;0 | 10 | 10.5 | 0.5 (0.092 to 0.9) | 0.034 | 0.24 | 10 | 10.6 | 0.61 (0.22 to 0.99) | 0.0039 | 0.091 | 0.11 (-0.4 to 0.61) | 0.59 | 0.94 |
| 20:5;0 | 1.1 | 1 | -0.094 (-0.2 to 0.012) | 0.061 | 0.24 | 1.1 | 1.2 | 0.066 (-0.083 to 0.21) | 0.76 | 1 | 0.16 (-0.042 to 0.36) | 0.076 | 0.75 |

| Fatty acid | Before eTRE | After eTRE | Change eTRE after – before (95% CI) | P | P BH | Before lTRE | After lTRE | Change lTRE After – before (95% CI) | P | P BH | Difference between lTRE vs. eTRE (95% CI) | P | P BH |
|---|---|---|---|---|---|---|---|---|---|---|---|---|---|
| 20:6;0 | 0.0034 | 0.0027 | -0.0018 (-0.0056 to 0.0019) | 0.084 | 0.27 | 0.0033 | 0.003 | -0.0011 (-0.0023 to 0.00012) | 0.083 | 0.78 | 0.003 (-0.0071 to 0.013) | 1 | 1 |
| 21:3;0 | – | – | – | – | – | 3e-04 | 0.00062 | 0.00015 | 1 | 1 | – | – | – |
| 22:0;0 | 0.0013 | 0.00094 | -0.0014 | 1 | 1 | 0.0013 | 0.00068 | -0.00061 (-0.0022 to 0.00094) | 0.25 | 0.95 | – | – | – |
| 22:1;0 | 0.005 | 0.0033 | -0.0026 (-0.006 to 0.00085) | 0.12 | 0.33 | 0.004 | 0.0038 | 3e-04 (-0.0017 to 0.0023) | 0.79 | 1 | 0.0049 (-0.0022 to 0.012) | 0.16 | 0.75 |
| 22:2;0 | 0.0017 | 0.0016 | 4e-04 (-0.00031 to 0.0011) | 0.13 | 0.33 | 0.0016 | 0.0013 | -0.00052 (-0.0011 to 1e-04) | 0.19 | 0.95 | -0.00074 (-0.0018 to 0.00033) | 0.12 | 0.75 |
| 22:3;0 | 0.002 | 0.0014 | -0.00055 (-0.0015 to 0.00041) | 0.23 | 0.47 | 0.0026 | 0.0014 | -0.00084 (-0.003 to 0.0013) | 0.57 | 0.95 | 5.1e-05 (-0.0011 to 0.0012) | 1 | 1 |
| 22:4;0 | 1.2 | 1.2 | -0.04 (-0.11 to 0.034) | 0.19 | 0.45 | 1.2 | 1.2 | 0.025 (-0.039 to 0.089) | 0.48 | 0.95 | 0.066 (-0.031 to 0.16) | 0.14 | 0.75 |
| 22:5;0 | 1.4 | 1.4 | -0.022 (-0.12 to 0.072) | 0.93 | 0.97 | 1.4 | 1.5 | 0.048 (-0.016 to 0.11) | 0.15 | 0.95 | 0.07 (-0.051 to 0.19) | 0.3 | 0.88 |
| 22:6;0 | 2.2 | 2.3 | 0.11 (-0.0011 to 0.23) | 0.058 | 0.24 | 2.2 | 2.3 | 0.081 (-0.026 to 0.19) | 0.2 | 0.95 | -0.033 (-0.17 to 0.11) | 0.76 | 0.97 |
| 24:5;0 | – | – | – | – | – | 0.0014 | 0.002 | 0.0019 | 1 | 1 | – | – | – |
| 24:6;0 | 0.0044 | 0.0047 | -0.0019 (-0.012 to 0.0078) | 0.75 | 0.89 | 0.0033 | 0.0026 | 3.1e-05 (-0.0017 to 0.0018) | 1 | 1 | 0.0031 (-0.029 to 0.035) | 0.5 | 0.9 |
| O-16:0;0 | 0.17 | 0.17 | -0.0018 (-0.017 to 0.013) | 0.93 | 0.97 | 0.18 | 0.17 | -0.0013 (-0.013 to 0.01) | 0.88 | 1 | 0.00051 (-0.02 to 0.021) | 0.99 | 1 |
| O-16:1;0 | 1.3 | 1.2 | -0.074 (-0.15 to 0.0039) | 0.048 | 0.24 | 1.2 | 1.3 | 0.026 (-0.057 to 0.11) | 0.66 | 0.95 | 0.1 (-0.02 to 0.22) | 0.1 | 0.75 |
| O-16:2;0 | 0.08 | 0.077 | -0.0025 (-0.013 to 0.0082) | 0.38 | 0.58 | 0.08 | 0.079 | -0.0016 (-0.0069 to 0.0037) | 0.47 | 0.95 | 0.00092 (-0.012 to 0.014) | 0.54 | 0.93 |
| O-17:0;0 | 0.01 | 0.0099 | -0.00044 (-0.0016 to 0.00072) | 0.37 | 0.58 | 0.01 | 0.01 | 0.00045 (-0.00073 to 0.0016) | 0.49 | 0.95 | 0.00089 (-0.00089 to 0.0027) | 0.36 | 0.88 |
| O-17:1;0 | 0.025 | 0.022 | -0.0025 (-0.0056 to 6e-04) | 0.11 | 0.32 | 0.024 | 0.022 | -0.00095 (-0.0046 to 0.0027) | 0.92 | 1 | 0.0014 (-0.0041 to 0.0069) | 0.36 | 0.88 |
| O-18:0;0 | 0.23 | 0.21 | -0.014 (-0.034 to 0.0059) | 0.27 | 0.48 | 0.22 | 0.22 | 0.0015 (-0.013 to 0.016) | 0.58 | 0.95 | 0.015 (-0.013 to 0.043) | 0.46 | 0.9 |
| O-18:1;0 | 1.3 | 1.3 | -0.084 (-0.19 to 0.024) | 0.12 | 0.33 | 1.3 | 1.3 | 0.02 (-0.076 to 0.12) | 0.65 | 0.95 | 0.1 (-0.046 to 0.25) | 0.15 | 0.75 |
| O-18:2;0 | 0.64 | 0.59 | -0.049 (-0.099 to 0.00091) | 0.041 | 0.24 | 0.61 | 0.62 | 0.0089 (-0.034 to 0.052) | 0.76 | 1 | 0.058 (-0.011 to 0.13) | 0.083 | 0.75 |

**Table S11.** Fatty acids showing alterations in plasma within or between eTRE and lTRE interventions.

| Fatty acid | Before eTRE | After eTRE | Change eTRE after – before (95% CI) | P | P BH | Before lTRE | After lTRE | Change lTRE After – before (95% CI) | P | P BH | Difference between lTRE vs. eTRE (95% CI) | P | P BH |
|---|---|---|---|---|---|---|---|---|---|---|---|---|---|
| 10:0;0 | 0.003 | 0.0024 | -0.0011 (-0.0026 to 0.00048) | 0.160000 | 0.33000 | 0.0039 | 0.0043 | 0.00077 (-0.0029 to 0.0045) | 1.0000 | 1.000 | 0.0031 (-0.0053 to 0.012) | 0.6200 | 0.86 |
| 12:0;0 | 0.082 | 0.064 | -0.02 (-0.054 to 0.014) | 0.140000 | 0.33000 | 0.086 | 0.081 | -0.0044 (-0.027 to 0.018) | 0.8200 | 1.000 | 0.016 (-0.022 to 0.055) | 0.4900 | 0.79 |
| 13:0;0 | 0.0025 | 0.0018 | -0.00024 (-0.00092 to 0.00043) | 0.280000 | 0.47000 | 0.0022 | 0.0017 | -0.00039 (-0.0012 to 0.00043) | 0.4200 | 1.000 | -0.00089 (-0.0021 to 0.00028) | 0.1900 | 0.59 |
| 14:0;0 | 1.2 | 0.99 | -0.17 (-0.32 to -0.023) | 0.022000 | 0.11000 | 1.2 | 1.1 | -0.047 (-0.15 to 0.058) | 0.5900 | 1.000 | 0.12 (-0.053 to 0.3) | 0.2300 | 0.63 |
| 15:0;0 | 0.45 | 0.44 | -0.011 (-0.037 to 0.015) | 0.760000 | 0.89000 | 0.43 | 0.45 | 0.017 (-0.0071 to 0.04) | 0.2000 | 1.000 | 0.028 (-0.017 to 0.073) | 0.2900 | 0.67 |
| 16:0;0 | 19.5 | 20 | 0.52 (0.063 to 0.98) | 0.003700 | 0.03000 | 19.7 | 19.6 | -0.05 (-0.52 to 0.42) | 0.8500 | 1.000 | -0.53 (-1.3 to 0.18) | 0.0066 | 0.18 |
| 17:0;0 | 0.51 | 0.5 | -0.01 (-0.026 to 0.0061) | 0.250000 | 0.45000 | 0.49 | 0.51 | 0.02 (-0.00037 to 0.04) | 0.0610 | 0.680 | 0.031 (0.0029 to 0.059) | 0.0230 | 0.19 |
| 18:0;0 | 5 | 4.7 | -0.36 (-0.49 to -0.22) | 0.000006 | 0.00029 | 4.9 | 4.9 | -0.042 (-0.23 to 0.15) | 0.5400 | 1.000 | 0.31 (0.079 to 0.55) | 0.0150 | 0.19 |
| 19:0;0 | 0.011 | 0.0095 | -0.0011 (-0.003 to 0.00069) | 0.220000 | 0.42000 | 0.011 | 0.01 | -0.00053 (-0.0028 to 0.0018) | 0.9400 | 1.000 | 0.00027 (-0.003 to 0.0035) | 0.5200 | 0.79 |
| 20:0;0 | 0.02 | 0.017 | -0.0023 (-0.005 to 0.00036) | 0.110000 | 0.29000 | 0.018 | 0.021 | 0.0029 (-8e-04 to 0.0067) | 0.0980 | 0.800 | 0.0053 (0.00059 to 0.01) | 0.0270 | 0.19 |
| 12:1;0 | 0.0029 | 0.0026 | -0.00069 (-0.0016 to 0.00023) | 0.190000 | 0.38000 | 0.0037 | 0.0031 | -0.00033 (-0.0019 to 0.0013) | 0.4500 | 1.000 | 0.00063 (-0.0037 to 0.0049) | 0.8400 | 1.00 |
| 13:1;0 | 8e-04 | 0.00044 | -0.00044 (-0.0052 to 0.0043) | 0.500000 | 0.69000 | 0.00092 | 0.00066 | -9.3e-06 (-0.0083 to 0.0083) | 1.0000 | 1.000 | | | |
| 14:1;0 | 0.076 | 0.058 | -0.018 (-0.033 to -0.0024) | 0.038000 | 0.15000 | 0.078 | 0.074 | -0.0044 (-0.019 to 0.01) | 0.3700 | 1.000 | 0.013 (-0.012 to 0.039) | 0.5200 | 0.79 |
| 15:1;0 | 0.016 | 0.014 | -0.0023 (-0.0075 to 0.0029) | 1.000000 | 1.00000 | 0.016 | 0.013 | -0.0027 (-0.0059 to 0.00053) | 0.1500 | 1.000 | -0.00057 (-0.0063 to 0.0052) | 0.3800 | 0.73 |
| 16:1;0 | 3.1 | 3.1 | 0.013 (-0.22 to 0.24) | 0.780000 | 0.89000 | 3.1 | 3.1 | 0.063 (-0.12 to 0.25) | 0.6200 | 1.000 | 0.057 (-0.23 to 0.35) | 0.9700 | 1.00 |
| 17:1;0 | 0.29 | 0.28 | -0.014 (-0.036 to 0.0087) | 0.260000 | 0.45000 | 0.29 | 0.28 | -0.0011 (-0.016 to 0.014) | 0.8700 | 1.000 | 0.013 (-0.018 to 0.043) | 0.3500 | 0.73 |
| 18:1;0 | 20.6 | 21.1 | 0.52 (-0.31 to 1.4) | 0.088000 | 0.25000 | 20.8 | 20.8 | 0.04 (-0.68 to 0.76) | 0.8800 | 1.000 | -0.5 (-1.6 to 0.63) | 0.2400 | 0.63 |
| 19:1;0 | 0.029 | 0.029 | 0.00015 (-0.0031 to 0.0034) | 0.860000 | 0.95000 | 0.03 | 0.029 | -0.0013 (-0.0061 to 0.0035) | 0.5600 | 1.000 | -0.0014 (-0.0066 to 0.0038) | 0.2400 | 0.63 |
| 20:1;0 | 0.083 | 0.074 | -0.0095 (-0.023 to 0.0041) | 0.260000 | 0.45000 | 0.073 | 0.077 | 0.004 (-0.0051 to 0.013) | 0.2200 | 1.000 | 0.013 (-0.0036 to 0.03) | 0.1100 | 0.51 |
| 22:1;0 | 0.003 | 0.0019 | -0.0021 (-0.011 to 0.0072) | 0.500000 | 0.69000 | 0.002 | 0.0016 | -0.00015 (-0.0014 to 0.0011) | 0.8100 | 1.000 | | | |
| 16:2;0 | 0.039 | 0.041 | 0.0019 (-0.0064 to 0.01) | 0.610000 | 0.75000 | 0.037 | 0.038 | 0.00043 (-0.0041 to 0.005) | 0.8100 | 1.000 | -0.0019 (-0.0093 to 0.0055) | 0.5700 | 0.84 |
| 17:2;0 | 0.0058 | 0.0058 | -5.1e-05 (-0.0014 to 0.0013) | 0.610000 | 0.75000 | 0.0064 | 0.0059 | -4e-04 (-0.0015 to 7e-04) | 0.6300 | 1.000 | -0.00037 (-0.0022 to 0.0015) | 0.8800 | 1.00 |
| 18:2;0 | 33.3 | 32.8 | -0.51 (-1.6 to 0.54) | 0.080000 | 0.24000 | 33.4 | 32.5 | -0.88 (-1.9 to 0.12) | 0.0690 | 0.680 | -0.41 (-2.1 to 1.2) | 0.7000 | 0.91 |
| 19:2;0 | 0.016 | 0.02 | 0.0037 (0.0011 to 0.0064) | 0.002300 | 0.02800 | 0.018 | 0.017 | -0.00055 (-0.0029 to 0.0017) | 0.6200 | 1.000 | -0.0042 (-0.008 to -0.00036) | 0.0310 | 0.19 |
| 20:2;0 | 0.25 | 0.22 | -0.025 (-0.038 to -0.013) | 0.000150 | 0.00240 | 0.24 | 0.23 | -0.016 (-0.031 to -0.00068) | 0.0180 | 0.290 | 0.0096 (-0.0087 to 0.028) | 0.3700 | 0.73 |

| Fatty acid | Before eTRE | After eTRE | Change eTRE after – before (95% CI) | P | P BH | Before lTRE | After lTRE | Change lTRE After – before (95% CI) | P | P BH | Difference between lTRE vs. eTRE (95% CI) | P | P BH |
|---|---|---|---|---|---|---|---|---|---|---|---|---|---|
| 22:2;0 | 0.00097 | 0.001 | 1.3e-05 (-0.00023 to 0.00026) | 1.000000 | 1.00000 | 0.00097 | 0.0015 | 0.00052 (-0.00063 to 0.0017) | 0.3100 | 1.000 | -1e-04 (-0.0038 to 0.0036) | 1.0000 | 1.00 |
| 18:3;0 | 1.8 | 1.5 | -0.32 (-0.58 to -0.067) | 0.003700 | 0.03000 | 1.7 | 1.7 | -0.0094 (-0.23 to 0.21) | 0.2600 | 1.000 | 0.31 (-0.14 to 0.76) | 0.1300 | 0.51 |
| 19:3;0 | 0.0065 | 0.0066 | -0.00035 (-0.0019 to 0.0012) | 0.920000 | 1.00000 | 0.0058 | 0.0062 | 7.2e-05 (-0.0012 to 0.0013) | 0.8300 | 1.000 | 0.0011 (-0.0011 to 0.0033) | 0.4200 | 0.78 |
| 20:3;0 | 1.6 | 1.5 | -0.14 (-0.21 to -0.075) | 0.000079 | 0.00190 | 1.6 | 1.5 | -0.094 (-0.16 to -0.028) | 0.0036 | 0.088 | 0.044 (-0.055 to 0.14) | 0.4500 | 0.79 |
| 22:3;0 | 0.0011 | 0.0012 | -0.00015 (-0.00064 to 0.00035) | 0.560000 | 0.72000 | 0.0011 | 0.0012 | 2e-04 (-0.00063 to 0.001) | 0.6400 | 1.000 | 0.00036 (-0.00034 to 0.0011) | 0.3100 | 0.69 |
| 19:4;0 | 6e-04 | 0.00054 | 0.00027 (0.00012 to 0.00042) | 0.500000 | 0.69000 | | | | | | | | |
| 20:4;0 | 7.4 | 8 | 0.57 (0.14 to 0.99) | 0.022000 | 0.11000 | 7.3 | 8.1 | 0.73 (0.2 to 1.3) | 0.0029 | 0.088 | 0.19 (-0.31 to 0.7) | 0.5200 | 0.79 |
| 22:4;0 | 0.16 | 0.16 | 0.003 (-0.0057 to 0.012) | 0.490000 | 0.69000 | 0.16 | 0.16 | 0.0025 (-0.0094 to 0.014) | 0.6900 | 1.000 | 0.00066 (-0.014 to 0.016) | 0.8400 | 1.00 |
| 20:5;0 | 1.2 | 1.1 | -0.11 (-0.26 to 0.034) | 0.080000 | 0.24000 | 1.1 | 1.3 | 0.13 (-0.056 to 0.31) | 0.5300 | 1.000 | 0.23 (-0.027 to 0.49) | 0.0730 | 0.40 |
| 21:5;0 | 0.00089 | 0.00054 | -0.00071 | 1.000000 | 1.00000 | 0.00058 | 0.00043 | -0.00012 | 1.0000 | 1.000 | | | |
| 22:5;0 | 0.52 | 0.52 | 0.0067 (-0.022 to 0.035) | 0.500000 | 0.69000 | 0.5 | 0.51 | 0.014 (-0.018 to 0.046) | 0.5200 | 1.000 | 0.0068 (-0.04 to 0.054) | 0.8900 | 1.00 |
| 19:5;0 | | | | | | 0.00039 | 0.00084 | 3.3e-05 | 1.0000 | 1.000 | | | |
| 24:5;0 | | | | | | 0.0016 | 0.0012 | -0.00023 (-0.0036 to 0.0031) | 1.0000 | 1.000 | | | |
| 20:6;0 | 0.025 | 0.026 | 0.001 (-0.006 to 0.0081) | 0.630000 | 0.76000 | 0.024 | 0.026 | 0.0027 (-0.0017 to 0.0072) | 0.2100 | 1.000 | 0.0026 (-0.0052 to 0.01) | 0.9200 | 1.00 |
| 22:6;0 | 1.6 | 1.7 | 0.17 (0.046 to 0.3) | 0.007600 | 0.04600 | 1.5 | 1.6 | 0.11 (-0.044 to 0.26) | 0.2300 | 1.000 | -0.067 (-0.29 to 0.16) | 0.6000 | 0.85 |
| 24:6;0 | 0.0061 | 0.0035 | -0.0013 (-0.0031 to 0.00046) | 0.160000 | 0.33000 | 0.0039 | 0.004 | -0.00098 (-0.0057 to 0.0037) | 0.9400 | 1.000 | -0.0043 (-0.093 to 0.084) | 1.0000 | 1.00 |
| O-16:0;0 | 0.24 | 0.23 | -0.014 (-0.034 to 0.0059) | 0.120000 | 0.31000 | 0.24 | 0.25 | 0.0071 (-0.012 to 0.027) | 0.6500 | 1.000 | 0.023 (-0.0057 to 0.053) | 0.1300 | 0.51 |
| O-16:1;0 | 0.33 | 0.31 | -0.019 (-0.056 to 0.017) | 0.150000 | 0.33000 | 0.32 | 0.33 | 0.0053 (-0.017 to 0.028) | 0.8100 | 1.000 | 0.026 (-0.021 to 0.073) | 0.1700 | 0.58 |
| O-16:2;0 | 0.027 | 0.021 | -0.006 (-0.011 to -0.0015) | 0.006200 | 0.04200 | 0.025 | 0.027 | 0.0025 (-0.0022 to 0.0072) | 0.7200 | 1.000 | 0.0089 (0.0024 to 0.015) | 0.0081 | 0.18 |
| O-17:0;0 | 0.014 | 0.012 | -0.0016 (-0.003 to -3e-04) | 0.026000 | 0.11000 | 0.014 | 0.014 | 0.00044 (-0.0011 to 0.0019) | 0.5300 | 1.000 | 0.0022 (0.00046 to 0.0039) | 0.0190 | 0.19 |
| O-17:1;0 | 0.00094 | 0.00099 | 5.6e-05 (-0.00015 to 0.00026) | 0.970000 | 1.00000 | 9e-04 | 0.00092 | 1.9e-05 (-0.00014 to 0.00018) | 0.9500 | 1.000 | -2.8e-05 (-0.00022 to 0.00016) | 0.9000 | 1.00 |
| O-17:2;0 | 0.0013 | 0.0013 | -2.1e-06 (-0.00023 to 0.00023) | 0.310000 | 0.49000 | 0.0012 | 0.0013 | 4.8e-05 (-0.00017 to 0.00026) | 0.8700 | 1.000 | 1.9e-05 (-0.00026 to 3e-04) | 0.9500 | 1.00 |
| O-18:0;0 | 0.098 | 0.098 | -2.1e-05 (-0.0088 to 0.0088) | 0.540000 | 0.72000 | 0.097 | 0.1 | 0.0041 (-0.0032 to 0.011) | 0.4400 | 1.000 | 0.0044 (-0.0079 to 0.017) | 0.6600 | 0.87 |
| O-18:1;0 | 0.31 | 0.29 | -0.021 (-0.047 to 0.0058) | 0.077000 | 0.24000 | 0.3 | 0.3 | 0.0043 (-0.02 to 0.028) | 0.9000 | 1.000 | 0.028 (-0.0082 to 0.063) | 0.1400 | 0.51 |
| O-18:2;0 | 0.16 | 0.14 | -0.018 (-0.036 to 0.0012) | 0.043000 | 0.16000 | 0.15 | 0.15 | -0.0016 (-0.018 to 0.015) | 0.6500 | 1.000 | 0.017 (-0.0074 to 0.041) | 0.2600 | 0.64 |

**Table S12.** Changes of fatty acids belonging to the polyunsaturated fatty acid pathway per lipid class and indices in DBS and plasma within eTRE and lTRE.

| intervention | FA features | $\rho$ (Spearman) | significant in both | of these. same direction | significant in DBS | significant in plasma |
| --- | --- | --- | --- | --- | --- | --- |
| eTRE | 133 | 0.637830766 | 14 | 14 | 17 | 37 |
| lTRE | 134 | 0.295164028 | 1 | 1 | 2 | 4 |

The table includes log2 fold change (after/before), P value and BH-adjusted P value data presented in Figure 4.

**Table S13.** Indices of enzyme activity and their calculation.

| Index | Description | Calculation |
| --- | --- | --- |
| D5D/FADS1 | Delta-5 Desaturase | Sum 20:4 FA* / Sum 20:3 FA* |
| D6D/FADS2 | Delta-6 Desaturase | Sum 18:3 FA* / 18:2 FA* |
| SCD1/D9D (C16) | Delta-9 Desaturase / Stearoyl-CoA Desaturase 1 - C16 | Sum 16:1 FA* / 16:0 FA* |
| SCD1/D9D (C18) | Delta-9 Desaturase / Stearoyl-CoA Desaturase 1 - C18 | Sum 18:1 FA* / 18:0 FA* |
| SCD1/D9D (C18+16) | Delta-9 Desaturase / Stearoyl-CoA Desaturase 1 - C18+16 | Sum (16:1 + 18:1) FA* / (16:0 + 18:0) FA* |
| ELOVL5 | Elongation of Very Long Chain Fatty Acids Protein 5 | Sum 20:3 FA* / 18:3 FA* |
| ELOVL6 | Elongation of Very Long Chain Fatty Acids Protein 6 | Sum 18:0 FA* / 16:0 FA * |
| TAG/DAG | The ratio of the sum amounts of TAG sepcies devided by DAG species | Sum TAG secies / DAG species |

* for all lipids in which fatty acids (FA) were measured

**Table S14.** Changes of enzyme activity indices in DBS and plasma within or between eTRE and lTRE interventions.

### DBS

| Indices | Before eTRE | After eTRE | Change eTRE after – before (95% CI) | P[a)] | P BH[b)] | Before lTRE | After lTRE | Change lTRE After – before (95% CI) | P[a)] | P BH[b)] | Difference between lTRE vs. eTRE (95% CI) | P[a)] | P BH[b)] |
|---|---|---|---|---|---|---|---|---|---|---|---|---|---|
| D5D | 6.8 | 7.7 | 0.92 (0.31 to 1.5) | 0.003 | 0.020 | 6.5 | 7.4 | 0.88 (0.45 to 1.3) | < 0.001 | 0.001 | -0.041 (-0.85 to 0.77) | 0.735 | 0.840 |
| D6D | 0.049 | 0.041 | -0.008 (-0.014 to -0.0019) | 0.012 | 0.047 | 0.047 | 0.048 | 0.00069 (-0.0053 to 0.0066) | 0.492 | 0.885 | 0.0087 (-0.0022 to 0.02) | 0.107 | 0.427 |
| ELOVL5 | 1.3 | 1.5 | 0.18 (-0.033 to 0.4) | 0.102 | 0.205 | 1.3 | 1.3 | -0.015 (-0.13 to 0.098) | 0.794 | 0.885 | -0.2 (-0.45 to 0.054) | 0.195 | 0.521 |
| ELOVL6 | 0.43 | 0.41 | -0.019 (-0.039 to 0.0015) | 0.087 | 0.205 | 0.41 | 0.43 | 0.012 (-0.0078 to 0.032) | 0.433 | 0.885 | 0.031 (0.0033 to 0.058) | 0.027 | 0.219 |
| SCD1 C16 | 0.11 | 0.1 | -0.0051 (-0.015 to 0.0047) | 0.290 | 0.462 | 0.11 | 0.11 | -0.00045 (-0.0088 to 0.0079) | 0.765 | 0.885 | 0.0046 (-0.0082 to 0.018) | 0.367 | 0.735 |
| SCD1 C18 | 2.3 | 2.3 | 0.039 (-0.14 to 0.22) | 0.347 | 0.462 | 2.3 | 2.3 | 0.0019 (-0.14 to 0.15) | 0.885 | 0.885 | -0.037 (-0.22 to 0.15) | 0.650 | 0.840 |
| SCD1 C18+C16 | 0.75 | 0.74 | -0.011 (-0.053 to 0.03) | 0.885 | 0.885 | 0.74 | 0.74 | 0.0044 (-0.024 to 0.033) | 0.809 | 0.885 | 0.016 (-0.035 to 0.066) | 0.608 | 0.840 |
| TAG/DAG | 33.6 | 32.9 | -0.74 (-3 to 1.5) | 0.456 | 0.521 | 36.9 | 35.6 | -1.3 (-3 to 0.37) | 0.308 | 0.885 | -0.6 (-3.6 to 2.4) | 0.854 | 0.854 |

### Plasma

| Indices | Before eTRE | After eTRE | Change eTRE after – before (95% CI) | P[a)] | P BH[b)] | Before lTRE | After lTRE | Change lTRE After – before (95% CI) | P[a)] | P BH[b)] | Difference between lTRE vs. eTRE (95% CI) | P[a)] | P BH[b)] |
|---|---|---|---|---|---|---|---|---|---|---|---|---|---|
| D5D | 4.7 | 5.6 | 0.85 (0.4 to 1.3) | < 0.001 | 0.001 | 4.7 | 5.5 | 0.82 (0.42 to 1.2) | < 0.001 | < 0.001 | -0.0062 (-0.61 to 0.6) | 0.920 | 0.920 |
| D6D | 0.056 | 0.047 | -0.009 (-0.017 to -0.00079) | 0.015 | 0.024 | 0.052 | 0.054 | 0.0014 (-0.0054 to 0.0081) | 0.620 | 0.650 | 0.01 (-0.0039 to 0.024) | 0.140 | 0.280 |
| ELOVL5 | 0.96 | 1 | 0.075 (-0.022 to 0.17) | 0.088 | 0.117 | 0.97 | 0.96 | -0.015 (-0.098 to 0.068) | 0.530 | 0.650 | -0.087 (-0.22 to 0.047) | 0.210 | 0.336 |
| ELOVL6 | 0.26 | 0.23 | -0.025 (-0.034 to -0.016) | < 0.001 | < 0.001 | 0.25 | 0.25 | -0.0012 (-0.014 to 0.011) | 0.620 | 0.650 | 0.023 (0.0072 to 0.039) | 0.005 | 0.020 |
| SCD1 C16 | 0.16 | 0.15 | -0.0036 (-0.014 to 0.0064) | 0.520 | 0.520 | 0.16 | 0.16 | 0.0029 (-0.0043 to 0.01) | 0.460 | 0.650 | 0.0065 (-0.0047 to 0.018) | 0.300 | 0.400 |
| SCD1 C18 | 4.2 | 4.6 | 0.42 (0.15 to 0.69) | 0.002 | 0.004 | 4.3 | 4.3 | 0.0012 (-0.32 to 0.32) | 0.650 | 0.650 | -0.42 (-0.81 to -0.034) | 0.026 | 0.069 |
| SCD1 C18+C16 | 0.97 | 0.98 | 0.013 (-0.026 to 0.053) | 0.340 | 0.389 | 0.97 | 0.98 | 0.0064 (-0.029 to 0.041) | 0.520 | 0.650 | -0.0086 (-0.055 to 0.038) | 0.690 | 0.789 |
| TAG/DAG | 61.3 | 57.3 | -4 (-7.4 to -0.68) | 0.006 | 0.012 | 57.4 | 63.3 | 5.9 (0.6 to 11) | 0.029 | 0.116 | 10 (4.4 to 16) | < 0.001 | < 0.001 |

Data are shown as mean or mean (95% CI). Change values (after – before) and differences between lTRE and eTRE represent the mean of the paired differences with 95% confidence interval (t-distribution). P-values were obtained from paired Wilcoxon signed-rank tests and adjusted for multiple testing using the Benjamini–Hochberg procedure within the eight pre-specified indices (P BH).3

[a)] P-values without correction for multiple testing.

[b)] P-values with correction for multiple testing.

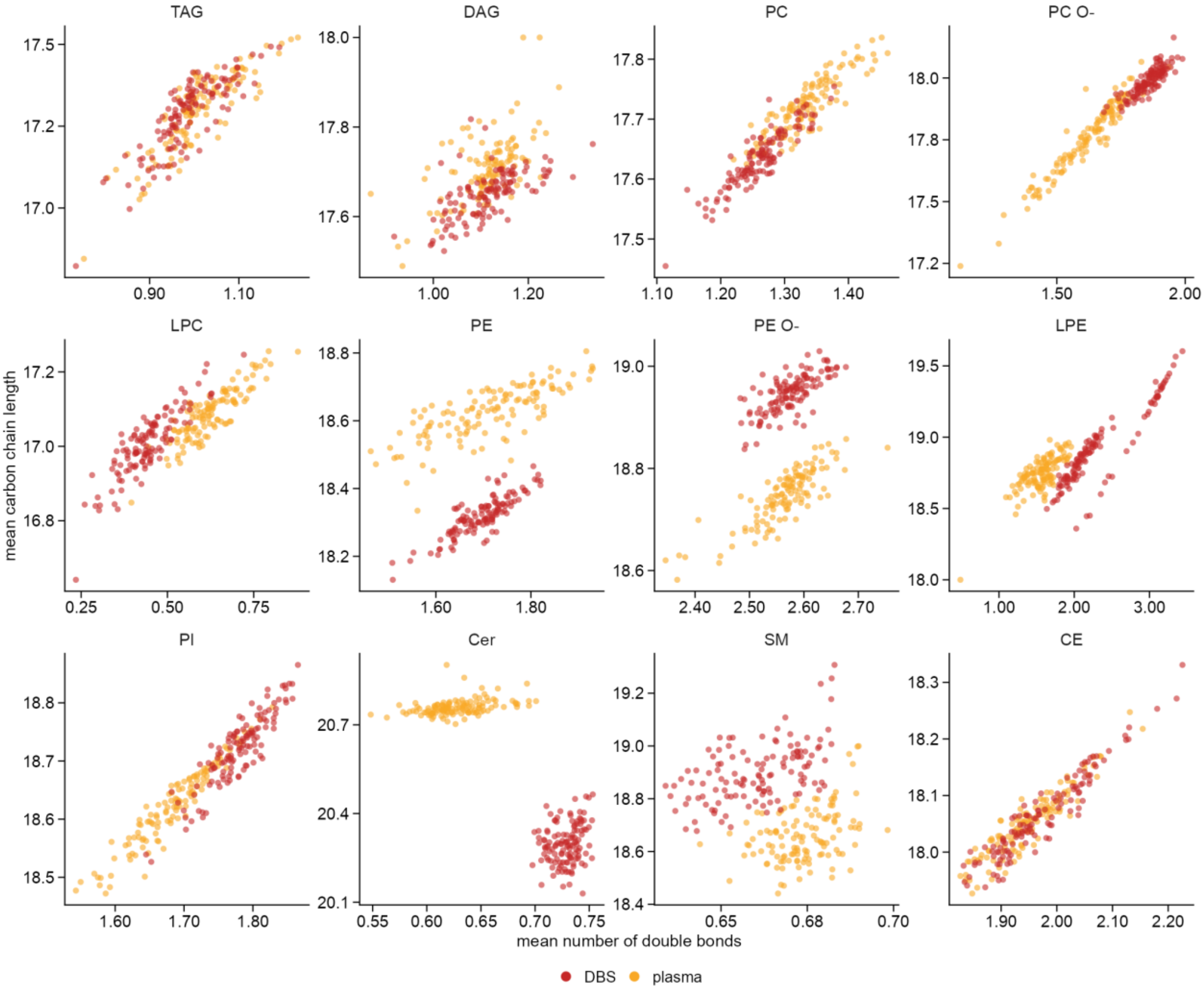


**Figure S1. Structural composition of lipid classes by comparing their average fatty acid characteristics between DBS and plasma.** Weighted average double bonds (x-axis) and chain length (y-axis) for each lipid class was calculated. Red: DBS; yellow: plasma. When DBS and plasma points fall close together within a panel, it indicates that the average structural composition of that lipid class is similar between sample types. Greater distances between DBS and plasma points indicate compositional differences. The sample type with higher x-values contains more unsaturated fatty acids on average, while higher y-values indicate longer fatty acid chains on average

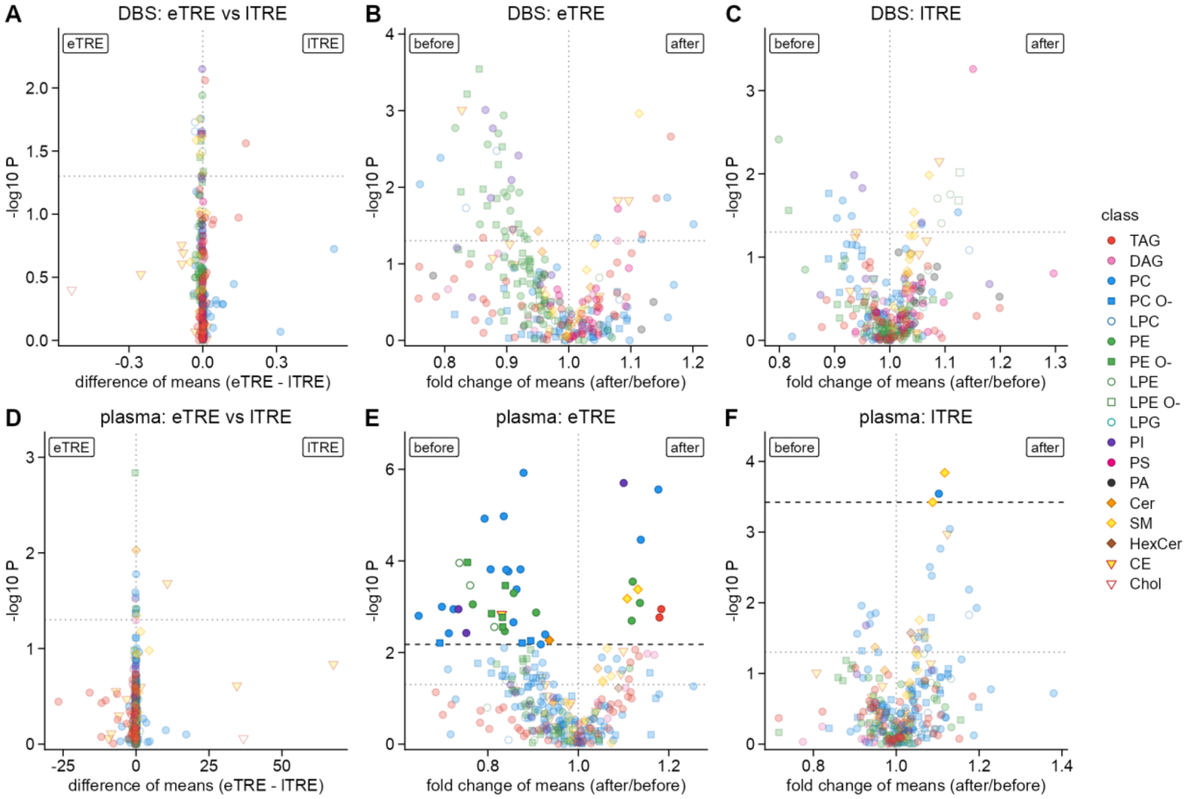


**Figure S2. TRE-induced changes in lipid species in DBS (A-C; 280 species) and plasma (D-F; 300 species), mol%.** (A, D) between eTRE and lTRE (difference of the within-intervention changes), (B, E) within eTRE, (C, F) within lTRE. x-axis: fold change (after/before), or difference of means for (A, D); y-axis: −log10 P-values. Lipid levels in both DBS and plasma were expressed it as a molar percentage (mol%); therefore, results of statistical analyses slightly differ from previously published data (25) expressed in absolute values (pmol). Opaque points: BH-adjusted $P < 0.05$; dashed line: highest P that is significant after BH correction; dotted lines: $P = 0.05$ and no change. Colours and symbols: lipid classes. DBS: $N = 31$; plasma: $N = 30$ for eTRE and $N = 31$ for lTRE.

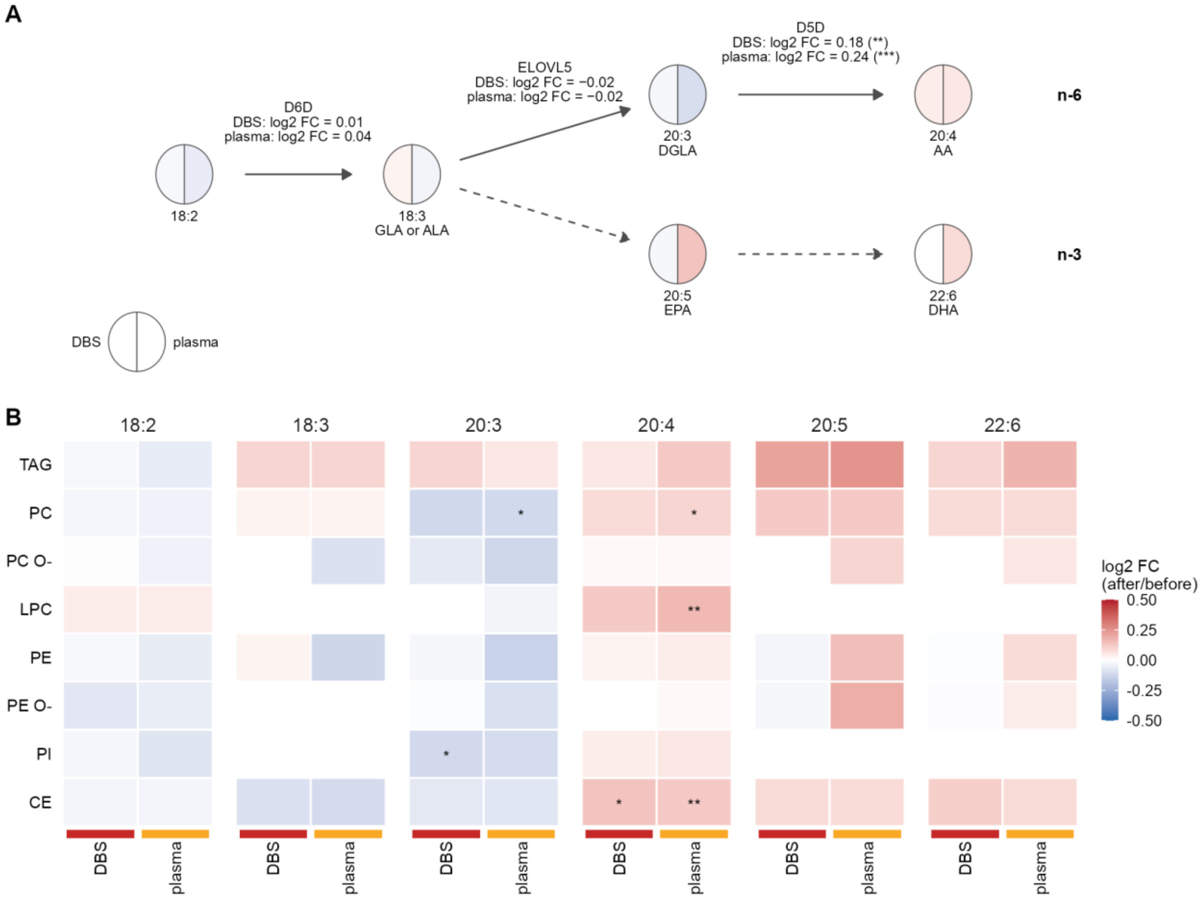


**Figure S3. Shift along the polyunsaturated fatty acid pathway within lTRE in DBS and plasma.** Layout as in Figure 4. DBS: N = 31; plasma: N = 31.
